# How large is the error when surgical case duration is estimated from the history of the same type of procedure?

**DOI:** 10.64898/2026.12.02.26369511

**Authors:** Adans Pablo Carvalho, Deborah Ribeiro Carvalho, Jair José Ferronato, Edson Emílio Scalabrin

## Abstract

**Background:** Inaccurate estimates of surgical case duration impair operating room scheduling. We measured the error of a simple rule based on the history of the same procedure type in a later period.

**Methods:** Retrospective study at a Brazilian university hospital. Reference durations were computed from 7,854 cases performed from July 2020 to December 2021 and applied, unchanged, to 4,767 cases performed in 2022. The main rule used the median of previous durations of the same procedure type and, when no history existed, the median of all cases (overall median). The comparator was the overall median for every case. The outcome was the mean absolute error (MAE), in minutes per case, with confidence intervals from paired patient-level resampling.

**Results:** The MAE was 64.0 min with the main rule and 77.7 min with the overall median, a difference of *−*13.7 min per case (95% CI *−*15.2 to *−*12.3), a relative reduction of 17.6%. Of the test cases, 94.4% had history of the same procedure type. The reduction came mostly from less underestimation and was largest in elective cases (*−*21.0 min). The historical mean by procedure type had a similar MAE, with less underestimation and more overestimation.

**Conclusions:** In this hospital, the median of the history of the same procedure type estimated the recorded duration of the 2022 cases with lower error than the overall median. The rule uses only routine records and can serve as a baseline for evaluating predictive models. The booked operating room time was not available.

## Introduction

Operating room time is among the most expensive hospital resources [1,2]. To build the schedule, each case is booked a block of room time that depends on an estimate of its duration. When the duration is underestimated, the booking is too short and may cause delays for subsequent cases, overtime and cancellations. When it is overestimated, the room may stand idle. Estimation is difficult because duration varies across patients and surgeons [3] and, even within a procedure type, follows a right-skewed distribution [4]. Moreover, persistent underestimation results from slight underestimation of many cases rather than from a few extreme ones; therefore, correcting only the cases with a high probability of running over reduces over-utilized operating room time very little [5].

The operating room management literature separates duration prediction from the allocation and sequencing decisions that use it [6–11]. For prediction, a common reference is the history of the same procedure type, alone or combined with the surgeon [12, 13]. Statistical models incorporate the surgeon’s estimate, patient characteristics and team effects [3, 14], and machine learning models have been compared with current practice [15]. A scoping review found a statistically significant improvement in seven of the 13 studies that compared such models with the institutional standard, but reported frequent methodological limitations and few implementations [16]. A more recent systematic review reported an average improvement of 25.7% of machine learning models over traditional estimates, often with limited validation [17].

Estimating a case from earlier cases of the same procedure is an established approach, and its limits are known. Zhou et al. found that 36.5% of the cases at a tertiary surgical suite and 28.6% at an ambulatory surgery center had no case of the same procedure type and surgeon in the previous year, and concluded that relying solely on historical times is unlikely to make future cases finish on time [18]. In the United States, about one third of ambulatory cases were of a procedure or combination of procedures that may have been performed as infrequently as once per year per facility [19]. When the surgeon had not recently scheduled the procedure, the mean duration of other surgeons’ cases of the same procedure was as accurate as more sophisticated analyses [12]. Later studies combined scheduled and historical durations in Bayesian predictions [13, 20], and most cases are still described as having few or no historical data for the scheduled procedures [21].

These models depend on the data that the hospital system records. Because data quality and completeness vary across databases, they need to be assessed in each one [22, 23]. In Brazilian national hospital databases, assessments reported incomplete recording of procedure and diagnosis fields [24]. Before more complex models are adopted, it is worth knowing how much error remains when only the hospital’s routine records are used.

The simplest reference obtainable from these records is the history of the same procedure type. Its error should be measured in a period after the one used to compute it, because case mix and recording practices may change over time. In addition, not every case has history of the same type, and rare procedures are frequent in surgical databases [25]. For these cases, Bayesian methods that combine the scheduled duration with historical data [13] and hierarchical models with surgeon and surgical group effects [26] have been proposed; grouping procedures into broad categories reduces parameter uncertainty but increases process variability [27]. These methods rely on the surgeon’s estimate or on a fitted statistical model. When only routine records are available, the simplest alternatives are the median of the specialty, of a group of similar specialties and of all cases, but we did not find, in the literature we reviewed, a comparison of these alternatives. Van Oostrum et al. clustered similar cases to build the master surgical schedule [28], not to estimate the duration of cases without history. Finally, a simple and reproducible reference provides a baseline against which more complex models can be judged, given that their advantage over current practice has varied across studies [16].

This study does not propose a new prediction method. It adds to this literature in four ways. First, it measures how much of the error is removed by knowing the procedure type, relative to a reference that uses no information about the case, with both references fixed before a later test year. Second, it separates underestimation from overestimation and reports the error for elective, urgent and emergency cases. Third, it shows how the error changes with the number of historical cases of the procedure type. Fourth, it compares the simple references available when the procedure type has no history. The setting is a Brazilian university hospital with incomplete records, whereas some of the studies above used data from the United States [19, 20].

The objective was to compare the mean absolute error of two ways of estimating surgical case duration, applied to cases from a period after the one used to compute them. The first uses the median of previous durations of the same procedure type and, when no such history exists, the median of all previous cases (overall median). The second uses the overall median for every case. Secondarily, we assessed whether grouping similar specialties reduces the error in two situations: when the procedure type has no history and when only the specialty is known at booking. We also assessed whether using the historical mean instead of the median changes the error. The effect of the estimates on room allocation and capacity planning is outside the scope of this study.

## Methods

### Design, setting and ethics

This retrospective study used routine data from a tertiary university hospital in Curitiba, Paraná, Brazil. The development period was July 2020 to December 2021, and the test period was 2022. Reference durations were computed in the first period and evaluated in the second (Fig 1B).

**Fig 1.**
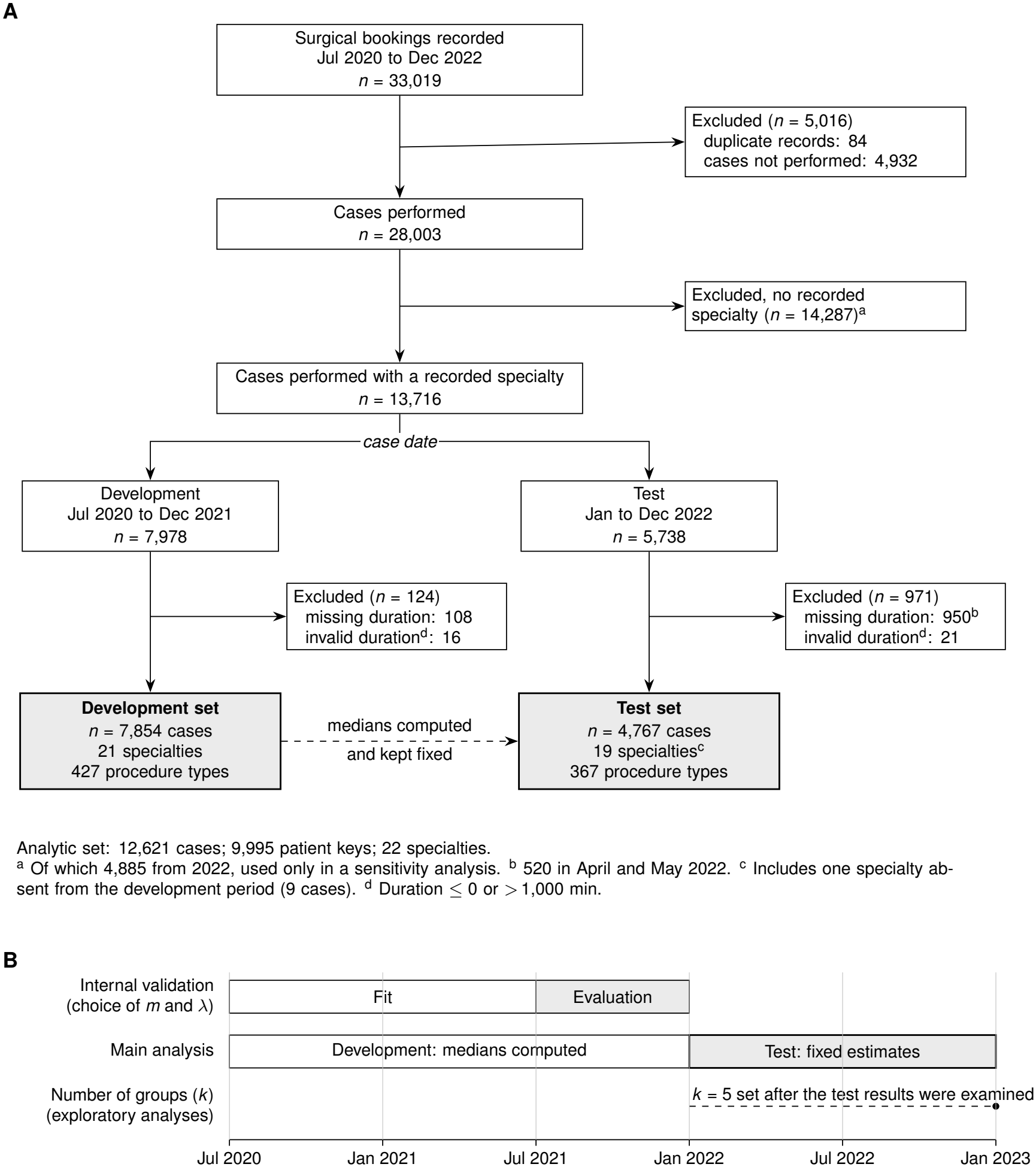
Case selection and temporal design of the study. (A) Selection flow, July 2020 to December 2022; exclusions are shown to the right of each step. (B) Internal validation, development and test periods. The medians were computed in the development period and kept fixed in the test period; the number of groups was set after the test results were examined.

The minimum number of cases per procedure type (*m*) and the parameters of the complementary analyses were chosen by internal validation within the development period, fitting on July 2020 to June 2021 and evaluating on July to December 2021, except for the number of groups (see “Reference durations compared”). For the main rule, which does not use groups, internal validation also yielded *m* = 1 (see “Reference durations compared”).

The study was approved by the Research Ethics Committee of the Pontifícia Universidade Católica do Paraná (CAAE 61432722.4.0000.0020; approval 5.587.800, 17 August 2022). The approved protocol provides for the use of secondary data exported by the information technology team of the hospital, without identification of patients or professionals and with a generic code for each patient, and includes a signed data use commitment. The authors received the data extract on 3 September 2025. Patients were identified only by a numeric code. The extract also contained dates of birth and names of health professionals; dates of birth were not used, surgeon names were replaced by codes before the analyses, and no identifying information is reported. The authors had no contact with patients, and individual informed consent was not obtained.

Reporting follows the STROBE and RECORD statements [29, 30]; the item-by-item correspondence is given in S1 Checklist.

### Data source and variables

The extract from the hospital information system contained 33,019 surgical bookings from July 2020 to December 2022. The unit of analysis was each case performed and recorded in the system. A case may include several procedures. The procedure type was identified by the code of the recorded principal procedure, and cases sharing the same code formed the history of that procedure type. The variable to be estimated was the recorded duration of each case, in minutes. Table 1 defines the fields used.

**Table 1.** Fields of the data extract and operational definitions.

| **Field** | **Operational definition** | **Use in the study** |
|---|---|---|
| Booking status | Category recorded in the system | Select performed cases |
| Case date | Start date; booking date when missing or unreadable | Split development and test periods |
| Duration | Value, in minutes, of the actual-duration field. The start and end time stamps were not confirmed. | Variable to be estimated; computation of the references |
| Principal procedure | Code of the principal procedure, in a format compatible with the Brazilian Unified Health System procedure table (SIGTAP, 10 digits) | Reference by procedure type |
| Specialty | Registered practice area of the surgeon associated with the record | References by specialty and by group |
| ICU referral | 1 when the time of referral to the intensive care unit is filled in; 0 when empty | Clustering attribute |
| Schedule type | Elective, urgent, emergency, or inpatient and add-on | Stratified analysis |
| Room | Recorded operating room | Error aggregated by room-day |
| Historical mean of the procedure type (derived) | Mean duration of the procedure type in the develop-ment period; overall median when there is no history. The extract does not contain the duration booked by the hospital. | Sensitivity analysis (mean versus median) |
| Surgeon | Identifier of the surgeon recorded for the case, replaced by a code | Procedure × surgeon reference; resampling |
| Patient key | Numeric code supplied in the extract | Patient-level resampling |

The correspondence between these fields and the column names in the extract is given in S1 Appendix. Patient and staff identifiers are not disclosed.

Eighty-four records were identical to another record in all fields; one occurrence of each was kept. After this step, no case number was repeated in the analytic set. The ICU indicator records whether a time field was filled in, not the clinical indication for intensive care; its interpretation is discussed in S2 Appendix.

### Case selection

We selected performed cases and excluded, in this order, records without specialty, without duration, with non-positive duration and with duration above 1,000 min (Fig 1A). The 1,000-min limit was operational and removed 27 records; another 10 had non-positive duration. These 37 invalid durations corresponded to 16 cases in the development period (4 non-positive and 12 above 1,000 min) and 21 in the test period (6 and 15). Another 61 cases lasted between 600 and 1,000 min. A sensitivity analysis examined the effect of this cut-off on the clustering of specialties.

### Reference durations compared

Table 2 summarizes the references compared. All were computed in the development period and kept fixed in the test period. We used the median because it minimizes the absolute error. The extract does not contain the duration booked by the hospital. To examine the choice of statistic, we also computed the historical mean duration of the procedure type, with the overall median when no history existed [12]. This reference uses the same information as the procedure-type median and does not represent the hospital’s booking practice.

**Table 2.** Reference durations compared in the 2022 test period.

| **Reference** | **Information required at booking** | **Rule** | **Role in the analysis** |
|---|---|---|---|
| Historical mean of the procedure type | Procedure type | Mean duration of the procedure type in the development period; overall median without history | Sensitivity (mean versus median) |
| Overall median | None | Median of all cases in the development period | Comparator |
| Specialty median | Specialty | Median of the specialty; overall median if absent from the development period | Scenario with specialty only |
| Group median | Specialty | Median of the specialty group; overall median if absent | Scenario with specialty only |
| Main rule | Procedure type | Median of the procedure type; overall median without history | Main contrast |
| Hierarchical rule | Procedure type and specialty | Median of the procedure type; group median without history; overall median without group | Secondary (depends on *k*) |
| Procedure × surgeon | Procedure type and surgeon | Median of the pair with at least 5 cases, otherwise hierarchical rule | Complementary analysis |
| Shrinkage | Procedure type and specialty | Weighted average of the procedure-type and group medians, Eq (5), with weight 1 | Complementary analysis |

In rules with more than one reference, the order of consultation indicates which estimate is used when history is lacking.

#### Main rule

To estimate the duration of a case, the median of previous durations of the same procedure type is used. If the history of that type is insufficient, the median of all cases in the development period is used.

Let *D* be the set of indices of cases in the development period. For each *i ∈ D*, *p_i_* is the procedure type and *t_i_* the recorded duration, in minutes. For each type *p*, the history is the subset *D_p_* = *{ i ∈ D* : *p_i_* = *p}*, with *n_p_* = *|D_p_|* cases. The overall median uses all development cases, and the median by type is defined when the type has history:

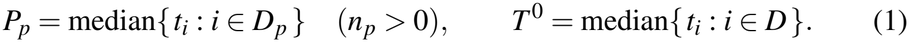

For a test case *j* of type *p _j_*, the estimated duration is

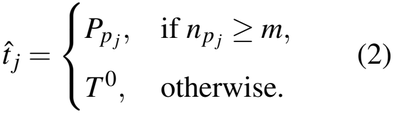

The medians remain fixed throughout the test period. Specialty groups enter only the secondary rules. Numerical examples of each formula in this section are given in S1 Appendix.

#### Specialty groups

Each specialty *e* was represented by the median duration, *d_e_*, and by the proportion of records with an ICU referral time, *q_e_*, standardized with the mean and population standard deviation of the specialties with at least 30 development cases (set *F*), that is, **z***_e_* = ((*d_e_ − d̄*)*/s_d_,* (*q_e_ − q̄*)*/s_q_*), where *d̄*, *q̄*, *s_d_* and *s_q_* are the population means and standard deviations in *F*. Groups were obtained by k-means with k-means++ initialization [31, 32], implemented in scikit-learn [33], which minimizes the inertia

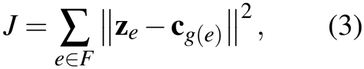

where **z***_e_* is the standardized vector of specialty *e*, *g*(*e*) identifies its group and **c***_g_*_(*e*)_ is the centroid of that group. We ran 1,000 initializations and kept the solution with the lowest inertia, without a guarantee of global optimality. Specialties with fewer than 30 cases were assigned to the nearest centroid, with centroids held fixed.

#### Number of groups

In internal validation, the MAE varied little between four and ten groups (60.8 to 61.1 min), with the lowest value at nine, and did not identify a number of groups. The number of groups was set at five (*k* = 5) on the basis of the lowest error observed in the 2022 test period (see “Specialty groups”). For this reason, contrasts that depend on the groups are exploratory. The main contrast does not use groups.

The reference for each group *b* was the median of the individual durations of the cases of its specialties:

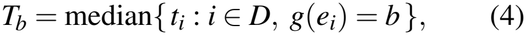

where *e_i_* is the specialty of case *i*; *D* and *t_i_* are defined before Eq (1).

#### Minimum history

The median *P_p_* of Eq (1) was used only when the procedure type had at least *m* development cases. The value of *m* was chosen in internal validation among 1, 2, 3, 5, 10, 20 and 30: we adopted the value with the lowest MAE, rounded to two decimals, and, in case of a tie, the smallest value. For the main rule, *m* = 1 had the lowest MAE (50.32 min, compared with 50.49 min with *m* = 2). For the hierarchical rule, *m* = 1 and *m* = 2 tied (49.91 min), and the tie-break led to *m* = 1. By the same procedure, among 1, 2, 3, 5, 10, 20 and 30 cases, the minimum for the procedure-surgeon pair was set at five.

#### Shrinkage towards the group

Eq (5) combines the median of the procedure type and that of the specialty group, with weights proportional to the historical volume of the type:

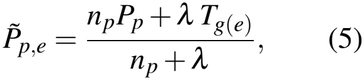

where *T_g_*_(*e*)_ is the median of the group of specialty *e* and *n_p_* is the number of development cases of type *p*. Among 0, 1, 2, 5, 10, 20, 50 and 100, the weight *λ* = 1 was chosen by the same criterion [13]. Without history, the group median is used and, if unavailable, the overall median.

#### Order of application of the secondary rules

The references are obtained in five steps: (i) compute, with the development cases, *d_e_*, *q_e_* and *n_e_* (number of cases) for each specialty; (ii) standardize the attributes and obtain the groups in *F* by Eq (3); (iii) assign the remaining specialties to the nearest centroid; (iv) compute the overall, group and procedure-type medians; (v) estimate each test case with the first available reference in the order of Table 2.

### Error measures

For each case, the error was the difference between the observed and the estimated duration. The primary measure was the MAE, in minutes per case. The MAE was decomposed into mean underestimation (positive part of observed minus estimated duration) and mean overestimation (positive part of the reverse difference), which add up to the MAE. As complementary measures we computed the proportion of cases underestimated by more than 30 min, the cumulative underestimation over the year, in hours, and the median absolute error.

An exploratory complementary analysis described the mean bias (mean of observed minus estimated duration; positive values indicate underestimation), the root mean squared error and the percentiles of the errors. The long-duration subset used the 90th percentile of duration in the development period. Specialties and procedure types were summarized individually when they had at least 30 test cases. Errors were reported by schedule type and summed by room and day. The room-day sum included only cases in the analytic set and was interpreted as an aggregate discrepancy between estimates and durations, not as a measure of room utilization.

### Statistical analysis

The main analysis compared the MAE of the main rule with that of the overall median. The decision to present the main rule as the main comparison was made during the retrospective analysis; its parameters were defined in the development period (see “Reference durations compared”). The secondary comparisons were: the hierarchical rule versus the overall median and versus the main rule; the historical mean of the procedure type versus the main rule; the specialty groups versus the specialty median; and the procedure-surgeon pair and shrinkage versus the hierarchical rule. These comparisons were not adjusted for multiplicity.

For comparisons between references with similar performance, we used a descriptive margin of *±*1 min, defined after the analysis, and checked whether the 95% CI of the difference lay entirely within it. The margin was not used as a formal equivalence test.

Percentile 95% intervals were computed from 2,000 paired resamples [34]. Cases were resampled jointly by numeric patient key; in the aggregate analysis, the unit was the room-day. Estimates were held fixed across resamples, so the intervals express the uncertainty in the test period for references that had already been formed; the choice of *k* is not part of this uncertainty. In a sensitivity analysis, the resampling unit was the surgeon.

The main analyses were run in Python 3.11.15 with pandas 3.0.2, NumPy 2.4.4 and scikit-learn 1.8.0; the versions used in the complementary analyses are given in S1 Appendix. The historical mean of the procedure type was computed in Python 3.9.6 with pandas 2.3.3, NumPy 2.0.2 and scikit-learn 1.6.1; in this environment the main contrast was recomputed to check reproducibility (S1 Code).

### Repeatability, stability and sensitivity

The repeatability of k-means was examined over 100 seeds for 1, 10, 100 and 1,000 initializations, recording how often each configuration reached the reference inertia obtained with 5,000 initializations (tolerance 10*^−^*^9^). Group stability was examined in 500 patient-level resamples of the development period. The Jaccard coefficient compared each group with the most similar group of each replicate [35]; the stability criterion was a mean Jaccard of at least 0.75. Change in the groups between periods was described by the adjusted Rand index [36], restricted to specialties with at least 30 cases in both periods.

Sensitivity analyses examined: the duration cut-off (no cut-off and 600 min); a minimum of 20 or 50 cases for fitting the groups; clustering on duration alone; 2 to 10 groups; for the hierarchical rule, the 0.6, 0.7 and 0.8 quantiles applied equally to the durations of the procedure type, the specialty group and the whole set, instead of the median; references rounded up to the next multiple of 30 min; five temporal scenarios, namely the original window, development restricted to 2021 and to the second half of 2021 with the same 2022 test period, and two half-year windows, with development in the second half of 2020 and test in the first half of 2021, and with development in the second half of 2021 and test in the first half of 2022; exclusion of April and May 2022, months with concentrated missing durations; exclusion of inpatient and add-on cases; the comparison, by band of historical volume, between the procedure-type median and the overall median; and the application of the main rule to the 2022 cases without a recorded specialty.

### Use of artificial intelligence tools

Claude (Anthropic) and ChatGPT (OpenAI) were used to support the programming of the analyses, the preparation of the figures and the revision of the text. They were not used to generate, impute or alter data. The code of the rules was tested on artificial data, the main contrast was recomputed in a second computing environment, the numbers in the text were checked against the aggregate result files, and the references were checked against bibliographic records. The authors reviewed and edited all content and take full responsibility for it.

## Results

### Cases analysed

Of the 33,019 bookings, 28,003 corresponded to cases performed after de-duplication (Fig 1A). Missing specialty excluded 14,287 of them (51.0%). Among cases with a specialty, duration was missing in 108 of 7,978 (1.4%) in the development period and in 950 of 5,738 (16.6%) in 2022; 520 of these were in April and May 2022. The analytic set comprised 12,621 cases (7,854 in development and 4,767 in test), 9,995 patient keys and 22 specialties. Table 3 describes the periods and the cases excluded for lack of specialty. The proportion of records with an ICU referral fell from 12.2% in the development period to 7.4% in the test period. Of the 294 inpatient and add-on cases of 2022 with a recorded specialty, 128 (43.5%) had no duration.

**Table 3.** Characteristics of the cases in the development and test periods and of those excluded for lack of specialty.

| **Characteristic** | **Development, Jul 2020–Dec 2021** | **Test, 2022** | **Excluded, no specialty** |
|---|---|---|---|
| Cases, n | 7,854 | 4,767 | 14,287 |
| Duration, median (P25–P75), min | 135 (88–191) | 143 (85–200) | 135 (86–205)<sup>b</sup> |
| ICU referral recorded, % | 12.2 | 7.4 | 11.7 |
| Specialties, n | 21 | 19<sup>a</sup> | – |
| Distinct procedure types, n | 427 | 367 | 662 |
| Elective, n (%) | 2,004 (25.5) | 1,521 (31.9) | 4,377 (30.6) |
| Urgent, n (%) | 1,211 (15.4) | 764 (16.0) | 2,219 (15.5) |
| Emergency, n (%) | 4,638 (59.1) | 2,318 (48.6) | 7,678 (53.7) |
| Inpatient and add-on, n (%) | 1 (0.0) | 164 (3.4) | 13 (0.1) |

<sup>a</sup> Includes one specialty absent from the development period, with 9 cases in 2022; 22 specialties in total. <sup>b</sup> Computed among the 13,448 records with a valid duration. P25–P75: interquartile range. ICU: intensive care unit.

### Error of the references in 2022

The MAE was 77.7 min with the overall median and 64.0 min with the main rule. The difference was *−*13.7 min (95% CI *−*15.2 to *−*12.3), a reduction of 17.6% (Table 4, Fig 2A and S1 Table).

**Fig 2.**
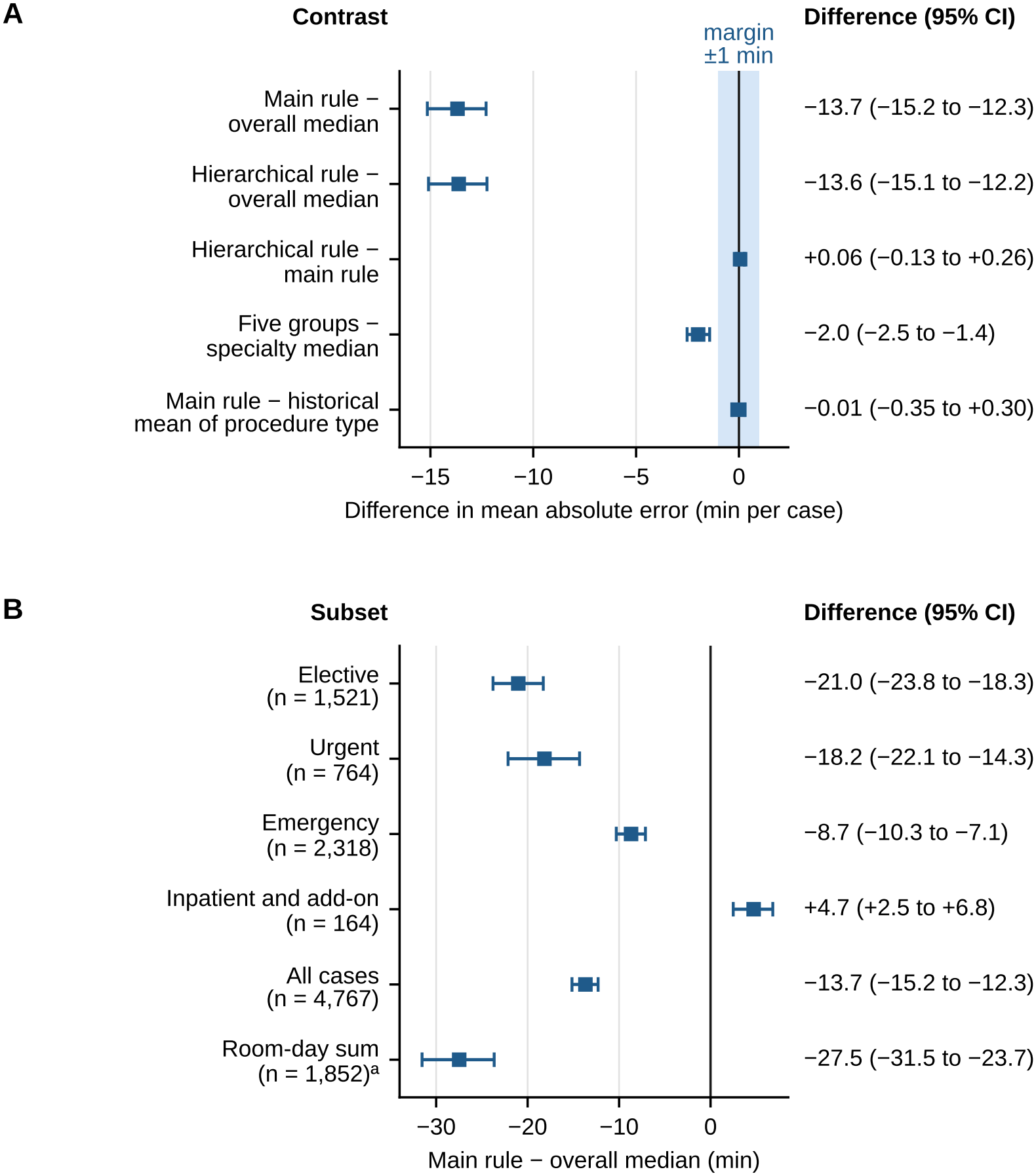
Paired differences in mean absolute error in the 2022 test period. (A) Contrasts between references; the main contrast compares the main rule with the overall median, and the shaded band marks the descriptive margin of *±*1 min. (B) Main rule minus overall median, by schedule type and for the room-day sum. Squares show the estimate and bars the 95% confidence interval from paired resampling (by patient in A and in the schedule-type subsets; by room-day for the room-day sum). Negative values indicate lower error for the first reference. ^a^ Error of the sum of durations by room and day, in minutes per room-day. Contrasts involving specialty groups are exploratory.

**Table 4.** Error of the reference durations in the 4,767 cases of 2022.

| **Reference** | **MAE (min)** | **Mean under-estimation (min)** | **Mean over-estimation (min)** | **Under-estimated** >**30 min (%)** | **Cumulative under-estimation (h)** |
|---|---|---|---|---|---|
| Overall median | 77.69 | 51.54 | 26.14 | 38.9 | 4,095 |
| Main rule | 64.01 | 38.69 | 25.31 | 30.7 | 3,074 |
| Hierarchical rule | 64.06 | 38.89 | 25.17 | 30.9 | 3,090 |
| Historical mean of the procedure type | 64.02 | 35.32 | 28.70 | 27.8 | 2,807 |
| Specialty median | 75.16 | 47.28 | 27.89 | 37.7 | 3,756 |
| Group median, 5 groups | 73.18 | 47.95 | 25.23 | 36.8 | 3,810 |
| Group median, 7 groups | 75.40 | 45.84 | 29.57 | 35.2 | 3,642 |
| Procedure × surgeon | 63.61 | 38.93 | 24.68 | 31.4 | 3,093 |
| Shrinkage, Eq (5) | 63.01 | 39.79 | 23.23 | 31.6 | 3,161 |

Lower values are better in all columns. Rows follow the order of the analysis: comparator, main contrast and secondary comparisons. MAE: mean absolute error, equal to the sum of mean underestimation and mean overestimation (computed before rounding). Means include cases with zero error in the respective direction. Cumulative underestimation equals mean underestimation multiplied by the number of cases (4,767) and divided by 60. In the specialty and group references, the 9 cases of a specialty absent from the development period received the overall median. The historical mean of the procedure type uses the mean development duration of the procedure type or, without history, the overall median; it does not correspond to the duration booked by the hospital, which is absent from the extract.

Mean underestimation fell from 51.5 to 38.7 min, and the proportion of cases underestimated by more than 30 min fell from 38.9% to 30.7%. The sum of the differences in cases whose estimate fell short of the recorded duration went from 4,095 to 3,074 hours. Mean overestimation was 26.1 min with the overall median and 25.3 min with the main rule.

The MAE of the hierarchical rule was 64.1 min. Compared with the overall median, the difference was *−*13.6 min (95% CI *−*15.1 to *−*12.2). The median absolute error fell from 56.0 min with the overall median to 40.5 min with the main rule, and was 41.0 min with the hierarchical rule.

History of the same procedure type existed for 4,499 cases (94.4%). The hierarchical rule fell back on the group in 264 (5.5%) and on the overall median in 4 (0.1%). Compared with the main rule, the difference was +0.06 min (95% CI *−*0.13 to +0.26), within the descriptive margin of *±*1 min, which corresponds to about 1.6% of the MAE of the main rule. In the 268 cases without history, the errors with the group and the overall median were 98.5 and 97.5 min (95% CI of the difference *−*2.3 to +4.6), an inconclusive result.

The main rule and the historical mean of the procedure type, which use the same information, differed in MAE by *−*0.01 min (95% CI *−*0.35 to +0.30), within the descriptive margin of *±*1 min defined after the analysis. The mean showed less underestimation (35.3 versus 38.7 min) and more overestimation (28.7 versus 25.3 min).

Compared with the hierarchical rule, the procedure-surgeon pair reduced the MAE by 0.45 min (95% CI *−*0.87 to *−*0.06), a detectable difference within the descriptive margin, and shrinkage by 1.05 min (95% CI *−*1.38 to *−*0.72), a small reduction whose interval extends beyond the margin.

### Error by historical volume of the procedure type

With *m* = 1, the value chosen in internal validation (S2 Table), some estimates relied on very few cases. In Table 5, the MAE of the main rule fell from 152.4 min to 49.8 min as the history grew from one case to 20 or more. In the bands with history, the hierarchical rule coincides with the main rule. In the 443 cases of procedure types with a single historical case (9.3% of the test set), the MAE was 152.4 min with the procedure-type median and 153.3 min with the overall median. The difference was *−*0.8 min (95% CI *−*5.6 to +3.6), inconclusive for the band as a whole.

**Table 5.** Mean absolute error in the 2022 test period by number of development cases of the procedure type.

| **Development cases of the procedure type** | **Procedure types, n** | **Test cases, n (%)** | **MAE, main rule (min)** | **MAE, hierarchical rule (min)** | **MAE, shrinkage (min)** | **MAE, overall median (min)** |
|---|---|---|---|---|---|---|
| 0 (no history) | 93 | 268 (5.6) | 97.5 | 98.5 | 98.5 | 97.5 |
| 1 | 41 | 443 (9.3) | 152.4 | 152.4 | 142.0 | 153.3 |
| 2–4 | 62 | 148 (3.1) | 76.5 | 76.5 | 71.7 | 93.3 |
| 5–19 | 97 | 574 (12.0) | 59.4 | 59.4 | 60.2 | 93.2 |
| ≥ 20 | 74 | 3,334 (69.9) | 49.8 | 49.8 | 49.7 | 62.7 |

MAE: mean absolute error. In the no-history band, the hierarchical rule and shrinkage use the group median (264 cases) or the overall median (4 cases). Procedure types were counted within each band in the test period. In the bands with history, the hierarchical rule coincides with the main rule; in the no-history band, the overall median corresponds to the main rule.

One procedure type had one case in the development period and 343 in the test period. These cases made up 77.4% of the band, and 147 of them were inpatient and add-on cases. For this procedure type, the MAE was higher with the main rule (171.9 min) than with the overall median (163.5 min), with a 95% CI of the difference of +6.9 to +10.0 min. In the other 40 procedure types (100 cases), a single historical case reduced the MAE from 118.3 to 85.6 min (95% CI of the difference *−*51.7 to *−*15.3; S3 Table).

Compared with the overall median, the reduction was 16.8 min with two to four cases (95% CI *−*29.2 to *−*4.1), 33.7 min with 5 to 19 (95% CI *−*39.1 to *−*28.3) and 12.9 min with 20 or more (95% CI *−*14.4 to *−*11.4).

Shrinkage had a lower MAE in the bands of one and of two to four cases (142.0 and 71.7 min, compared with 152.4 and 76.5 min).

### Error by schedule type and by room-day

The reduction in error varied with schedule type (Table 6 and Fig 2B). With the main rule, it was largest in elective cases, from 85.9 to 64.8 min (*−*21.0; 95% CI *−*23.8 to *−*18.3), and in urgent cases (*−*18.2; 95% CI *−*22.1 to *−*14.3), and smallest in emergency cases (*−*8.7; 95% CI *−*10.3 to *−*7.1).

**Table 6.** Mean absolute error in the 2022 test period, by schedule type and for the room-day sum.

| **Subset** | **Units, n** | **Overall median (min)** | **Group median, 5 groups (min)** | **Main rule (min)** | **Hierarchical rule (min)** |
|---|---|---|---|---|---|
| Elective | 1,521 | 85.86 | 79.00 | 64.84 | 64.69 |
| Urgent | 764 | 80.96 | 72.07 | 62.80 | 63.48 |
| Emergency | 2,318 | 63.73 | 62.73 | 55.04 | 55.14 |
| Inpatient and add-on | 164 | 183.96 | 172.11 | 188.67 | 187.03 |
| All cases | 4,767 | 77.69 | 73.18 | 64.01 | 64.06 |
| Room-day sum | 1,852 room-days | 140.02 | 130.19 | 112.53 | 112.41 |

Lower values are better. For the room-day sum, the error is the absolute difference between the sum of observed durations and the sum of estimated durations, considering only cases in the analytic set. Differences between the main rule and the overall median and their confidence intervals are shown in Fig 2B and S3 Table.

In inpatient and add-on cases, the error was high with every reference, and the main rule had a higher error than the overall median (+4.7; 95% CI +2.5 to +6.8); 147 of these 164 cases belonged to the procedure type with a single historical case described under “Error by historical volume of the procedure type”. This category had four distinct procedure types and a wide spread of duration (P25–P75 of 17.5 to 355 min).

For the room-day sum (1,852 room-days, with a mean of 2.6 analytic cases each), the error fell from 140.0 to 112.5 min (*−*27.5; 95% CI *−*31.5 to *−*23.7).

The difference between the hierarchical rule and the main rule was below 2 min in every subset (Table 6). In urgent and in inpatient and add-on cases, the interval exceeded the *±*1 min margin (S3 Table). This difference arises only from cases without history of the procedure type (16 of the 164 inpatient and add-on cases), and the subsets are exploratory.

### Specialty groups

Of the 21 specialties of the development period, 16 had at least 30 cases and entered the fit; the other five were assigned to the nearest centroid. The five groups differed in median duration, from 83 to 200 min, and in the proportion of records with an ICU referral time, from 4.2% to 33.7% (Table 7, Fig 3 and S4 Table). Group A contained half of the development cases. In the test period, four and five groups had the lowest MAE between 2 and 10 groups (72.96 and 73.18 min), with no detectable difference between them (five minus four: +0.2 min; 95% CI *−*0.1 to +0.5), and five groups had a lower error than seven groups (75.40 min), the configuration used in the initial analyses; five groups were therefore adopted (S5 Table).

**Fig 3.**
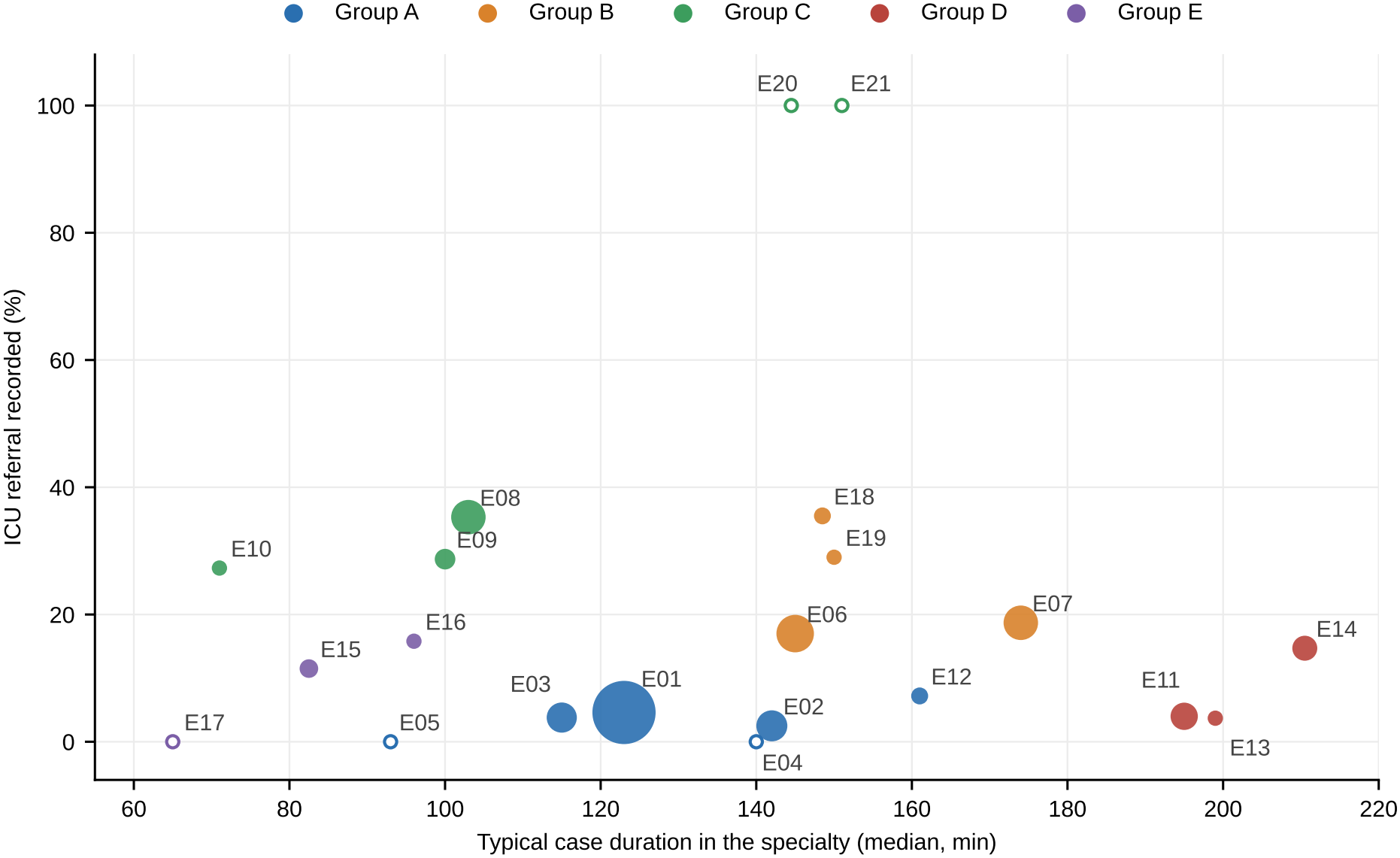
Specialties by median duration and proportion of records with an ICU referral time in the development period. Each circle is a coded specialty (E01 to E21); colour indicates the group and area is proportional to case volume, with a minimum size so that small specialties remain visible. Open circles indicate specialties with fewer than 30 cases, assigned to the nearest centroid after the fit. ICU: intensive care unit.

**Table 7.** Specialty groups formed with the cases of July 2020 to December 2021.

| **Group** | **Specialties, n** | **Cases, n (%)** | **Duration, median (P25–P75), min** | **ICU referral recorded, %** |
|---|---|---|---|---|
| A | 6 | 3,902 (49.7) | 126 (85–175) | 4.2 |
| B | 4 | 1,819 (23.2) | 158 (114–205) | 19.7 |
| C | 5 | 976 (12.4) | 101.5 (66–167) | 33.7 |
| D | 3 | 881 (11.2) | 200 (135–265) | 8.2 |
| E | 3 | 276 (3.5) | 83 (55–151) | 13.0 |
| Total | 21 | 7,854 (100.0) | 135 (88–191) | 12.2 |

Groups are labelled in decreasing order of case volume. P25–P75: interquartile range. ICU: intensive care unit.

In the exploratory comparison with the specialty alone, five groups had an MAE difference of *−*2.0 min compared with the specialty median (95% CI *−*2.5 to *−*1.4). The gain depended on the number of groups: with seven groups, the MAE (75.4 min) was similar to that of the specialty median (75.2 min). With 100 or more initializations, all 100 seeds reached the reference inertia. Two of the five groups met the stability criterion (mean Jaccard *≥* 0.75): A (0.81) and D (0.86); B, C and E reached 0.64, 0.65 and 0.71 (S2 Appendix). Between the development and test periods, the adjusted Rand index was 0.57 for the 13 specialties with at least 30 cases in both.

### Sensitivity analyses

The duration cut-off, the minimum of 20 or 50 cases and clustering on duration alone were examined with respect to the specialty groups, which do not enter the main rule. Without an upper cut-off, with a 600-min cut-off and with a minimum of 20 cases, the groups were identical to those of the main analysis (adjusted Rand index 1.00); with a minimum of 50 cases, the index was 0.46. With median duration as the only attribute, five groups had an MAE of 74.9 min, compared with 75.2 min for the specialty median. With references rounded up to the next multiple of 30 min, the MAE was 66.9 min for the hierarchical rule and 77.7 min for the overall median; mean underestimation fell to 32.2 and 44.0 min, and mean overestimation rose to 34.7 and 33.6 min (S2 Appendix).

For the hierarchical rule, higher quantiles reduced underestimation and increased overestimation and the MAE (S6 Table).

With the same 2022 test period, restricting the development period to 2021 or to the second half of 2021 raised the MAE of the main rule from 64.0 to 64.9 and 66.5 min. Across the five temporal scenarios, the difference between the hierarchical rule and the main rule ranged from *−*0.5 to +0.3 min (S7 Table).

Without April and May 2022 (389 test cases removed), the difference between the main rule and the overall median was *−*14.1 min (95% CI *−*15.6 to *−*12.6).

The inpatient and add-on category had a single case in the development period. Without the 164 inpatient and add-on cases (4,603 cases), the MAE was 73.9 min with the overall median and 59.6 min with the main rule (*−*14.3; 95% CI *−*15.8 to *−*12.9; by surgeon, *−*20.5 to *−*9.4).

Among the 4,885 cases performed in 2022 without a recorded specialty, a reference for the procedure type existed in 77.3% and the main rule reduced the MAE from 78.2 to 66.2 min (difference *−*12.0 min; 95% CI *−*13.7 to *−*10.5). These cases passed the same duration filters.

With resampling by surgeon (49 surgeons in the test period), the difference between the main rule and the overall median had a 95% CI of *−*20.1 to *−*8.3 min. With this resampling, the difference between five groups and the specialty median (95% CI *−*6.2 to +0.9) and the differences of the procedure-surgeon pair (95% CI *−*1.10 to +0.26) and of shrinkage (95% CI *−*3.01 to +0.14) versus the hierarchical rule were no longer detected. The contrast between the main rule and the historical mean of the procedure type had a 95% CI of *−*0.56 to +0.58, still within the descriptive margin.

In the complementary descriptive analysis, the mean and the median by procedure type had the same 90th percentile of absolute error (136 min). The 95th percentile was 178.6 min for the mean and 185.7 min for the median (S8 Table). The remaining analyses are reported in S2 Appendix.

In the environment used for the historical mean (Python 3.9.6), the main contrast was reproduced without difference (S1 Code).

## Discussion

### Main findings

In the hospital studied, the main rule, based on the median by procedure type, had a mean absolute error 13.7 min lower per case (17.6%) than the overall median. This contrast does not depend on the clustering of specialties. The reduction came mostly from less underestimation and was largest in elective cases (*−*21.0 min), which are scheduled in advance; for the room-day sum, the error fell by 27.5 min. The history of the same procedure type covered 94.4% of the test cases. The hierarchical rule and the historical mean of the procedure type had errors similar to those of the main rule, and the mean shifted part of the error from underestimation to overestimation. With specialty information alone, the gain from the groups was small, was not detected with resampling by surgeon and had limited stability. The largest errors occurred in procedure types with a single historical case.

### Comparison with the literature

The MAE of 64.0 min corresponded to 40% of the mean duration in the test period (160.4 min). Macario and Dexter studied the estimation of case duration when the surgeon had not recently scheduled the procedure, a situation similar to that of the main rule, which uses the history of the procedure type without distinguishing the surgeon, and reported an average absolute error of 1.1 h for an average duration of 3.1 h, about 35% [12]. In another setting, Kayış et al. reported a mean absolute deviation of 42.7 min for the estimate in use and a reduction of 2.0 min after adjustment [14]. Differences in procedure mix and in the definition of duration limit these comparisons. For more complex models, superiority over current practice also depended on context [16]; in a recent systematic review, machine learning models reduced the error of traditional estimates by 25.7% on average, often with limited validation [17]. In a multicentre implementation, a human-in-the-loop tool that flagged cases whose scheduled duration fell outside the range predicted by a model reduced the mean absolute error of the rescheduled cases from 57.4 to 34.2 min [37]. The main rule offers such studies a local and reproducible baseline.

Coverage by history also differed from earlier reports. Only 5.6% of the test cases had no history of the procedure type, compared with 36.5% without history of the same procedure type and surgeon at the tertiary suite studied by Zhou et al. [18]. These figures are not directly comparable, because the main rule ignores the surgeon, uses a fixed 18-month history and relies on the principal procedure code alone rather than on the combination of scheduled procedures. Broad categories of procedures reduce parameter uncertainty at the expense of greater process variability [27]. Zhou et al. also concluded that relying solely on historical times is probably an ineffective way to have cases finish on time. The lower error reported here is therefore a reference point for evaluating estimates, not evidence that schedules would run on time.

For procedures with few or no historical data, Dexter and Ledolter proposed Bayesian predictions of operating room time [13]. In these methods, the weight of the scheduled duration can be expressed as an equivalent number of historical cases, and most cases (79% to 88%) have either very few (0 to 2) or many (more than 10) historical cases [20]. The shrinkage of Eq (5) follows a similar logic in a simpler form: the group median acts as prior information whose weight decreases as the history of the procedure type grows. In this study, shrinkage reduced the error mainly in the bands with one and with two to four historical cases, but the overall gain was small and was not detected with resampling by surgeon. For cases without history, the group median had no detectable advantage over the overall median.

Clustering of similar cases has been used to build master surgical schedules in blocks [28]. Here, clustering of specialties was tested for estimating duration, and the gain over the specialty median was small and sensitive to methodological choices. The similar MAE of the median and of the mean of the procedure type, with different decompositions, is consistent with the skewness of durations [4]: with a long right tail, the mean lies above the median and trades underestimation for overestimation.

Procedure types with a single historical case had the largest error. In this band, the comparison with the overall median was inconclusive because a single procedure type, with one development case and 343 test cases, dominated the result; this pattern is compatible with a change in recording or in case mix between the periods. In the other procedure types of the band, a single case already reduced the error. Internal validation chose *m* = 1, but these results show the risk of estimating from a single case when the case mix changes. Shrinkage reduces this risk. With *λ* = 1, Eq (5) assigns to a procedure type with a single historical case the average of that duration and the median of the specialty group, so that an atypical case carries only half of the weight in the estimate. In this band, the MAE fell from 152.4 min with the main rule to 142.0 min with shrinkage (Table 5), a descriptive difference without a reported confidence interval. Another option would be to require at least two historical cases (*m* = 2) and to use the group median below this minimum, as in the hierarchical rule; this option, however, was examined only in internal validation, where it tied with *m* = 1 (see “Reference durations compared”).

These results support using the median by procedure type as a baseline in studies that predict surgical case duration. It requires only the principal procedure code and the history of durations, can be reproduced in other services that record these fields, and allows the gain of a more complex model to be expressed as a difference from what routine records already provide.

### Variation by schedule type and change in case mix

The larger reduction in elective cases matters because these are the cases distributed in advance on the schedule. In emergency cases, which made up almost half of the test set, the reduction was smaller. In these cases, the overall median already had the lowest error among the schedule types (63.7 min, compared with 85.9 min in elective cases), which left less room for gain. In inpatient and add-on cases, the high error with every reference is consistent with the small variety of procedure types and the wide spread of duration (see “Error by schedule type and by room-day”). For the room-day sum, the errors of individual cases offset each other only in part. With the main rule, the sum of individual absolute errors averaged about 165 min per room-day (64.0 min *×* 4,767 cases ÷ 1,852 room-days). The aggregate error would reach this value if all errors in a room-day had the same sign and would be zero if they cancelled out completely; the observed value, 112.5 min, indicates that about one third of the individual error was offset. Because this sum includes only the analytic cases, it should not be read as a measure of room utilization.

The case mix changed between the periods. The inpatient and add-on category had one case in the development period and 164 in the test period; emergency cases fell from 59.1% to 48.6% and elective cases rose from 25.5% to 31.9%; median duration rose from 135 to 143 min (Table 3). Part of these differences may reflect changes in recording rather than in clinical profile. Temporal validation measures the error of a historical reference in a period with a different case mix. Without inpatient and add-on cases, the reduction in error remained (see “Sensitivity analyses”).

### Data quality

In 2022, 43.5% of the inpatient and add-on cases with a recorded specialty had no duration (see “Cases analysed”). The result for this category describes the 164 cases that met all criteria, and the direction of the selection bias is unknown. Half of the performed cases had no recorded specialty, and missing durations were concentrated in two months of 2022. The mechanism behind these gaps was not identified. These losses limit the representativeness of the analytic set (Table 3), and because the mechanism is unknown, the direction in which they change the error cannot be predicted either. The analysis without April and May kept a difference of *−*14.1 min compared with the overall median, and the main rule also had a lower error in the 4,885 cases without a recorded specialty. The recording of the ICU referral time fell from 12.2% in the development period to 7.4% in the test period; it was not possible to separate changes in case profile from changes in recording. The main rule does not depend on the specialty and could be applied to cases without this field, whereas the references by specialty and by group depend on it. In databases with incomplete recording of the specialty, this is a practical advantage of the main rule.

### Implications for surgical scheduling

To apply the rule at booking, the principal procedure code must be available when the case is booked and must match the code recorded after surgery. The retrospective analysis used the principal procedure code recorded for the performed case. The extract included neither the code at booking nor the booked duration. In another hospital database, relating the description available before surgery to the codes assigned afterwards was also found to be difficult [38].

Because underestimation and overestimation have different costs, the choice between the median and a higher quantile depends on how much the service values avoiding overtime relative to avoiding idle rooms [39]. The data allow quantification of how many predictions fell short of or exceeded the observed duration. The impact on overtime or idle time also depends on case sequencing and on the resources available in each room. In simulation, lowering the mean absolute error of unbiased predictions did not increase labour productivity unless allocated hours were also increased, and bias can be corrected arithmetically before new predictors are evaluated [40]. Because the median of a right-skewed distribution lies below the mean, the main rule had a mean bias of +13.4 min per case (underestimation), which should be considered when it is used as a baseline. In another simulation, scheduling with a regression model instead of the historical mean by surgeon increased throughput and reduced underutilized time [41]; a similar evaluation is the next step for the main rule.

As an order of magnitude, the reduction of 13.7 min per case corresponds to about 1,088 h less absolute error over the 4,767 cases of 2022, of which 1,021 h was underestimation (from 4,095 to 3,074 h). These values measure the discrepancy between estimate and duration, not avoided overtime. In the temporal analysis, shorter development windows increased the error (see “Sensitivity analyses”), which favours using all available history and updating the medians periodically.

### Strengths and limitations

The study has four strengths. The references were computed in the development period and kept fixed in the test period, which reproduces the prospective use of a historical rule. The error was decomposed into underestimation and overestimation, which have different operational consequences. The confidence intervals accounted for dependence between cases of the same patient and, in a sensitivity analysis, of the same surgeon. The code and the aggregate results are available for reproduction (S1 Code).

Regarding design, the data come from a single university hospital. The main comparator was the overall median, a simple reference. The extract did not include the duration booked by the hospital; therefore, the gain over current practice could not be estimated and may be smaller, larger or nil. In another setting, surgeons’ estimates of surgical time fell short of the actual time by 10.4 min per case on average, with differences between specialties [42]. The decision to present the main rule as the main comparison was made during the retrospective analysis, although its parameters were defined in the development period. The *±*1 min margin was also defined after the analysis, and contrasts within it are descriptive. The choice of five groups after examining the test period makes the comparisons that depend on them exploratory.

Regarding the data, half of the performed cases had no recorded specialty, and 16.6% of the 2022 cases with a specialty had no duration, concentrated in April and May. If missing durations were concentrated in long or atypical cases, the MAE of both references would be underestimated; the analysis without April and May, however, kept the main difference (see “Sensitivity analyses”). The start and end time stamps of the duration were not confirmed: in most records, the value of the duration field did not match the differences between the available pairs of time stamps. If the field corresponds to the interval between incision and closure, the references do not include preparation, anaesthesia and room cleaning, which are part of the time booked on the schedule. The correspondence of the numeric key to each patient could not be confirmed.

Regarding context, the development period coincided with the COVID-19 pandemic, during which elective surgery cancellations were estimated on a global scale [43], and the timetable of suspension or resumption of activities at this hospital was not determined. Elective cases were proportionally less frequent in the development period (25.5%) than in the test period (31.9%); still, the largest reduction in error occurred in them, which does not suggest that this imbalance favoured the main rule. An observational study found differences in duration between teaching and other hospitals [44], and the individual participation of residents was not recorded in this study.

Regarding analysis, patient-level resampling does not capture all dependence between cases of the same surgeon or of the same day. Resampling by surgeon produced wider intervals but kept the main difference (see “Sensitivity analyses”).

## Conclusions

In this university hospital, estimating surgical case duration with the median of the history of the same procedure type reduced the mean absolute error by 13.7 min per case (17.6%) compared with the overall median, in a temporal validation with fixed references. The reduction came mostly from less underestimation and was largest in elective cases. The historical mean had an error similar to that of the median, with less underestimation and more overestimation. Clustering specialties added little: the gain over the specialty median was small and of limited stability, and, without history of the procedure type, the group median had no detectable advantage over the overall median. Because it uses only routine records, the rule can serve as a baseline for evaluating predictive models. Before it is used for booking, it must be confirmed that the procedure code is available at the time of booking, the rule must be compared with the duration actually booked, and its effect on overtime and idle rooms must be evaluated in other hospitals.

## Supporting information

S1 Checklist (STROBE and RECORD)

## Declarations

### Data availability

Individual-level records contain health information from a hospital information system and cannot be shared publicly, to protect the confidentiality of patients and staff. Requests for access for research purposes may be sent to the Research Ethics Committee of the Pontifícia Universidade Católica do Paraná, reference CAAE 61432722.4.0000.0020, and depend on institutional authorization. The aggregate results behind the tables and figures and the analysis code are in the supporting information files.

## Acknowledgments

The authors thank the hospital staff for supporting the research, especially the committee responsible for the internal evaluation and validation of the project and the information technology team for extracting the data from the hospital information system.

## Supporting information

**S1 Checklist. STROBE and RECORD item correspondence.** (DOCX)

**S1 Appendix. Data extract fields, parameters, implementation of the method and numerical examples of the formulas.** (DOCX)

**S2 Appendix. Complementary checks and results.** Includes group stability, the adjusted Rand index and data preparation variants. (DOCX)

**S1 Table. Complementary error indicators.** Bias is defined as observed minus estimated duration; positive values indicate underestimation. (XLSX)

**S2 Table. Parameters chosen in internal validation.** Minimum number of cases per procedure type, minimum for the procedure *×* surgeon pair and shrinkage weight. (XLSX)

**S3 Table. Error of the main rule by subset.** Schedule type, room-day, band of historical volume and analysis without inpatient and add-on cases. (XLSX)

**S4 Table. Coded specialties and groups.** (XLSX)

**S5 Table. Error with 2 to 10 groups in internal validation and in the test period.** (XLSX)

**S6 Table. Error with quantiles of the history.** (XLSX)

**S7 Table. Sensitivity to the development window and data quality records.** (XLSX)

**S8 Table. Exploratory distribution of errors by rule and subset.** Positive values indicate underestimation; aggregate subsets only. (XLSX)

**S1 Code. Analysis code, aggregate results and reproduction instructions.** (ZIP)

## References

1. Macario A. What does one minute of operating room time cost? J Clin Anesth. 2010;22(4):233–6. doi: 10.1016/j.jclinane.2010.02.003

2. Childers CP, Maggard-Gibbons M. Understanding costs of care in the operating room. JAMA Surg. 2018;153(4):e176233. doi: 10.1001/jamasurg.2017.6233

3. Eijkemans MJC, van Houdenhoven M, Nguyen T, Boersma E, Steyerberg EW, Kazemier G. Predicting the unpredictable: a new prediction model for operating room times using individual characteristics and the surgeon’s estimate. Anesthesiology. 2010;112(1):41–9. doi: 10.1097/ALN.0b013e3181c294c2

4. Strum DP, May JH, Vargas LG. Modeling the uncertainty of surgical procedure times: comparison of log-normal and normal models. Anesthesiology. 2000;92(4):1160–7. doi: 10.1097/00000542-200004000-00035

5. Dexter F, Macario A, Ledolter J. Identification of systematic underestimation (bias) of case durations during case scheduling would not markedly reduce overutilized operating room time. J Clin Anesth. 2007;19(3):198–203. doi: 10.1016/j.jclinane.2006.10.009

6. Cardoen B, Demeulemeester E, Beliën J. Operating room planning and scheduling: a literature review. Eur J Oper Res. 2010;201(3):921–32. doi: 10.1016/j.ejor.2009.04.011

7. Guerriero F, Guido R. Operational research in the management of the operating theatre: a survey. Health Care Manag Sci. 2011;14(1):89–114. doi: 10.1007/s10729-010-9143-6

8. Beliën J, Demeulemeester E. Building cyclic master surgery schedules with leveled resulting bed occupancy. Eur J Oper Res. 2007;176(2):1185–204. doi: 10.1016/j.ejor.2005.06.063

9. van Oostrum JM, Van Houdenhoven M, Hurink JL, Hans EW, Wullink G, Kazemier G. A master surgical scheduling approach for cyclic scheduling in operating room departments. OR Spectrum. 2008;30(2):355–74. doi: 10.1007/s00291-006-0068-x

10. Korzhenevich G, Zander A, Nickel S, Schuster M. OP-Planung – der Einsatz quantitativer Methoden zur Entscheidungsunterstützung. OP-Management up2date. 2021;1(4):327–39. doi: 10.1055/a-1639-3848

11. Dexter F, Epstein RH. Fundamentals of operating room allocation and case scheduling to minimize the inefficiency of use of the time. Perioper Care Oper Room Manag. 2024;35:100379. doi: 10.1016/j.pcorm.2024.100379

12. Macario A, Dexter F. Estimating the duration of a case when the surgeon has not recently scheduled the procedure at the surgical suite. Anesth Analg. 1999;89(5):1241–5. doi: 10.1097/00000539-199911000-00030

13. Dexter F, Ledolter J. Bayesian prediction bounds and comparisons of operating room times even for procedures with few or no historic data. Anesthesiology. 2005;103(6):1259–67. doi: 10.1097/00000542-200512000-00023

14. Kayış E, Khaniyev TT, Suermondt J, Sylvester K. A robust estimation model for surgery durations with temporal, operational, and surgery team effects. Health Care Manag Sci. 2015;18(3):222–33. doi: 10.1007/s10729-014-9309-8

15. Bartek MA, Saxena RC, Solomon S, Fong CT, Behara LD, Venigandla R, et al. Improving operating room efficiency: machine learning approach to predict case-time duration. J Am Coll Surg. 2019;229(4):346–354.e3. doi: 10.1016/j.jamcollsurg.2019.05.029

16. Spence C, Shah OA, Cebula A, Tucker K, Sochart D, Kader D, et al. Machine learning models to predict surgical case duration compared to current industry standards: scoping review. BJS Open. 2023;7(6):zrad113. doi: 10.1093/bjsopen/zrad113

17. Park RT, Stucky CH, Moser CH. Machine learning surgery duration predictions compared to traditional methods: a systematic review. Perioper Care Oper Room Manag. 2025;41:100581. doi: 10.1016/j.pcorm.2025.100581

18. Zhou J, Dexter F, Macario A, Lubarsky DA. Relying solely on historical surgical times to estimate accurately future surgical times is unlikely to reduce the average length of time cases finish late. J Clin Anesth. 1999;11(7):601–5. doi: 10.1016/s0952-8180(99)00110-5

19. Dexter F, Macario A. What is the relative frequency of uncommon ambulatory surgery procedures performed in the United States with an anesthesia provider? Anesth Analg. 2000;90(6):1343–7. doi: 10.1097/00000539-200006000-00015

20. Dexter F, Ledolter J, Tiwari V, Epstein RH. Value of a scheduled duration quantified in terms of equivalent numbers of historical cases. Anesth Analg. 2013;117(1):205–10. doi: 10.1213/ANE.0b013e318291d388

21. Dexter F, Epstein RH, Marian AA. Case duration prediction and estimating time remaining in ongoing cases. Br J Anaesth. 2022;128(5):751–5. doi: 10.1016/j.bja.2022.02.002

22. Weiskopf NG, Weng C. Methods and dimensions of electronic health record data quality assessment: enabling reuse for clinical research. J Am Med Inform Assoc. 2013;20(1):144–51. doi: 10.1136/amiajnl-2011-000681

23. Kahn MG, Callahan TJ, Barnard J, Bauck AE, Brown J, Davidson BN, et al. A harmonized data quality assessment terminology and framework for the secondary use of electronic health record data. EGEMS (Wash DC). 2016;4(1):1244. doi: 10.13063/2327-9214.1244

24. Machado JP, Martins M, Leite IC. Quality of hospital databases in Brazil: some elements. Rev Bras Epidemiol. 2016;19(3):567–81. doi: 10.1590/1980-5497201600030008

25. Dexter F, Traub RD, Fleisher LA, Rock P. What sample sizes are required for pooling surgical case durations among facilities to decrease the incidence of procedures with little historical data? Anesthesiology. 2002;96(5):1230–6. doi: 10.1097/00000542-200205000-00028

26. Gañan-Cardenas E, Jiménez JC, Pemberthy-R JI. Bayesian hierarchical modeling of operating room times for surgeries with few or no historic data. J Clin Monit Comput. 2022;36(3):687–702. doi: 10.1007/s10877-021-00696-y

27. Dexter F, Dexter EU, Ledolter J. Influence of procedure classification on process variability and parameter uncertainty of surgical case durations. Anesth Analg. 2010;110(4):1155–63. doi: 10.1213/ANE.0b013e3181d3e79d

28. van Oostrum JM, Parlevliet T, Wagelmans APM, Kazemier G. A method for clustering surgical cases to allow master surgical scheduling. INFOR Inf Syst Oper Res. 2011;49(4):254–60. doi: 10.3138/infor.49.4.254

29. von Elm E, Altman DG, Egger M, Pocock SJ, Gøtzsche PC, Vandenbroucke JP. The Strengthening the Reporting of Observational Studies in Epidemiology (STROBE) statement: guidelines for reporting observational studies. Lancet. 2007;370(9596):1453–7. doi: 10.1016/S0140-6736(07)61602-X

30. Benchimol EI, Smeeth L, Guttmann A, Harron K, Moher D, Petersen I, et al. The REporting of studies Conducted using Observational Routinely-collected health Data (RECORD) statement. PLoS Med. 2015;12(10):e1001885. doi: 10.1371/journal.pmed.1001885

31. Lloyd SP. Least squares quantization in PCM. IEEE Trans Inf Theory. 1982;28(2):129–37. doi: 10.1109/TIT.1982.1056489

32. Arthur D, Vassilvitskii S. k-means++: the advantages of careful seeding. In: Proceedings of the Eighteenth Annual ACM-SIAM Symposium on Discrete Algorithms; 2007. Philadelphia: Society for Industrial and Applied Mathematics; 2007. p. 1027–35.

33. Pedregosa F, Varoquaux G, Gramfort A, Michel V, Thirion B, Grisel O, et al. Scikit-learn: machine learning in Python. J Mach Learn Res. 2011;12:2825–30.

34. Field CA, Welsh AH. Bootstrapping clustered data. J R Stat Soc Series B Stat Methodol. 2007;69(3):369–90. doi: 10.1111/j.1467-9868.2007.00593.x

35. Hennig C. Cluster-wise assessment of cluster stability. Comput Stat Data Anal. 2007;52(1):258–71. doi: 10.1016/j.csda.2006.11.025

36. Hubert L, Arabie P. Comparing partitions. J Classif. 1985;2(1):193–218. doi: 10.1007/BF01908075

37. Loo T, Hilger N, Collins E, Uralkan M. Effect of a human-in-the-loop AI tool on surgical case scheduling, operational efficiency, and case volume. Perioper Care Oper Room Manag. 2026;44:100691. doi: 10.1016/j.pcorm.2026.100691

38. Korzhenevich G, Zander A. Leveraging the potential of the German operating room benchmarking initiative for planning: A ready-to-use surgical process data set. Health Care Manag Sci. 2024;27:328–51. doi: 10.1007/s10729-024-09672-9

39. Olivares M, Terwiesch C, Cassorla L. Structural estimation of the newsvendor model: an application to reserving operating room time. Manage Sci. 2008;54(1):41–55. doi: 10.1287/mnsc.1070.0756

40. Wang Z, Dexter F. More accurate, unbiased predictions of operating room times increase labor productivity with the same staff scheduling provided allocated hours are increased. Perioper Care Oper Room Manag. 2022;29:100286. doi: 10.1016/j.pcorm.2022.100286

41. Kougias P, Tiwari V, Berger DH. Use of simulation to assess a statistically driven surgical scheduling system. J Surg Res. 2016;201(2):306–12. doi: 10.1016/j.jss.2015.10.043

42. Stucky CH, Kabo FW, De Jong MJ, House SL, Moser CH. Surgical control time estimation variability: implications for medical systems and the future integration of AI and ML models. Perioper Care Oper Room Manag. 2024;37:100432. doi: 10.1016/j.pcorm.2024.100432

43. COVIDSurg Collaborative. Elective surgery cancellations due to the COVID-19 pandemic: global predictive modelling to inform surgical recovery plans. Br J Surg. 2020;107(11):1440–9. doi: 10.1002/bjs.11746

44. Vinden C, Malthaner R, McGee J, McClure JA, Winick-Ng J, Liu K, et al. Teaching surgery takes time: the impact of surgical education on time in the operating room. Can J Surg. 2016;59(2):87–92. doi: 10.1503/cjs.017515

