## Supplementary material for "How large is the error when surgical case duration is estimated from the history of the same type of procedure?": S1 Checklist (STROBE and RECORD)

**S1 Checklist. STROBE and RECORD item correspondence**

Correspondence between the items of the STROBE and RECORD statements and the sections of the manuscript, adapted to the retrospective design of temporal evaluation with routinely collected records. The right-hand column indicates where each topic is reported and, where applicable, the information that is not available. Item labels are abbreviated; the official wording belongs to the original statements.

**STROBE**

| **Item** | **Topic** | **Location in the manuscript** |
| --- | --- | --- |
| 1 | Title and abstract | Title and Abstract: routine records, university hospital, development and test periods, main outcome and results; retrospective design stated in the Abstract (Methods) and in Methods (“Design, setting and ethics”). |
| 2 | Background | Introduction, paragraphs 1 to 6: operational problem, literature on duration estimation, known limits of historical data and gap in the temporal evaluation with routine records. |
| 3 | Objectives | Introduction, last paragraph: main and secondary objectives. No protocol was registered before the analysis. |
| 4 | Study design | Methods (“Design, setting and ethics”) and Fig 1B: retrospective study with temporal separation between development and test periods. |
| 5 | Setting | Methods (“Design, setting and ethics”): tertiary university hospital in Curitiba, Paraná, Brazil; development, internal validation and test periods. Number of beds and proportion of publicly funded care not reported. |
| 6 | Participants | Methods (“Data source and variables” and “Case selection”), Fig 1A: unit of analysis and case selection and exclusion criteria. |
| 7 | Variables | Methods (“Data source and variables”) and Table 1 (fields and operational definitions); Methods (“Reference durations compared”) and Table 2 (references compared); Methods (“Error measures”); S1 Appendix, Section S1.7 (fields of the extract). |
| 8 | Data sources and measurement | Table 1, Methods (“Data source and variables”) and S1 Appendix: duration recorded in a dedicated field of the system, not checked against time stamps; ICU indicator as the filling of a field; patient key not validated by the institution. |
| 9 | Bias | Methods (“Case selection”) and Discussion (“Data quality” and “Strengths and limitations”): losses due to missing specialty and duration, comparison with the excluded cases (Table 3) and analyses that mitigate selection bias; the bias is not removed. |
| 10 | Study size | Results (“Cases analysed”): all cases available after the selection criteria (7,854 in development and 4,767 in test); no prospective sample size calculation. |
| 11 | Quantitative variables | Methods (“Reference durations compared” and “Error measures”), Eqs (1) to (5) and S1 Appendix: standardization, clustering, median references, shrinkage and decomposition of the error. |
| 12 | Statistical methods | Methods (“Statistical analysis” and “Repeatability, stability and sensitivity”): patient-level paired resampling (2,000 replicates), by room-day and, as sensitivity, by surgeon; records without specialty or duration excluded; secondary contrasts exploratory and not adjusted for multiplicity; descriptive ±1 min margin defined after the analysis; sensitivity analyses. |
| 13 | Participants (flow) | Results (“Cases analysed”) and Fig 1A: numbers at each selection step; 84 identical records removed as system duplicates. |
| 14 | Descriptive data | Results (“Cases analysed”) and Table 3: characteristics of the development and test periods and of the cases excluded for lack of specialty; S4 Table (coded specialties). |
| 15 | Outcome data | Results (“Error of the references in 2022”), Table 4 and S1 Table: errors in the estimate of duration; these are not observed operational outcomes. |
| 16 | Main results | Results (“Error of the references in 2022” to “Specialty groups”), Fig 2 and Tables 4 to 7: differences in mean absolute error with 95% confidence intervals. |
| 17 | Other analyses | Results (“Error by historical volume of the procedure type” to “Sensitivity analyses”), Tables 5 and 6, S2, S3, S5, S6, S7 and S8 Tables and S2 Appendix: historical volume, schedule type, room-day, number of groups, development windows, exclusion of April and May 2022, resampling by surgeon, quantiles and error distribution. |
| 18 | Key results | Discussion (“Main findings”) and Conclusions. |
| 19 | Limitations | Discussion (“Strengths and limitations”) and S2 Appendix: single hospital, pandemic period, number of groups chosen after the test, definition of the duration, patient key, dependence by surgeon and absence of the booked duration. |
| 20 | Interpretation | Discussion (“Comparison with the literature” to “Implications for surgical scheduling”): comparison with the literature and distinction between estimation error and operational effect, which was not evaluated. |
| 21 | Generalisability | Discussion (“Implications for surgical scheduling” and “Strengths and limitations”): condition of use at booking (procedure code available at the time of booking) and absence of external validation. |
| 22 | Funding | Funding statement in the submission form: this research did not receive any specific grant. |

**RECORD**

| **Item** | **Topic** | **Location in the manuscript** |
| --- | --- | --- |
| 1.1 | Type of data | Abstract and Methods (“Design, setting and ethics” and “Data source and variables”): routinely collected records of the hospital information system. |
| 1.2 | Region and time frame | Methods (“Design, setting and ethics”): Curitiba, Paraná, Brazil; July 2020 to December 2022. |
| 1.3 | Linkage | Not applicable: no linkage between databases. |
| 6.1 | Selection codes and algorithms | Methods (“Data source and variables” and “Case selection”), Table 1 and S1 Appendix, Sections S1.1 and S1.7: selection by the status, specialty and duration fields. |
| 6.2 | Validation of the selection | No external validation of the fields; limitations stated in Discussion (“Data quality” and “Strengths and limitations”). |
| 6.3 | Linked flow | Results (“Cases analysed”) and Fig 1A. |
| 7.1 | Codes and algorithms for variables | Table 1 and S1 Appendix, Section S1.7; the map between identified specialties and codes remains restricted. |
| 12.1 | Access to the database | Data availability statement: restricted access, subject to institutional authorization. |
| 12.2 | Data cleaning | Methods (“Data source and variables”) and S1 Appendix: identical duplicates removed and exclusion criteria. |
| 12.3 | Record linkage | Not applicable: no record linkage between databases. Patient-level resampling is not linkage. |
| 13.1 | Final population | Results (“Cases analysed”), Fig 1A and Table 3. |
| 19.1 | Limitations of the records | Discussion (“Data quality” and “Strengths and limitations”): specialty as an attribute of the surgeon's registration, missing durations concentrated in April and May 2022, ICU indicator and patient key. |
| 22.1 | Accessible materials | Supporting information (S1 Code, S1–S8 Tables, S1 and S2 Appendices) and Data availability statement; the aggregates do not allow individual reproduction. |

**Sources and scope**

STROBE: von Elm et al. (2007), https://doi.org/10.1016/S0140-6736(07)61602-X. RECORD: Benchimol et al. (2015), https://doi.org/10.1371/journal.pmed.1001885. The correspondence was organized from the topics of the checklists, with a directed reading of the RECORD text, especially selection, cleaning, access and linkage.
