## Supplementary material for "How large is the error when surgical case duration is estimated from the history of the same type of procedure?": S1 Appendix

**S1 Appendix. Data extract fields, parameters, implementation of the method and numerical examples**

This appendix accompanies the manuscript “How large is the error when surgical case duration is estimated from the history of the same type of procedure?”. The main rule is formalized in Methods (“Reference durations compared”) of the manuscript (Eqs 1 and 2). The specialty clustering used by the secondary rules is listed in Section S1.11 and in S1 Code (algoritmo1_artigo.py). The formulas below describe the implementation that produced the main results (v18_analises.py), run in full on the data prepared on 18 October 2026, with five groups as the reference configuration and seven as an exploratory comparison. The choice of five groups was made after the 2022 test results were examined (Methods (“Reference durations compared”) of the manuscript). The hierarchical rule, with the procedure-type references, was run on 19 October 2026 by v20_cascata.py, which reuses the same selection and the same predictions, and is described in Section S1.8. The complementary analyses (procedure × surgeon pair, shrinkage, historical volume, quantiles, exclusion of April and May 2022 and resampling by surgeon) were run by v25_analises.py and are described in Section S1.10. Section S1.13 gives numerical examples of the formulas of the manuscript.

**Note.** The main rule of the manuscript is the median of the procedure type, with the overall median when the procedure type has no history. It does not use specialty groups, and its only parameter, m = 1, was set in internal validation. The hierarchical rule (procedure type, group, overall median) is secondary. The two rules differ by +0.06 min in the 2022 test period (95% CI −0.13 to +0.26). The sections of this appendix that describe the hierarchical rule remain valid; the analyses repeated with the main rule are in Section S1.12 and in S3 Table.

**S1.1 Inputs and parameters**

Each selected case provides a specialty, a positive duration t in minutes and an indicator u of whether the ICU referral time was filled in. Before selection, records identical in all fields of the extract are reduced to one occurrence (84 records removed). Selection keeps the booking status recorded as performed, non-missing specialty and duration, and duration in the interval (0, 1,000]. The case date is taken from DT_INICIO; missing or unreadable values receive DT_AGENDAMENTO. The legacy names of the measures in the code (atraso and sobra, for underestimation and overestimation) were kept to preserve traceability with earlier versions.

The code compares dates with the upper limits 2021-12-31 and 2022-12-31, interpreted at midnight. The cases of the development period (7,854) and of the test period (4,767) add up to the analytic set (12,621); no record was lost in the split between development and test.

**Table A1. Parameters applied.**

| **Parameter** | **Value applied** | **Interpretation and scope** |
| --- | --- | --- |
| Development period | July 2020 to December 2021 | Only source of attributes, centroids and reference durations |
| Test period | 2022 | Fixed predictions; no refitting to compute the errors |
| Number of groups | 5 | Main configuration, set after the 2022 test results were examined; seven groups as comparison; in internal validation, four to ten groups had similar errors (S5 Table) |
| Minimum number of cases | 30 | Operational rule to enter the fit; sensitivity with 20 and 50 |
| Duration limit | 1,000 min | Filter of extreme values; partition sensitivity with 600 min and without limit |
| Initialization | k-means++ | scikit-learn implementation |
| Number of initializations | 1,000 | Selection of the run with the lowest inertia among those run |
| Main seed | 42 | Fixes the generator used by the fit, without ensuring identity across library versions |
| Optimizer | Lloyd | Up to 300 iterations and tolerance 10⁻⁴, scikit-learn 1.8.0 defaults, made explicit in the implementation |
| Standardization | Mean and population standard deviation | Fitting specialties only; same weight for each specialty |
| Stability | 500 patient-level replicates | 200 initializations per replicate; replicate seed b = 0 to 499; sampling generator 2026 |
| Error intervals | 2,000 patient-level paired replicates | Generator 4242; 2.5th and 97.5th percentiles; fixed predictions |
| Jaccard reference | 0.75 | Interpretive criterion adopted; does not certify clinical validity |
| Minimum for the procedure × surgeon pair | 5 | Chosen in internal validation among 1, 2, 3, 5, 10, 20 and 30 (Section S1.10; S2 Table) |
| Shrinkage weight (λ) | 1 | Chosen in internal validation among 0, 1, 2, 5, 10, 20, 50 and 100 (Section S1.10; S2 Table) |
| Intervals by surgeon | 2,000 surgeon-level replicates | Generator 4244; fixed predictions; 49 surgeons in the test period |

**S1.2 Clustering formulas**

Let P be the set of development cases and Pₑ its subset of specialty e. Let F be the set of specialties with nₑ ≥ 30. Each formula below corresponds to the functions formar_modelo and estimar_duracao of the implementation (Section S1.11).

**Table A2. Clustering formulas.**

| **Equation** | **Definition** | **Computation** |
| --- | --- | --- |
| A1 | Volume and attributes of the specialty | nₑ = number of cases in Pₑ; dₑ = median of tᵢ in Pₑ; qₑ = (sum of uᵢ in Pₑ) / nₑ |
| A2 | Standardization | xₑ = (dₑ, qₑ); μⱼ = mean of xₑⱼ in F; σⱼ = square root of the mean of (xₑⱼ − μⱼ)² in F; zₑⱼ = (xₑⱼ − μⱼ) / σⱼ |
| A3 | Minimized inertia | J = sum, for e in F, of ‖zₑ − c_g(e)‖²; c is the centroid assigned by k-means |
| A4 | Assignment of a specialty with little history | g(e) = index of the centroid c that minimizes ‖zₑ − c‖², using μ and σ of Eq A2 |
| A5 | Reference durations | T_b = median of tᵢ over all cases whose group is b; T⁰ = median of tᵢ in P |
| A6 | Prediction in the test period (groups only) | t̂ᵢ = T_b if the specialty has a known group b; t̂ᵢ = T⁰ otherwise |

The medians in Eqs A1 and A5 are computed over individual durations: with an even number of values, the mean of the two central values is used. T_b is neither the mean of the specialty medians nor the median of those medians. The proportion qₑ uses the cases of the specialty itself, not the unweighted mean of the proportions of the specialties of the group. The descriptive ICU proportion of a group uses all cases of that group.

Attributes are not rounded before the main fit. The division in Eq A2 uses the number of fitting specialties, not that number minus one, and does not weight by case volume. Specialties with fewer than 30 cases do not change μ, σ or the centroids. The algorithm minimizes J among the solutions found, without demonstrating a global minimum.

The letters (A to E with five groups; A to G with seven) are assigned by decreasing volume of the fitting specialties, before the assignment of the specialties with little history. Ties in volume follow the order produced by pandas sorting; no clinical tie-breaking criterion is declared. Exact ties in distance in the later assignment use the first centroid index returned by argmin. The specialties are ordered by their original identifier; public codes should not be read as a clinical order.

The function formar_modelo stops for missing or non-finite inputs, a non-binary indicator, an insufficient number of specialties or an attribute with zero variance. The analysis function (ajustar, in v18_analises.py) does not have these checks; the two are equivalent in the valid cases tested.

**S1.3 ICU record and descriptive classification**

In the analysis, uᵢ = 1 when ENCAMINHAMENTO_UTI is not missing and uᵢ = 0 when it is missing. The field records the time at which the patient was referred to the ICU, as reported by the authors from the hospital system. All filled values have a time format (hh:mm:ss). In the analytic set, 1,312 cases (10.4%) have the field filled in; among them, 15.2% also have a time of call to the inpatient ward, against 73.0% of the cases without the field, which is the expected pattern for a referral to the ICU.

With median duration as the only attribute (script v18_sem_uti_analises.py), the groups change and the mean absolute error of five groups in the test period goes from 73.2 to 74.9 min; the difference from seven groups is no longer distinguishable (95% interval −0.23 to 0.03 min). These are sensitivity results and do not change the main configuration.

The descriptive profile of the groups is computed after rounding their ICU percentage to one decimal. The rounded percentage is divided by 100 and classified with right-closed intervals: low if q ≤ 0.15; moderate if 0.15 < q ≤ 0.40; high if q > 0.40, for q between zero and one. Thus, 15.0% belongs to the low class and 40.0% to the moderate class. Rounding may change the classification near the cut-offs. These cut-offs are neither fitting criteria nor duration predictors.

**S1.4 Errors and intervals in the temporal test**

Let tᵢ be the observed duration and t̂ᵢ the predicted reference for test case i. The legacy names atraso and sobra in the files are computational identifiers; they do not denote observed delay or idle time.

**Table A3. Error measures.**

| **Equation** | **Definition** | **Computation** |
| --- | --- | --- |
| A7 | Underestimation and overestimation | aᵢ = max(tᵢ − t̂ᵢ, 0); sᵢ = max(t̂ᵢ − tᵢ, 0) |
| A8 | Means per case | A = sum(aᵢ)/N; S = sum(sᵢ)/N; MAE = sum(aᵢ + sᵢ)/N = A + S |
| A9 | Frequency and sum | P₃₀ = 100 × number of cases with aᵢ > 30 / N; H = sum(aᵢ)/60 |
| A10 | Difference and interval | Δ = measure of the first reference minus measure of the comparator; 95% CI = 2.5th and 97.5th percentiles of the resampled differences |
| A11 | Rounding rule (sensitivity) | rounded t̂ᵢ = 30 × ceiling(t̂ᵢ / 30) |

The denominator N in Eqs A8 and A9 includes all test cases, not only those with a positive error. Eq A11 rounds up, not to the nearest multiple. Percentiles use the default NumPy interpolation. No analytic standard error or normal interval is computed.

In the resampling of the test period, as many patient keys as exist in the test set are drawn with replacement. All cases of a drawn key are kept at each occurrence, and the same sample evaluates all comparators. Predictions are not refitted. The number of cases in each replicate may vary when patients have different volumes, so the interval for the sum in hours does not correspond to a sample with a fixed number of cases.

Patient-level clustering uses the field NOME_PACIENTE, which contains numeric codes in the extract analysed. There are no missing keys in the 12,621 cases of the analytic set. The correspondence between each code and a patient was not validated by the institution; if it is incorrect, the intervals may be affected. The name of the field does not establish that the codes were derived from names. The original groupby excludes missing keys by default.

The main point results are saved with two decimals. The complementary analyses (V25_analises.json and V27_analises.json) save four decimals, which avoids ambiguity in rounding the interval limits. The sum of components that were already rounded may differ from the rounded total computed before rounding. Differences in hours come from the computed error totals and should not be reconstructed by multiplying rounded means.

**S1.5 Checks of the partition**

For groups C and D, the Jaccard coefficient is |C ∩ D| / |C ∪ D|. In each replicate, each reference group is compared with the group of highest Jaccard, without requiring a one-to-one correspondence. The domain is the intersection of the original fitting specialties with the specialties present in the replicate. If a reference group is not represented, its value is missing and is disregarded in the mean.

The code rounds the mean Jaccard to three decimals before classifying the group at the 0.75 threshold. Letter identity between runs is not used to measure agreement. The temporal results with 13 common specialties are descriptive and do not constitute external validation.

The adjusted Rand index uses the contingency table of the two partitions. If nᵢⱼ are the cell counts, aᵢ and bⱼ the margins and n the common total, define C(x,2) = x(x−1)/2. Then ARI = [sum C(nᵢⱼ,2) − sum C(aᵢ,2) × sum C(bⱼ,2)/C(n,2)] / [0.5 × (sum C(aᵢ,2) + sum C(bⱼ,2)) − sum C(aᵢ,2) × sum C(bⱼ,2)/C(n,2)]. The implementation is adjusted_rand_score of scikit-learn, including its conventions for degenerate partitions.

Repeatability uses the frequency of inertias not greater than the reference inertia plus 10⁻⁹. The reference is obtained with 5,000 initializations and seed 42, which is not a proof of a global optimum. The sensitivity results of the partition are not sensitivity results for all errors or for all specialties assigned after the fit.

**S1.6 Correspondence with the code and reproduction**

The public table of specialties (S4 Table) has rounded proportions. It allows the aggregate composition to be checked but not the group medians to be recomputed or patients to be resampled. The code of the method was compared with the analysis functions on artificial data (equivalence of groups, centroids, medians and predictions) in two library environments; these tests do not certify the selection, the bootstrap or the individual results of the study.

The aggregate results (V18_resultados.json) were generated in Python 3.11.15, NumPy 2.4.4, pandas 3.0.2 and scikit-learn 1.8.0, recorded in requirements_resultados.txt. The earlier synthetic tests were run in Python 3.9.6, NumPy 2.0.2, pandas 2.3.3 and scikit-learn 1.6.1, which is not the environment of the results. A rerun in Python 3.10.12, NumPy 2.2.6, pandas 2.3.3 and scikit-learn 1.7.2 passed the same 50 tests and reproduced the temporal sensitivity scenarios. The complementary analyses of v25_analises.py and v27_analises.py were run in Python 3.10.12, NumPy 2.2.6, pandas 2.3.3 and scikit-learn 1.7.2; in this environment, the mean absolute errors and confidence intervals of the main references were reproduced without difference. The historical mean of the procedure type (reserva_simulada.py) was computed in Python 3.9.6, NumPy 2.0.2, pandas 2.3.3 and scikit-learn 1.6.1.

S1 Code keeps the analysis code and the aggregate results. Running v18_analises.py in full requires the prepared data and authorized access, and generates a map of identified specialties that must remain restricted. This map and the individual records are not part of the package. The figures can be rebuilt from the aggregates without individual data.

**Table A4. Correspondence between the analysis code and the code of the method.**

| **Element** | **Analysis code (v18_analises.py)** | **Code of the method (algoritmo1_artigo.py)** |
| --- | --- | --- |
| Removal of identical duplicate records | Section 1, duplicated | Before the call (selection) |
| Summaries by specialty, standardization, fit, naming and assignment | atributos, ajustar | formar_modelo |
| Group and overall references | Section 5, gm and bm | formar_modelo (keys T and T0) |
| Application of the fixed references | Section 5, dictionary prev | estimar_duracao |
| Errors, resampling, internal validation and sensitivity | medidas, sections 4 to 6c | Kept in the analysis script |
| Hierarchical rule: procedure-type references, choice of m, schedule type, room-day and cases without specialty | v20_cascata.py | formar_modelo (key P) and estimar_duracao with p |
| Complementary analyses: procedure × surgeon, shrinkage, historical volume, quantiles, without April and May, resampling by surgeon | v25_analises.py | Kept in the analysis script |

**S1.7 Fields of the extract and complementary indicators**

The table below links each column used by the method and by the analyses to the corresponding field of the hospital information system extract. The names are those of the extract used; another installation of the same system may use different names for the same content. Before selection, rows identical in all 34 fields of the extract are reduced to one occurrence.

**Table A5. Fields of the extract.**

| **Column in the code** | **Field in the extract** | **Content** | **Use** |
| --- | --- | --- | --- |
| (selection) | DS_STATUS_CIRURGIA | Booking status | Keep performed cases only |
| data | DT_INICIO; DT_AGENDAMENTO when missing | Case date | Window and split between development and test |
| esp | DS_AREA_ATUACAO | Registered practice area of the surgeon | Clustering unit, published as codes E01 to E21 |
| dur | NR_MIN_DURACAO_REAL | Actual duration of the procedure, in minutes | Attribute dₑ, references and errors |
| uti | ENCAMINHAMENTO_UTI | Time of referral to the ICU | 1 if filled in, 0 if missing |
| paciente | NOME_PACIENTE | Numeric patient key in the extract; institutional correspondence not validated | Resampling key only |
| (check) | NR_CIRURGIA | Case number | Check of repetitions only |
| (check) | CHAMADA_UI | Time of call to the inpatient ward | Check of the coherence of the ICU field only |
| proc | CD_PROCEDIMENTO_PRINC | Code of the principal procedure | Procedure-type reference |
| agenda | DS_CLASSIF_AGENDA | Schedule type | Results by schedule type |
| sala | SALA | Operating room | Room-day sum |
| cir | NM_CIRURGIAO | Surgeon recorded for the case | Replaced by an integer code in the script itself; procedure × surgeon reference and resampling by surgeon |

The indicators of S1 Table use the signed error tᵢ − t̂ᵢ and the absolute error |tᵢ − t̂ᵢ| in the 4,767 test cases: median and 90th percentile of the absolute error; proportion of cases with absolute error up to 15 and up to 30 min; proportion underestimated and overestimated by more than 30 min; mean bias, the mean of tᵢ − t̂ᵢ (positive values indicate underestimation); and the sums, in hours, of underestimation and overestimation. The intervals use the same 2,000 patient-level paired replicates and the same generator (4242) as Table 4 and Fig 2, with fixed predictions. The script v19_indicadores.py reuses the selection, clustering and predictions of v18_analises.py. Up to v31, the bias in this table was computed as estimated minus observed duration; from v32 it follows the definition of the Methods and of S8 Table.

**S1.8 Hierarchical rule: procedure-type references**

Let Hₚ be the set of development cases of procedure type p and nₚ its size. The procedure-type reference is Pₚ = median of tᵢ in Hₚ, defined only when nₚ ≥ m. The estimate of the hierarchical rule for a case with specialty e and procedure type p is t̂ = Pₚ when Pₚ is defined; T_g(e) when e has a group; T⁰ otherwise. The procedure-type reference uses the same development cases used to form the groups, that is, only cases with a recorded specialty.

The minimum m was chosen among 1, 2, 3, 5, 10, 20 and 30 in internal validation (fit on July 2020 to June 2021, evaluation on July to December 2021), by the lowest mean absolute error rounded to two decimals and, in a tie, by the smallest value (S2 Table). The groups of the internal validation were formed with the same procedure used in the full development period. The chosen value, m = 1, was then fixed for the 2022 test period.

In the test period, 4,499 cases (94.4%) received Pₚ, 264 received T_g(e) and 4 received T⁰. The main rule replaces T_g(e) by T⁰ and therefore measures the contribution of the groups within the hierarchical rule.

For the room-day sum, for each combination of room and date of 2022, the estimates and the observed durations of the cases of the analytic set are summed; the error is the absolute value of the difference between the sums, and the relative error divides this value by the observed sum. The intervals of the room-day sum resample the 1,852 room-days (2,000 replicates, generator 4243). For the cases without a recorded specialty, the analysis used the cases performed in 2022 with positive duration up to 1,000 min and missing specialty, estimated by Pₚ when defined and by T⁰ otherwise.

**S1.9 Exploratory temporal sensitivity**

Sensitivity to the development window was examined in additional exploratory analyses. The parameters were kept at k = 5, a minimum of 30 cases per specialty, 1,000 initializations, seed 42 and m = 1. The 2022 test was repeated with development in January to December 2021 and in July to December 2021, in addition to the original window. Six-month windows were also compared: July to December 2020 for development and January to June 2021 for test; July to December 2021 for development and January to June 2022 for test. The differences were accompanied by percentile 95% intervals from 2,000 patient-level paired resamples, fixed predictions and seed 20261029; these subsets do not isolate a causal effect of the pandemic (S7 Table).

S7 Table presents the windows, the errors of each reference, the incremental contribution of the groups within the hierarchical rule and the differences between development windows for the same 2022 test period. It also gathers the aggregate data quality records used to interpret the temporal coverage. Cells without a comparison with the original window indicate that there is no common test for that difference. The quality counts and the monthly ICU series of S7 Table are generated by qualidade_registros.py, which saves aggregates only.

The additional temporal sensitivity was run in Python 3.9.6, NumPy 2.0.2, pandas 2.3.3 and scikit-learn 1.6.1. In this environment, the original window reproduced the main mean absolute errors. The development window of July to December 2021 coincides with the evaluation period of the internal validation that chose m; this scenario is therefore not independent of the choice of m.

**S1.10 Complementary analyses**

**Procedure × surgeon reference.** Let Hₚ,c be the set of development cases with procedure type p and surgeon c, and nₚ,c its size. The estimate is the median of tᵢ in Hₚ,c when nₚ,c ≥ m_c; otherwise, it is the estimate of the hierarchical rule. The minimum m_c was chosen in internal validation among 1, 2, 3, 5, 10, 20 and 30, by the lowest mean absolute error rounded to two decimals and, in a tie, by the smallest value. The internal validation errors were 1: 51.61; 2: 50.53; 3: 49.59; 5: 49.23; 10: 49.53; 20: 49.47; 30: 49.49 min, against 49.91 min for the hierarchical rule; m_c = 5 was chosen (S2 Table). In the 2022 test period, the pair reached the minimum in 2,923 of the 4,767 cases (61.3%).

**Shrinkage.** For a case with procedure type p and specialty e, the estimate is P̃ₚ,ₑ = (nₚPₚ + λT_g(e))/(nₚ + λ), where nₚ is the number of development cases of the procedure type, Pₚ its median and T_g(e) the median of the specialty group (Eq 5 of the manuscript); without history of the procedure type (nₚ = 0), the estimate is T_g(e) and, without group, T⁰. With λ = 0, the formula reproduces the hierarchical rule with m = 1. The value of λ was chosen in internal validation among 0, 1, 2, 5, 10, 20, 50 and 100 by the same criterion; the mean absolute errors were 0: 49.91; 1: 49.78; 2: 49.95; 5: 50.50; 10: 51.32; 20: 52.50; 50: 54.35; 100: 55.89 min; λ = 1 was chosen (S2 Table).

**Historical volume.** Test cases were classified by the number nₚ of development cases of their procedure type (0, 1, 2 to 4, 5 to 19 and 20 or more), and the mean absolute error of each reference was computed in each band (Table 5 of the manuscript and S3 Table).

**Quantiles.** The median of the procedure type, of the group and of all cases was replaced by the 0.6, 0.7 and 0.8 quantiles of the same durations, with linear interpolation (pandas default) and the same order of consultation (S6 Table).

**Exclusion of April and May 2022.** The 389 test cases of these months were removed without recomputing the references, and the errors and intervals were recomputed in the remaining 4,378 cases, with the same patient-level resampling.

**Resampling by surgeon.** In each of 2,000 replicates (generator 4244), as many surgeons as exist in the test period (49) were drawn with replacement, keeping all cases of each drawn surgeon. Predictions were not refitted. The surgeon identifier was converted into an integer code in the script itself and is not saved in the results.

**S1.11 Implementation in Python**

The listing below reproduces algoritmo1_artigo.py, included in S1 Code (comments in Portuguese, as in the original file). The function formar_modelo receives the development cases and returns the groups and the group, procedure-type and overall references; the function estimar_duracao applies these fixed references to a case, in the order procedure type, group and overall median. With the key P computed with m = 1 and without the group step, the same function returns the main rule.

```
import numpy as np
import pandas as pd
from sklearn.cluster import KMeans


def formar_modelo(D, k=5, n_min=30, R=1000, s=42, m=1):
    # D: cirurgias de formacao; colunas esp, proc, dur e uti.
    colunas = ["esp", "proc", "dur", "uti"]
    if not set(colunas).issubset(D.columns):
        raise ValueError("Faltam colunas: esp, proc, dur ou uti.")
    if D.empty or D[colunas].isna().any().any():
        raise ValueError("Entrada vazia ou incompleta.")
    if not np.isfinite(D.dur).all() or (D.dur <= 0).any():
        raise ValueError("Duracoes devem ser positivas e finitas.")
    if not D.uti.isin([0, 1]).all():
        raise ValueError("uti deve conter somente 0 ou 1.")
    if not 1 <= k <= 10 or n_min < 1 or m < 1:
        raise ValueError("Use 1 a 10 grupos, n_min e m positivos.")

    # Nivel 1: grupos de especialidades.
    A = D.groupby("esp", sort=True).agg(
        n=("dur", "size"), d=("dur", "median"), u=("uti", "mean")
    )
    F = A[A.n >= n_min]
    if len(F) < k:
        raise ValueError("Especialidades insuficientes para k.")
    mu = F[["d", "u"]].mean()
    sigma = F[["d", "u"]].std(ddof=0)
    if (sigma == 0).any():
        raise ValueError("Atributo sem variabilidade.")
    Z = ((F[["d", "u"]] - mu) / sigma).values
    km = KMeans(
        n_clusters=k, init="k-means++", n_init=R,
        random_state=s, algorithm="lloyd", max_iter=300,
        tol=1e-4,
    ).fit(Z)

    # Nomear os grupos antes de atribuir especialidades pequenas.
    rotulos = pd.Series(km.labels_, index=F.index)
    volumes = F.n.groupby(rotulos).sum().sort_values(ascending=False)
    letras = {c: "ABCDEFGHIJ"[i] for i, c in enumerate(volumes.index)}
    g = rotulos.map(letras)
    for e in A.index.difference(F.index):
        z = ((A.loc[e, ["d", "u"]] - mu) / sigma).values
        distancias = ((km.cluster_centers_ - z) ** 2).sum(axis=1)
        g[e] = letras[int(np.argmin(distancias))]

    # Medianas das cirurgias individuais, nao das especialidades.
    grupos = D.esp.map(g)
    T = D.assign(grupo=grupos).groupby("grupo").dur.median()

    # Nivel 2: procedimentos com pelo menos m cirurgias.
    H = D.groupby("proc").dur.agg(["median", "size"])
    P = H.loc[H["size"] >= m, "median"]
    return {
        "g": g, "C": km.cluster_centers_, "mu": mu, "sigma": sigma,
        "T": T, "T0": float(D.dur.median()), "P": P,
    }


def estimar_duracao(e, M, p=None):
    # Modelo fixo: procedimento, depois grupo, depois mediana global.
    if p is not None and p in M["P"].index:
        return float(M["P"][p])
    if e in M["g"].index:
        return float(M["T"][M["g"][e]])
    return M["T0"]
```

**S1.12 Analyses with the main rule**

**Choice of m.** In internal validation (fit on July 2020 to June 2021; evaluation on July to December 2021), the MAE of the main rule was 50.32 min with m = 1, 50.49 with m = 2 and 50.79 with m = 3, increasing to 56.03 with m = 30. The minimum occurred at m = 1, without a tie. In the hierarchical rule, m = 1 and m = 2 tied (49.91 min) and the smaller value was adopted (S2 Table).

**Subsets.** The errors by schedule type, for the room-day sum, without inpatient and add-on cases and by band of historical volume were recomputed with the main rule by v27_analises.py. The script reuses the selection, clustering and predictions of v18_analises.py and the same resampling sequences: patient (generator 4242), room-day (4243) and surgeon (4244), with 2,000 replicates and fixed predictions. With these sequences, the published intervals of the hierarchical rule were reproduced without difference.

**Band with one historical case.** The 443 test cases whose procedure type had a single development case belong to 41 procedure types. One of them accounted for 343 cases (77.4% of the band), 147 of them inpatient and add-on cases. The decomposition was computed by v27_faixa_um_caso.py, with patient-level resampling (generator 4242).

**Environment.** These analyses were run in Python 3.10.12, with NumPy 2.2.6, pandas 2.3.3 and scikit-learn 1.7.2. The aggregate results are in V27_analises.json and V27_faixa_um_caso.json (S1 Code).

**S1.13 Numerical examples of the formulas**

*Unless indicated otherwise, the values in these examples are illustrative and do not correspond to cases of the study.*

**Main rule, Eqs (1) and (2).** Consider a procedure type p with nₚ = 8 development cases, with ordered durations of 72, 80, 86, 94, 98, 105, 121 and 168 min. Because nₚ is even, the median is the mean of the two central values: Pₚ = (94 + 98)/2 = 96 min. The overall development median is T⁰ = 135 min (value of the study, Table 3). With m = 1, a test case of this type receives t̂ⱼ = Pₚ = 96 min, because nₚ = 8 ≥ 1; a test case of a type absent from the development period (nₚ = 0) receives t̂ⱼ = T⁰ = 135 min. With m = 10, the first case would also receive 135 min, because 8 < 10. The 168-min case raises the mean of the type to 824/8 = 103.0 min but does not change the median.

**Standardization and inertia, Eq (3).** Suppose that, in the 16 specialties of F, d̄ = 138 min, s_d = 38 min, q̄ = 0.140 and s_q = 0.100. A specialty with dₑ = 200 min and qₑ = 0.082 has zₑ = ((200 − 138)/38; (0.082 − 0.140)/0.100) = (1.63; −0.58), that is, a median duration 1.63 standard deviations above the mean and an ICU proportion 0.58 standard deviations below. If the centroid of its group is c_g(e) = (1.40; −0.45), its share of the inertia is (1.63 − 1.40)² + (−0.58 + 0.45)² = 0.0529 + 0.0169 ≈ 0.070; J is the sum of these shares over the 16 specialties. A specialty with fewer than 30 cases and zₑ = (−0.90; 1.10), standardized with the same d̄, s_d, q̄ and s_q, lies at a squared distance of 0.15² + 0.75² = 0.585 from the centroid (−0.75; 1.85) and 0.60² + 1.80² = 3.600 from the centroid (−0.30; −0.70); it is assigned to the first, without the centroids being recomputed.

**Group median, Eq (4).** Consider a group b with two specialties: one with five cases of 60, 70, 85, 90 and 100 min (median 85 min) and another with three cases of 150, 170 and 190 min (median 170 min). The eight ordered durations give T_b = (90 + 100)/2 = 95 min. The mean of the two specialty medians would be 127.5 min, because it would give the same weight to both specialties despite the difference in volume. In Eq (4), each case has the same weight, and the specialty with the larger volume has more influence on the group reference.

**Shrinkage, Eq (5).** With λ = 1 and T_g(e) = 126 min (median of group A, Table 7): a procedure type with nₚ = 1 and Pₚ = 240 min receives P̃ₚ,ₑ = (1 × 240 + 1 × 126)/(1 + 1) = 183 min, halfway between the single case and the group; with nₚ = 4 and Pₚ = 96 min, P̃ₚ,ₑ = (4 × 96 + 126)/5 = 102 min; with nₚ = 40 and Pₚ = 96 min, P̃ₚ,ₑ = (40 × 96 + 126)/41 ≈ 96.7 min, practically the median of the type. With λ = 1, the group median weighs as one additional case in the history.

**Error measures (Methods (“Error measures”)).** For four test cases, the error is tⱼ − t̂ⱼ, and positive values indicate underestimation. Case j₁ is of the type in the first example; j₄ is of a type without history.

**Table A6. Worked example of the error measures.**

| **Case** | **History** | **tⱼ (min)** | **Main rule: t̂ⱼ** | **Main rule: error** | **Overall median: t̂ⱼ** | **Overall median: error** |
| --- | --- | --- | --- | --- | --- | --- |
| j₁ | Pₚ = 96 | 110 | 96 | +14 | 135 | −25 |
| j₂ | Pₚ = 210 | 235 | 210 | +25 | 135 | +100 |
| j₃ | Pₚ = 62 | 50 | 62 | −12 | 135 | −85 |
| j₄ | none | 180 | 135 | +45 | 135 | +45 |

With the main rule, MAE = (14 + 25 + 12 + 45)/4 = 24.0 min; mean underestimation = (14 + 25 + 0 + 45)/4 = 21.0 min; mean overestimation = (0 + 0 + 12 + 0)/4 = 3.0 min; and 21.0 + 3.0 = 24.0. One of the four cases (25%) was underestimated by more than 30 min (j₄). Cumulative underestimation is 14 + 25 + 45 = 84 min (1.4 h), and the median absolute error, with the ordered values 12, 14, 25 and 45, is (14 + 25)/2 = 19.5 min. With the overall median, MAE = (25 + 100 + 85 + 45)/4 = 63.75 min, with mean underestimation of 36.25 min, mean overestimation of 27.5 min, 50% of the cases underestimated by more than 30 min, cumulative underestimation of 145 min (2.4 h) and median absolute error of (45 + 85)/2 = 65.0 min. The paired difference in MAE is 24.0 − 63.75 = −39.75 min, and the relative reduction is 39.75/63.75 = 62.4%. In the study, the same computation gives (77.7 − 64.0)/77.7 = 17.6%, and the cumulative underestimation of the main rule equals 38.7 × 4,767/60 ≈ 3,075 h, consistent with the 3,074 h of Table 4, computed before rounding.

**Bias, RMSE and room-day sum.** In the four cases of the previous example, the bias of the main rule is (14 + 25 − 12 + 45)/4 = +18.0 min, and the root mean squared error is √((14² + 25² + 12² + 45²)/4) = √(2,990/4) ≈ 27.3 min, larger than the MAE (24.0 min) because the 45-min error weighs more when squared. If j₁ and j₃ took place in the same room on the same day, the observed sum is 110 + 50 = 160 min. The main rule estimates 96 + 62 = 158 min, with an aggregate error of |160 − 158| = 2 min, although the sum of the individual absolute errors is 26 min: the underestimation of j₁ offsets the overestimation of j₃. With the overall median, the estimated sum is 270 min and the aggregate error is 110 min.

**Paired resampling (Methods (“Statistical analysis”)).** In each of the 2,000 replicates, the patient keys of the test period are drawn with replacement; all cases of each drawn key enter the replicate, with the already computed estimates of both references, and the difference in MAE is computed. The limits of the 95% CI are the 2.5th and 97.5th percentiles of the 2,000 differences, around the 50th and the 1,950th ordered values.

**Jaccard coefficient (Methods (“Repeatability, stability and sensitivity”)).** The Jaccard coefficient between a group G and the most similar group G′ of a replicate is |G ∩ G′|/|G ∪ G′|. If G has six specialties and G′ has five, four of them in common, the coefficient is 4/(6 + 5 − 4) = 4/7 ≈ 0.57. A group that obtained 1.00 in 300 of the 500 replicates and 0.57 in the other 200 would have a mean Jaccard of (300 × 1.00 + 200 × 0.571)/500 ≈ 0.83 and would meet the 0.75 criterion.
