## Supplementary material for "How large is the error when surgical case duration is estimated from the history of the same type of procedure?": S2 Appendix

**S2 Appendix. Complementary checks and results**

The subsets below detail comparisons of the manuscript. Figs A and B use the references formed in the development period and the test cases of 2022.

**Note.** The main rule of the manuscript is the median of the procedure type, with the overall median when the procedure type has no history; it does not use groups, and its only parameter, m = 1, was set in internal validation. The hierarchical rule (procedure type, group, overall median) is secondary. The two rules differ by +0.06 min in the 2022 test period (95% CI −0.13 to +0.26). The sections of this appendix computed with the hierarchical rule remain valid; the analyses repeated with the main rule are in S1 Appendix (Section S1.12) and in S3 Table.

The ICU field contains the recorded time of referral to the intensive care unit. In the analytic set, among the cases with this time, 15% also had a time of call to the inpatient ward, against 73% of the others. The difference is consistent with different destinations but does not confirm the referral for each case. The indicator records whether the time was filled in. An empty field may indicate either no referral or a missing record.

**Indicators and unit of analysis**

Complementary indicators (median absolute error, 90th percentile of the absolute error, proportion of cases with error up to 15 and up to 30 min, overestimation above 30 min, sum of overestimation in hours and mean bias) were computed with the same resampling and are given in S1 Table.

The room-day sum compares the estimated with the observed durations of the eligible cases. The duration booked by the team was not available.

The measures compare the observed with the estimated duration. They do not measure start delay, overtime, idle time or recovered capacity. The 30-min threshold is descriptive and was not validated as a clinically relevant difference in this study.

**Configurations and performance by group**

In the exploratory comparison between two and ten groups, four and five groups had the lowest mean absolute errors in the 2022 test period, 72.96 and 73.18 min (S5 Table), with no detectable difference between the two configurations (95% interval of the difference from 0.07 min lower to 0.51 min higher for five groups). In internal validation within the development period, which does not use 2022, the error was 64.04 min with the overall median and ranged from 60.76 to 61.08 min with four to ten groups; the error with five groups was 61.03 min. With the references rounded up to multiples of 30 min, five groups had a mean underestimation of 38.5 min, against 44.0 with the overall median, and 27.8% of cases underestimated by more than half an hour, against 32.6%.

Behaviour varied across groups (Fig A). The mean absolute error fell by 16.0 min in group D (from 118.2 to 102.2), by 8.5 in group C (from 123.0 to 114.5), by 4.7 in group B and by 2.0 in group E, and did not change in group A (57.0 and 57.1). In groups A, C and E, whose references were below the overall median, underestimation increased and overestimation decreased; in groups B and D, the opposite occurred. In group C, the development reference was 101.5 min, whereas the median observed in 2022 was 79 min.

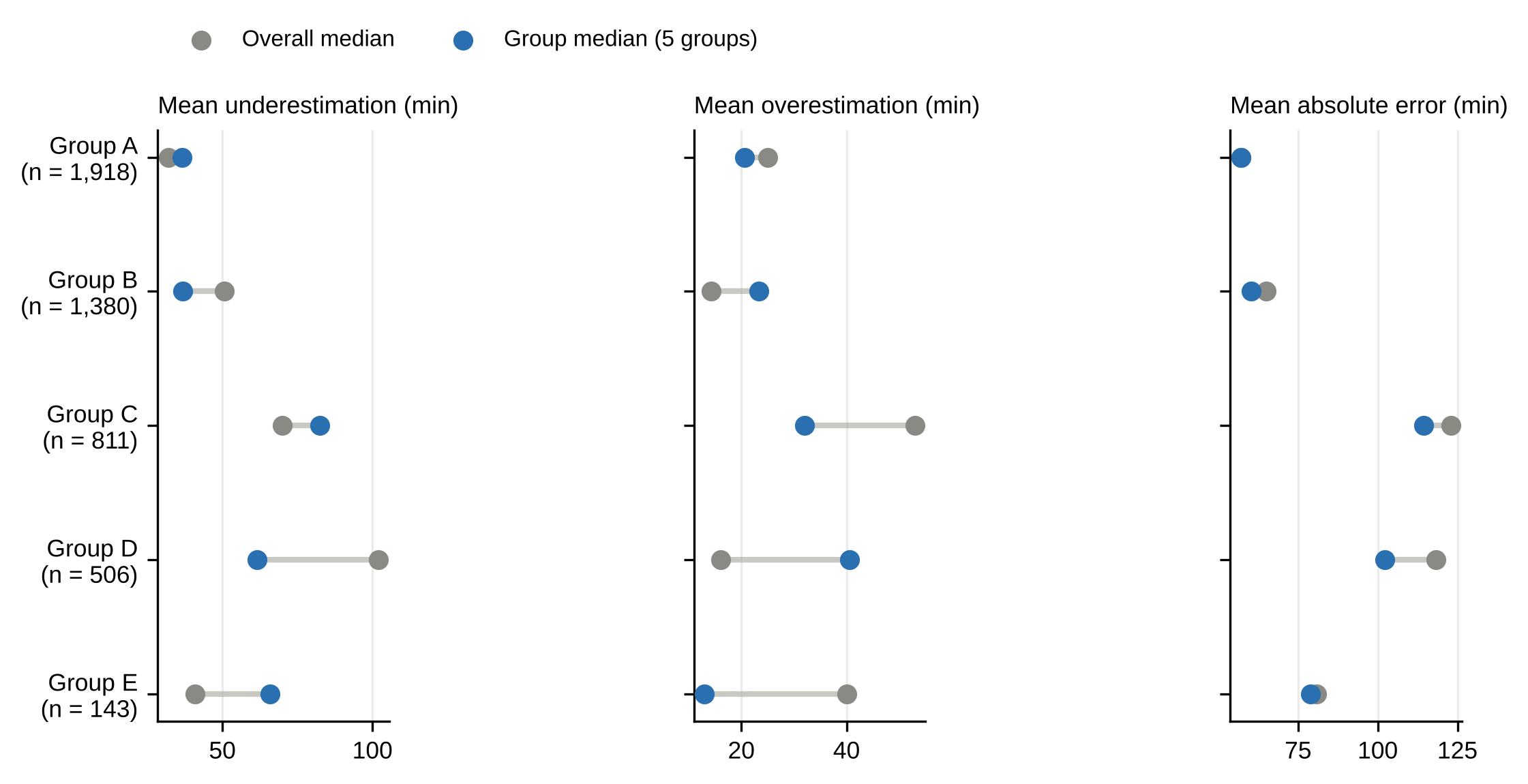

**Fig A.** Mean underestimation, overestimation and absolute error by group in the 2022 cases. Grey, overall median; blue, median of the group (five groups). The panels include 4,758 cases with a group defined in the development period; the nine cases of a specialty absent from the development period are included in Table 4 but not in these panels. Lower values are better. The measures are estimation errors, not observed start delay or idle time.

**Subsets by schedule type and room-day**

For the room-day sum, the mean absolute error was 140.02 min with the overall median, 130.19 with the groups, 112.53 with the main rule and 112.41 with the hierarchical rule. With the overall median, the groups and the hierarchical rule, the median relative error of the room-day was 29.8%, 27.0% and 21.5%, and the proportion of room-days with an error of up to one hour was 36.2%, 39.2% and 45.4%. With the groups, the reduction compared with the overall median was 9.8 min (95% CI 6.9 to 12.7).

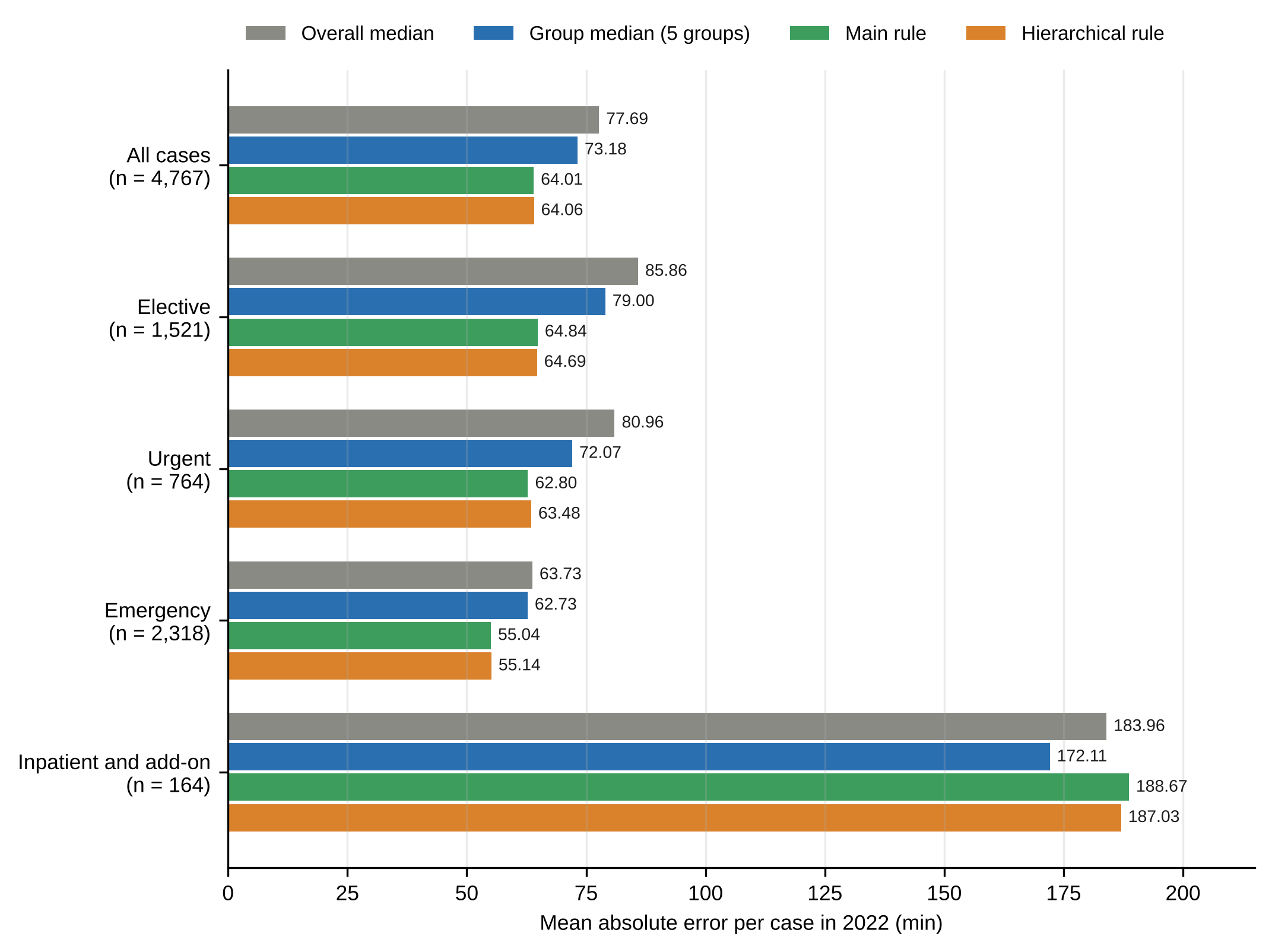

**Fig B.** Mean absolute error per case in 2022, by schedule type. Grey, overall median; blue, median of the group (five groups); green, main rule (median of the procedure type, then overall median); orange, hierarchical rule. Lower values are better. The measures are estimation errors, not observed start delay or idle time.

**Stability and sensitivity**

In patient-level resampling, two of the five groups reached a mean Jaccard of at least 0.75: A (0.810) and D (0.857). Groups B, C and E were below this criterion, with 0.644, 0.649 and 0.706. Between the development and test periods, the adjusted Rand index was 0.57 for the 13 specialties with at least 30 cases in both.

The groups were the same without an upper duration cut-off, with a 600-min cut-off and with a minimum of 20 cases (adjusted Rand index 1.00). With a minimum of 50 cases, the index was 0.46. With median duration as the only attribute, the mean absolute error of five groups in the test period was 74.9 min, still lower than that of the overall median (77.7) and of the specialty median (75.2), but without a detectable difference from seven groups (75.0; 95% interval of the difference from 0.23 min lower to 0.03 min higher). In this sensitivity analysis, the difference between five and seven groups was attenuated when the ICU proportion was removed.

**Coverage and characteristics of the records**

A missing specialty does not prevent the procedure from being recorded. In the complementary analysis of the 2022 cases without a recorded specialty, the median of the procedure type, followed by the overall median when needed, reduced the mean absolute error from 78.2 to 66.2 min (difference −12.0 min; 95% CI −13.7 to −10.5 with patient-level resampling; −20.6 to −6.6 with resampling by surgeon). This analysis does not remove the selection bias of the main analysis.

In the analytic set, the ICU field was filled in for 12.2% of the development cases and 7.4% of the test cases; the monthly proportion ranged from 8.2% to 19.6% in development and from 1.2% to 9.3% in the test period (S7 Table). The data do not allow this variation to be attributed to a change in recording or in case profile. Because the attributes were computed in the development period only, the decrease does not change the 2022 predictions, but it indicates that the attribute may not keep the same meaning in later periods. The comparison between five and seven groups was sensitive to the inclusion of this attribute (S1 Appendix, Section S1.3). The performance observed with the ICU attribute should therefore not be interpreted as validation of a measure of clinical need for an ICU bed.

Missing durations were also concentrated in the test period: 950 of the 5,738 cases performed with a specialty in 2022 (16.6%), against 108 of the 7,978 of the development period (1.4%). In April, the duration was missing in 334 of the 419 cases with a specialty and, in May, in 186 of 492; these months contributed 83 and 306 cases to the test set, against 303 to 524 in the other months. This loss reduces the representation of these months and may affect the temporal evaluation. The procedure type of the excluded cases had a development reference in a proportion similar to that of the included cases (95.5% and 94.4%), but it was not possible to check whether their durations had a similar distribution.

The confidence intervals describe the uncertainty of the test period with fixed predictions, conditional on the fit performed. The development period uses data from July 2020 to December 2021 and the evaluation uses 2022; both periods fall within the pandemic context. Changes in the composition and volume of cases may influence performance and the groups. The additional temporal sensitivity examines other windows within this period but does not isolate a causal effect of the pandemic. There was no equivalence test or external evaluation, and the overall median is an analytical comparator, not a confirmed measure of the hospital's scheduling.

The time stamps of the recorded duration were not confirmed. It was not possible to determine whether the field includes room set-up and cleaning. The evaluation also does not simulate the sequence of cases. Start delays, overtime, idle time, avoided cancellations and economic return were not estimated. The results do not demonstrate a benefit of implementation or transfer to another hospital or surgical staff.

There were 4,045 cancellations recorded, 12.3% of the bookings; 4,041 had a reason filled in. Of these, 2,592 were classified as administrative cancellations, about 64%, without enough detail to attribute them to the estimate of surgical time. These data describe the exclusions by status and the limitation of their classification; they do not evaluate cancellations avoided by the rule.
