## Supplementary material for "How large is the error when surgical case duration is estimated from the history of the same type of procedure?": S1 Code: analise_temporal.py

```
"""Sensibilidade temporal exploratória; saídas exclusivamente agregadas.

Uso: python analise_temporal.py BASE.xlsx PASTA_SAIDA [CACHE_RESTRITO.pkl]
O cache opcional deve ser uma cópia local confiável da planilha indicada.
"""
from pathlib import Path
import sys,json,platform,hashlib
import numpy as np
import pandas as pd
import sklearn
from algoritmo1_artigo import formar_modelo,estimar_duracao

BASE=Path(sys.argv[1]);OUT=Path(sys.argv[2]);OUT.mkdir(parents=True,exist_ok=True)
raw=pd.read_pickle(sys.argv[3]) if len(sys.argv)>3 else pd.read_excel(BASE)
data=pd.to_datetime(raw.DT_INICIO,dayfirst=True,errors='coerce').fillna(pd.to_datetime(raw.DT_AGENDAMENTO,dayfirst=True,errors='coerce'))
raw=raw.assign(data=data)
SCENARIOS=[
 ('original_18m_2022','2020-07-01','2021-12-31','2022-01-01','2022-12-31'),
 ('recente_12m_2022','2021-01-01','2021-12-31','2022-01-01','2022-12-31'),
 ('recente_6m_2022','2021-07-01','2021-12-31','2022-01-01','2022-12-31'),
 ('semestral_2020_2021','2020-07-01','2020-12-31','2021-01-01','2021-06-30'),
 ('semestral_2021_2022','2021-07-01','2021-12-31','2022-01-01','2022-06-30'),
 ('semestral_2023_2024','2023-07-01','2023-12-31','2024-01-01','2024-06-30'),
 ('anual_teste_2024','2023-07-01','2023-12-31','2024-01-01','2024-12-31'),
]
assert not (data.dropna()!=data.dropna().dt.normalize()).any(),'Há horários nas datas; revisar inclusividade antes de executar.'

def select(start,end):
 w=raw[(data>=start)&(data<=end)].copy();n0=len(w)
 w=w.drop_duplicates(keep='first');n1=len(w)
 w=w[w.DS_STATUS_CIRURGIA.eq('Realizada')];nr=len(w)
 ne=int(w.DS_AREA_ATUACAO.isna().sum());w=w[w.DS_AREA_ATUACAO.notna()]
 nd=int(w.NR_MIN_DURACAO_REAL.isna().sum());w=w[w.NR_MIN_DURACAO_REAL.notna()]
 nz=int((w.NR_MIN_DURACAO_REAL<=0).sum());w=w[w.NR_MIN_DURACAO_REAL>0]
 nc=int((w.NR_MIN_DURACAO_REAL>1000).sum());w=w[w.NR_MIN_DURACAO_REAL<=1000]
 D=pd.DataFrame({'esp':w.DS_AREA_ATUACAO.values,'proc':w.CD_PROCEDIMENTO_PRINC.values,
 'dur':w.NR_MIN_DURACAO_REAL.astype(float).values,'uti':w.ENCAMINHAMENTO_UTI.notna().astype(int).values,
 'paciente':w.NOME_PACIENTE.values})
 return D,dict(inicio=start,fim=end,agendamentos=n0,duplicados_removidos=n0-n1,realizadas=nr,
 sem_especialidade=ne,sem_duracao=nd,duracao_nao_positiva=nz,acima_1000=nc,analitico=len(D),
 procedimentos_ausentes=int(D.proc.isna().sum()),pacientes_ausentes=int(D.paciente.isna().sum()),
 proporcao_uti=float(D.uti.mean()) if len(D) else None)

def predictions(D,M):
 return {'global':np.full(len(D),M['T0']),
 'nivel1':np.array([estimar_duracao(e,M) for e in D.esp]),
 'nivel2':np.array([estimar_duracao(e,M,p) for e,p in zip(D.esp,D.proc)]),
 'procedimento_global':D.proc.map(M['P']).fillna(M['T0']).to_numpy(float)}

def metrics(y,p):
 diff=y-p
 return dict(eam=float(np.abs(diff).mean()),sub=float(np.maximum(diff,0).mean()),sup=float(np.maximum(-diff,0).mean()),pct_erro_ate30=float(100*(np.abs(diff)<=30).mean()))

def bootstrap(D,series,B=2000,seed=20261029):
 keys=D.paciente.astype(object).to_numpy(copy=True)
 for i in np.flatnonzero(pd.isna(keys)):keys[i]=f'__AUSENTE_{i}__'
 groups,_=pd.factorize(keys);ng=int(groups.max())+1
 sums=np.zeros((ng,len(series)),float)
 for j,v in enumerate(series):np.add.at(sums[:,j],groups,v)
 counts=np.bincount(groups,minlength=ng);rng=np.random.default_rng(seed);samples=[]
 # Bootstrap por paciente com todas as suas cirurgias; sem exportar chaves.
 for _ in range(B):
  chosen=rng.integers(0,ng,ng);samples.append(sums[chosen].sum(axis=0)/counts[chosen].sum())
 return np.quantile(np.array(samples),[.025,.975],axis=0).T.tolist()

results=[];same_test={}
for name,ts,te,vs,ve in SCENARIOS:
 D,train=select(ts,te);T,test=select(vs,ve)
 row={'cenario':name,'formacao':train,'teste':test,'parametros':{'k':5,'n_min':30,'R':1000,'s':42,'m':1}}
 if D.proc.isna().any() or T.proc.isna().any():
  row['status']='inviavel_procedimento_ausente';results.append(row);continue
 try:M=formar_modelo(D[['esp','proc','dur','uti']])
 except ValueError as exc:
  row['status']='inviavel_ajuste';row['motivo']=str(exc);results.append(row);continue
 p=predictions(T,M);y=T.dur.to_numpy(float);errs={k:np.abs(y-v) for k,v in p.items()}
 row.update(status='executado',especialidades_ajuste=int((D.groupby('esp').size()>=30).sum()),
 especialidades_formacao=int(D.esp.nunique()),procedimentos_formacao=int(len(M['P'])),
 proporcao_teste_com_referencia_procedimento=float(T.proc.isin(M['P'].index).mean()),
 proporcao_teste_com_grupo=float(T.esp.isin(M['g'].index).mean()),
 medidas={k:metrics(y,v) for k,v in p.items()})
 names=['nivel1_menos_global','nivel2_menos_global','nivel2_menos_nivel1','nivel2_menos_procedimento_global']
 pairs=[('nivel1','global'),('nivel2','global'),('nivel2','nivel1'),('nivel2','procedimento_global')]
 intervals=bootstrap(T,[errs[a]-errs[b] for a,b in pairs])
 row['diferencas_eam']={n:{'estimativa':float((errs[a]-errs[b]).mean()),'ic95':ci} for n,(a,b),ci in zip(names,pairs,intervals)}
 if name.endswith('_2022') and ve=='2022-12-31':
  if same_test:
   ci=bootstrap(T,[errs[k]-same_test[k] for k in ['nivel1','nivel2']])
   row['menos_formacao_original_mesmo_teste']={k:{'estimativa':float((errs[k]-same_test[k]).mean()),'ic95':c} for k,c in zip(['nivel1','nivel2'],ci)}
  else:same_test=errs
 results.append(row)
 print(name,'n',len(D),len(T),'eam', {k:round(v['eam'],2) for k,v in row['medidas'].items()},flush=True)

pre,precounts=select('2019-01-01','2020-03-10')
precounts['variacao_uti_entre_especialidades']=float(pre.groupby('esp').uti.mean().std(ddof=0)) if len(pre) else None
precounts['meses_com_registros']=sorted(raw.loc[(data>='2019-01-01')&(data<='2020-03-10'),'data'].dt.strftime('%Y-%m').unique().tolist())
precounts['interpretacao']='Cobertura iniciada em dezembro/2019; periodo curto e preenchimento UTI quase universal antes de julho/2020 impedem uma comparacao simetrica confiavel antes/depois com os mesmos atributos. Nao se corrigiu UTI por suposicao.'
out={'natureza':'exploratoria; protocolo definido apos conhecimento de 2022; nao e teste externo independente',
 'fonte_sha256':hashlib.sha256(BASE.read_bytes()).hexdigest(),
 'ambiente':{'python':platform.python_version(),'numpy':np.__version__,'pandas':pd.__version__,'sklearn':sklearn.__version__},
 'bootstrap':{'B':2000,'seed':20261029,'unidade':'chave numerica do campo NOME_PACIENTE; significado institucional nao confirmado; ausentes tratados separadamente; previsoes fixas'},
 'cenarios':results,'viabilidade_pre_marco':precounts}
(OUT/'SENSIBILIDADE_TEMPORAL.json').write_text(json.dumps(out,ensure_ascii=False,indent=2))
rows=[]
for r in results:
 if r['status']!='executado':continue
 rows.append({'cenario':r['cenario'],'inicio_formacao':r['formacao']['inicio'],'fim_formacao':r['formacao']['fim'],
 'inicio_teste':r['teste']['inicio'],'fim_teste':r['teste']['fim'],'n_formacao':r['formacao']['analitico'],'n_teste':r['teste']['analitico'],
 'eam_global':r['medidas']['global']['eam'],'eam_nivel1':r['medidas']['nivel1']['eam'],'eam_nivel2':r['medidas']['nivel2']['eam'],
 'eam_procedimento_global':r['medidas']['procedimento_global']['eam'],
 'dif_n2_global':r['diferencas_eam']['nivel2_menos_global']['estimativa'],
 'ic95_inferior':r['diferencas_eam']['nivel2_menos_global']['ic95'][0],
 'ic95_superior':r['diferencas_eam']['nivel2_menos_global']['ic95'][1]})
pd.DataFrame(rows).to_csv(OUT/'SENSIBILIDADE_TEMPORAL.csv',index=False)
```
