## Supplementary material for "How large is the error when surgical case duration is estimated from the history of the same type of procedure?": S1 Code: exemplo_execucao.py

```
"""Execute este arquivo no PyCharm; dados exclusivamente artificiais.

O código do Algoritmo 1 está em algoritmo1_artigo.py, idêntico ao Word.
O exemplo demonstra chamadas, não reproduz resultados clínicos.
"""
import pandas as pd
from algoritmo1_artigo import formar_modelo, estimar_duracao


if __name__ == "__main__":
    linhas = []
    for j in range(8):
        for i in range(40):
            linhas.append((f"EX{j:02d}", f"P{j:02d}{i % 2}",
                           float(30+35*j+i % 11), int(i < 4*j)))
    linhas.extend([("EX_RARA", "PR1", 60.0, 0), ("EX_RARA", "PR1", 80.0, 1)])
    D_formacao = pd.DataFrame(linhas, columns=["esp", "proc", "dur", "uti"])
    D_teste = pd.DataFrame({"esp": ["EX00", "EX00", "EX_RARA", "EX_NOVA"],
                            "proc": ["P000", "P_NOVO", "PR1", None]})
    M = formar_modelo(D_formacao)
    previsoes = [estimar_duracao(e, M, p) for e, p in zip(D_teste.esp, D_teste.proc)]
    print("EXEMPLO ARTIFICIAL: nao sao resultados do artigo.")
    print(D_teste.assign(referencia_minutos=previsoes).to_string(index=False))
```
