## Supplementary material for "How large is the error when surgical case duration is estimated from the history of the same type of procedure?": S1 Code: qualidade_registros.py

```
"""OPERA v23: contagens agregadas de qualidade dos registros (Tabela 2, duracao ausente, UTI e chave).

Uso: python qualidade_registros.py BASE.xlsx PASTA_SAIDA_NOVA
Entrada: extracao restrita do sistema hospitalar (nao incluida). Saida: somente agregados,
QUALIDADE_REGISTROS.json e UTI_MENSAL_JANELA.csv. Nao grava registros individuais.
A selecao segue a secao 2.2 do artigo: janela, remocao de linhas identicas, situacao Realizada,
especialidade presente, duracao presente, duracao positiva e duracao ate 1.000 minutos.
"""
import sys, json
from pathlib import Path
import pandas as pd

base, saida = Path(sys.argv[1]), Path(sys.argv[2])
saida.mkdir(parents=True, exist_ok=False)
r = pd.read_pickle(base) if base.suffix == ".pkl" else pd.read_excel(base)
di = pd.to_datetime(r.DT_INICIO, dayfirst=True, errors="coerce")
da = pd.to_datetime(r.DT_AGENDAMENTO, dayfirst=True, errors="coerce")
r = r.assign(dtref=di.fillna(da))
w = r[(r.dtref >= "2020-07-01") & (r.dtref <= "2022-12-31")]
n_periodo = len(w)
w = w[~w.drop(columns=["dtref"]).duplicated()]
real = w[w.DS_STATUS_CIRURGIA == "Realizada"]
esp = real[real.DS_AREA_ATUACAO.notna()]
semdur = esp[esp.NR_MIN_DURACAO_REAL.isna()]
cd = esp[esp.NR_MIN_DURACAO_REAL.notna()]
anal = cd[(cd.NR_MIN_DURACAO_REAL > 0) & (cd.NR_MIN_DURACAO_REAL <= 1000)]
mes = lambda d: d.dtref.dt.strftime("%Y-%m")
form, test = anal[anal.dtref < "2022-01-01"], anal[anal.dtref >= "2022-01-01"]
esp_form, esp_test = esp[esp.dtref < "2022-01-01"], esp[esp.dtref >= "2022-01-01"]
s22 = semdur[semdur.dtref >= "2022-01-01"]
procs_form = set(form.CD_PROCEDIMENTO_PRINC.dropna())
out = {
    "tabela2": {"periodo": n_periodo, "apos_remover_identicos": len(w), "realizadas": len(real),
                "com_especialidade": len(esp), "sem_duracao": len(semdur),
                "duracao_nao_positiva": int((cd.NR_MIN_DURACAO_REAL <= 0).sum()),
                "acima_1000": int((cd.NR_MIN_DURACAO_REAL > 1000).sum()), "analitico": len(anal)},
    "duracao_ausente": {
        "formacao": {"excluidas": int((semdur.dtref < "2022-01-01").sum()), "com_especialidade": len(esp_form)},
        "teste": {"excluidas": len(s22), "com_especialidade": len(esp_test)},
        "por_mes_2022": {}},
    "uti_preenchido": {"formacao": [int(form.ENCAMINHAMENTO_UTI.notna().sum()), len(form)],
                       "teste": [int(test.ENCAMINHAMENTO_UTI.notna().sum()), len(test)]},
    "chave_paciente": {"tipo": str(r.NOME_PACIENTE.dtype), "ausentes_analitico": int(anal.NOME_PACIENTE.isna().sum()),
                       "chaves_distintas_analitico": int(anal.NOME_PACIENTE.nunique())},
    "procedimento_com_referencia_na_formacao_pct": {
        "teste_incluido": round(100 * test.CD_PROCEDIMENTO_PRINC.isin(procs_form).mean(), 1),
        "excluido_sem_duracao_2022": round(100 * s22.CD_PROCEDIMENTO_PRINC.isin(procs_form).mean(), 1)},
}
for m in sorted(mes(real).unique()):
    if m.startswith("2022"):
        a, e = real[mes(real) == m], esp[mes(esp) == m]
        out["duracao_ausente"]["por_mes_2022"][m] = {
            "realizadas": len(a), "realizadas_com_duracao": int(a.NR_MIN_DURACAO_REAL.notna().sum()),
            "com_especialidade": len(e), "com_especialidade_sem_duracao": int(e.NR_MIN_DURACAO_REAL.isna().sum()),
            "analitico": int((mes(anal) == m).sum())}
um = anal.groupby(mes(anal)).agg(n=("dtref", "size"),
                                 uti_preenchido_pct=("ENCAMINHAMENTO_UTI", lambda s: round(100 * s.notna().mean(), 1)))
um.index.name = "mes"
um.to_csv(saida / "UTI_MENSAL_JANELA.csv")
(saida / "QUALIDADE_REGISTROS.json").write_text(json.dumps(out, ensure_ascii=False, indent=1))
print(json.dumps(out, ensure_ascii=False, indent=1))
```
