## Supplementary material for "How large is the error when surgical case duration is estimated from the history of the same type of procedure?": S1 Code: reserva_simulada.py

```
"""Compara a regra hierárquica com uma reserva simulada pela média histórica.

Uso: python reserva_simulada.py BASE.xlsx SAIDA.json
Execute na pasta codigo, junto de algoritmo1_artigo.py. A saída é agregada.
"""
import argparse
import hashlib
import json
import platform
from pathlib import Path

import numpy as np
import pandas as pd
import sklearn
from algoritmo1_artigo import formar_modelo


def selecionar(raw):
    data = pd.to_datetime(raw.DT_INICIO, dayfirst=True, errors="coerce")
    data = data.fillna(pd.to_datetime(raw.DT_AGENDAMENTO, dayfirst=True, errors="coerce"))
    janela = raw.assign(data=data).loc[(data >= "2020-07-01") & (data <= "2022-12-31")]
    janela = janela.drop_duplicates()
    analitico = janela.loc[
        janela.DS_STATUS_CIRURGIA.eq("Realizada")
        & janela.DS_AREA_ATUACAO.notna()
        & janela.NR_MIN_DURACAO_REAL.gt(0)
        & janela.NR_MIN_DURACAO_REAL.le(1000)
    ]
    return pd.DataFrame({
        "data": analitico.data,
        "esp": analitico.DS_AREA_ATUACAO,
        "proc": analitico.CD_PROCEDIMENTO_PRINC,
        "dur": analitico.NR_MIN_DURACAO_REAL.astype(float),
        "uti": analitico.ENCAMINHAMENTO_UTI.notna().astype(int),
        "paciente": analitico.NOME_PACIENTE,
        "cirurgiao": pd.factorize(analitico.NM_CIRURGIAO)[0],
    })


def indicadores(estimada, observada):
    erro = estimada - observada
    sub = np.maximum(-erro, 0)
    sup = np.maximum(erro, 0)
    return {
        "eam_min": float(np.abs(erro).mean()),
        "subestimacao_media_min": float(sub.mean()),
        "superestimacao_media_min": float(sup.mean()),
        "subestimacao_maior_30_pct": float(100 * (sub > 30).mean()),
        "subestimacao_acumulada_h": float(sub.sum() / 60),
        "estimativa_media_min": float(estimada.mean()),
        "estimativa_mediana_min": float(np.median(estimada)),
    }


def intervalo(diferencas, agrupador, semente):
    grupos = list(agrupador.groupby(agrupador).indices.values())
    # Somar por unidade é equivalente a concatenar todos os casos sorteados.
    totais = np.array([diferencas[idx].sum(axis=0) for idx in grupos])
    n_casos = np.array([len(idx) for idx in grupos])
    rng = np.random.default_rng(semente)
    amostras = rng.integers(0, len(grupos), size=(2000, len(grupos)))
    replicas = totais[amostras].sum(axis=1) / n_casos[amostras].sum(axis=1)[:, None]
    return np.quantile(replicas, [.025, .975], axis=0).T.tolist()


def executar(base):
    d = selecionar(pd.read_excel(base))
    treino = d.loc[d.data <= "2021-12-31"].reset_index(drop=True)
    teste = d.loc[d.data >= "2022-01-01"].reset_index(drop=True)
    assert (len(treino), len(teste)) == (7854, 4767), (len(treino), len(teste))
    assert teste.paciente.notna().all()
    modelo = formar_modelo(treino)
    y = teste.dur.to_numpy()
    global_mediana = modelo["T0"]
    global_prev = np.full(len(teste), global_mediana)
    grupo = teste.esp.map(modelo["g"]).map(modelo["T"]).fillna(global_mediana)
    procedimento = teste.proc.map(modelo["P"])
    hier = procedimento.fillna(grupo).to_numpy()
    med = procedimento.fillna(global_mediana).to_numpy()
    media = teste.proc.map(treino.groupby("proc").dur.mean())
    reserva = media.fillna(global_mediana).to_numpy()
    assert int(media.notna().sum()) == 4499
    assert np.isfinite(reserva).all() and np.all(reserva > 0)
    diferencas = np.column_stack([
        np.abs(hier-y) - np.abs(reserva-y),
        np.abs(hier-y) - np.abs(global_prev-y),
        np.abs(med-y) - np.abs(reserva-y),
    ])
    nomes = ["hierarquica_menos_reserva_simulada", "hierarquica_menos_mediana_global", "mediana_procedimento_global_menos_reserva_simulada"]
    paciente = intervalo(diferencas, teste.paciente, 4242)
    cirurgiao = intervalo(diferencas, teste.cirurgiao, 4244)
    # Reproduz o contraste original antes de inserir o novo comparador.
    assert np.allclose(paciente[1], [-15.0934,-12.2499], atol=.0001), paciente[1]
    return {
        "metodo": "Média aritmética por procedimento do desenvolvimento. Para procedimento sem histórico, mediana global do desenvolvimento. Aplicação fixa a 2022.",
        "natureza": "Comparador exploratório simulado. O código é o do procedimento realizado.",
        "n_desenvolvimento": len(treino),
        "n_teste": len(teste),
        "n_media_procedimento": int(media.notna().sum()),
        "n_recurso_mediana_global": int(media.isna().sum()),
        "mediana_global_min": global_mediana,
        "reserva_simulada": indicadores(reserva, y),
        "mediana_procedimento_global": indicadores(med, y),
        "hierarquica": indicadores(hier, y),
        "contrastes_eam": {
            nome: {
                "diferenca_min": float(diferencas[:, i].mean()),
                "ic95_paciente": paciente[i],
                "ic95_cirurgiao": cirurgiao[i],
            }
            for i, nome in enumerate(nomes)
        },
        "reamostragem": {"replicas": 2000, "semente_paciente": 4242, "semente_cirurgiao": 4244},
        "sha256_base": hashlib.sha256(base.read_bytes()).hexdigest(),
        "ambiente": {"python": platform.python_version(), "numpy": np.__version__, "pandas": pd.__version__, "scikit_learn": sklearn.__version__},
    }


if __name__ == "__main__":
    parser = argparse.ArgumentParser(description=__doc__)
    parser.add_argument("base", type=Path)
    parser.add_argument("saida", type=Path)
    args = parser.parse_args()
    resultado = executar(args.base)
    args.saida.write_text(json.dumps(resultado, ensure_ascii=False, indent=2) + "\n")
```
