## Supplementary material for "How large is the error when surgical case duration is estimated from the history of the same type of procedure?": S1 Code: v18_analises.py

```
"""OPERA, Artigo 2, v18: procedimentos da v17 (cinco grupos como configuração principal, sete como comparação, validação
interna e curva de k) com remoção de registros duplicados idênticos em todos os campos da extração, por decisão do autor.
Todas as análises restritas à janela aprovada (julho de 2020 a dezembro de 2022).
Entrada: pickle da base extraída (restrita). Saída: resultados agregados em JSON e CSV (sem dados individuais).
Uso: python3 v18_analises.py BASE.pkl SAIDA_DIR [MAPA_CODIGOS_ANTERIOR.csv]"""
import sys, os, re, json, numpy as np, pandas as pd
from sklearn.cluster import KMeans
from sklearn.metrics import adjusted_rand_score, silhouette_score

BASE, OUT = sys.argv[1], sys.argv[2]
os.makedirs(OUT, exist_ok=True)
INI, FIM, TR_FIM, TE_INI = "2020-07-01", "2022-12-31", "2021-12-31", "2022-01-01"
NMIN, K, R, S, DMAX = 30, 5, 1000, 42, 1000
res = {}

raw = pd.read_pickle(BASE)
data = pd.to_datetime(raw.DT_INICIO, dayfirst=True, errors="coerce").fillna(pd.to_datetime(raw.DT_AGENDAMENTO, dayfirst=True, errors="coerce"))
raw = raw.assign(data=data)
w0 = raw[(raw.data >= INI) & (raw.data <= FIM)]
# registros idênticos em todos os campos da extração: mantém uma ocorrência
dupl = w0.duplicated(keep="first")
w = w0[~dupl]

# ---------------- 1. Seleção na janela
f = {"agendamentos_na_janela_bruto": len(w0), "duplicados_identicos_removidos": int(dupl.sum()), "agendamentos_na_janela": len(w)}
st = w.DS_STATUS_CIRURGIA.value_counts().to_dict(); f["situacao"] = {k: int(v) for k, v in st.items()}
r = w[w.DS_STATUS_CIRURGIA == "Realizada"]; f["realizados"] = len(r)
ra = r[r.DS_AREA_ATUACAO.notna()]; f["sem_especialidade"] = len(r) - len(ra); f["com_especialidade"] = len(ra)
rd = ra[ra.NR_MIN_DURACAO_REAL.notna()]; f["sem_duracao"] = len(ra) - len(rd)
rp = rd[rd.NR_MIN_DURACAO_REAL > 0]; f["duracao_zero"] = len(rd) - len(rp)
rc = rp[rp.NR_MIN_DURACAO_REAL <= DMAX]; f["acima_limite"] = len(rp) - len(rc); f["conjunto_analitico"] = len(rc)
f["mesmo_numero_cirurgia_apos_remocao"] = int(rc.NR_CIRURGIA.duplicated(keep=False).sum())
f["pacientes"] = int(rc.NOME_PACIENTE.nunique()); f["cirurgioes"] = int(rc.NM_CIRURGIAO.nunique())
f["especialidades"] = int(rc.DS_AREA_ATUACAO.nunique())
x = rp.NR_MIN_DURACAO_REAL.astype(float)
f["duracao"] = dict(mediana=float(x.median()), p25=float(x.quantile(.25)), p75=float(x.quantile(.75)),
                    p99=float(x.quantile(.99)), pct_ate_limite=float((x <= DMAX).mean()), maximo=float(x.max()))
canc = w[w.DS_STATUS_CIRURGIA == "Cancelada"].DS_MOTIVO_CANCEL.value_counts()
f["cancelamentos"] = int(canc.sum())
f["motivos_cancelamento_top"] = {k: int(v) for k, v in canc.head(12).items()}
tempo = canc[canc.index.str.contains("horário extrapolado|Disponibilidade de Sala|Atraso", case=False, na=False)]
f["cancelamentos_ligados_a_tempo_ou_sala"] = {k: int(v) for k, v in tempo.items()}
res["selecao"] = f

d = pd.DataFrame({"esp": rc.DS_AREA_ATUACAO.values, "dur": rc.NR_MIN_DURACAO_REAL.astype(float).values,
                  "uti": rc.ENCAMINHAMENTO_UTI.notna().astype(int).values, "data": rc.data.values,
                  "paciente": rc.NOME_PACIENTE.values})


# ---------------- 2. Algoritmo de agrupamento
def atributos(dd):
    return dd.groupby("esp").agg(n=("dur", "size"), d=("dur", "median"), u=("uti", "mean"))


def ajustar(dd, k=K, nmin=NMIN, n_init=R, seed=S):
    g = atributos(dd); fit = g[g.n >= nmin]
    mu, sd = fit[["d", "u"]].mean(), fit[["d", "u"]].std(ddof=0)
    Z = ((fit[["d", "u"]] - mu) / sd).values
    km = KMeans(k, n_init=n_init, random_state=seed).fit(Z)
    lab = pd.Series(km.labels_, index=fit.index)
    vol = fit.n.groupby(lab).sum().sort_values(ascending=False)
    letra = {c: "ABCDEFGHIJ"[i] for i, c in enumerate(vol.index)}
    rot = lab.map(letra)
    for e in g.index.difference(fit.index):
        z = ((g.loc[e, ["d", "u"]] - mu) / sd).values
        rot[e] = letra[int(np.argmin(((km.cluster_centers_ - z) ** 2).sum(1)))]
    return rot, km, Z, fit, g


# os grupos são formados com o período de formação (jul/2020 a dez/2021) e testados em 2022
dF = d[d.data <= TR_FIM].reset_index(drop=True)
rot, km, Z, fit, g = ajustar(dF)
res["agrupamento"] = dict(procedimentos_formacao=int(len(dF)), especialidades=int(len(g)), de_ajuste=int(len(fit)), atribuidas=int(len(g) - len(fit)),
                          inercia=float(km.inertia_), silhueta=float(silhouette_score(Z, km.labels_)))
# códigos das especialidades: ordenadas por grupo e volume
rot7, *_ = ajustar(dF, k=7)
tab = g.assign(grupo=rot, grupo_k7=rot7).reset_index().sort_values(["grupo_k7", "n"], ascending=[True, False])
tab["codigo"] = [f"E{i + 1:02d}" for i in range(len(tab))]
if len(sys.argv) > 3:  # mapa restrito anterior: mantém os mesmos códigos públicos das versões anteriores
    cod = pd.read_csv(sys.argv[3]).set_index("esp").codigo
    assert set(tab.esp) <= set(cod.index), "especialidade sem código anterior"
    tab["codigo"] = tab.esp.map(cod); tab = tab.sort_values("codigo")
tab["ajuste"] = tab.n >= NMIN
tab[["codigo", "esp", "grupo", "grupo_k7", "n", "d", "u", "ajuste"]].to_csv(f"{OUT}/V15_especialidades_RESTRITO_mapa_codigos.csv", index=False)
tab.assign(u=(100 * tab.u).round(1))[["codigo", "grupo", "grupo_k7", "n", "d", "u", "ajuste"]].to_csv(f"{OUT}/V15_tabela_especialidades.csv", index=False)
dF["grupo"] = dF.esp.map(rot)
gr = dF.groupby("grupo").agg(especialidades=("esp", "nunique"), procedimentos=("dur", "size"), mediana=("dur", "median"),
                            p25=("dur", lambda s: s.quantile(.25)), p75=("dur", lambda s: s.quantile(.75)), uti=("uti", "mean"))
gr["uti"] = (100 * gr.uti).round(1); gr["pct"] = (100 * gr.procedimentos / len(dF)).round(1)
gr["perfil_uti"] = pd.cut(gr.uti / 100, [-1, .15, .40, 2], labels=["baixo", "moderado", "alto"]).astype(str)
gr.to_csv(f"{OUT}/V15_tabela_grupos.csv")

# ---------------- 3. Repetibilidade (requisito): 100 sementes por R
fitZ = Z
Jmin = KMeans(K, n_init=5000, random_state=S).fit(fitZ).inertia_
rep = {}
for nr in (1, 10, 100, 1000):
    js = [KMeans(K, n_init=nr, random_state=s).fit(fitZ).inertia_ for s in range(100)]
    rep[str(nr)] = round(float(np.mean(np.array(js) <= Jmin + 1e-9)), 2)
ref_lab = KMeans(K, n_init=R, random_state=S).fit(fitZ).labels_
lab10 = KMeans(K, n_init=10, random_state=S).fit(fitZ).labels_
res["repetibilidade"] = dict(frac_sementes_menor_inercia=rep, ari_R10_vs_referencia=float(adjusted_rand_score(ref_lab, lab10)))

# ---------------- 4. Estabilidade (requisito): bootstrap por paciente
rng = np.random.default_rng(2026)
pac = dF.groupby("paciente").indices; chaves = list(pac)
ref = rot[fit.index]
aris, jac = [], {L: [] for L in sorted(set(ref))}
B = 500
for b in range(B):
    idx = np.concatenate([pac[chaves[i]] for i in rng.integers(0, len(chaves), len(chaves))])
    rb, *_ = ajustar(dF.iloc[idx], n_init=200, seed=b)
    comum = ref.index.intersection(rb.index)
    aris.append(adjusted_rand_score(ref[comum], rb[comum]))
    for L in jac:
        A = set(ref.index[ref == L]) & set(comum)
        jac[L].append(max(len(A & set(comum[rb[comum] == M])) / len(A | set(comum[rb[comum] == M])) for M in set(rb[comum])) if A else np.nan)
jm = {L: round(float(np.nanmean(v)), 3) for L, v in jac.items()}
res["estabilidade"] = dict(replicas=B, ari_mediana=round(float(np.median(aris)), 3),
                           ari_p2_5=round(float(np.percentile(aris, 2.5)), 3), ari_p97_5=round(float(np.percentile(aris, 97.5)), 3),
                           jaccard_medio=jm, grupos_estaveis=[L for L, v in jm.items() if v >= .75])
# estabilidade no tempo: grupos de 2020-21 contra 2022
rt, *_ = ajustar(d[d.data <= TR_FIM]); r22, *_ = ajustar(d[d.data >= TE_INI])
g_tr = atributos(d[d.data <= TR_FIM]); g_22 = atributos(d[d.data >= TE_INI])
comum = g_tr[g_tr.n >= NMIN].index.intersection(g_22[g_22.n >= NMIN].index)
res["estabilidade"]["ari_2020_21_vs_2022"] = round(float(adjusted_rand_score(rt[comum], r22[comum])), 3)
res["estabilidade"]["especialidades_comuns"] = int(len(comum))

# ---------------- 5. Uso no planejamento: tempo reservado (treino 2020-21, teste 2022)
tr = d[d.data <= TR_FIM]; te = d[d.data >= TE_INI].reset_index(drop=True)
gm = tr.dur.median(); am = tr.groupby("esp").dur.median()
prev = {"padrao_unico": pd.Series(gm, index=te.index), "especialidade": te.esp.map(am).fillna(gm)}
for k in (5, 7):
    lb, *_ = ajustar(tr, k=k)
    bm = tr.assign(b=tr.esp.map(lb)).groupby("b").dur.median()
    prev[f"grupos_k{k}"] = te.esp.map(lb).map(bm).fillna(gm)
    if k == K: te["grupo_tr"] = te.esp.map(lb); med_grupo_tr = bm


def medidas(p, idx=None, arred=False):
    y = te.dur.values if idx is None else te.dur.values[idx]
    q = p.values if idx is None else p.values[idx]
    if arred: q = np.ceil(q / 30) * 30
    at = np.clip(y - q, 0, None); so = np.clip(q - y, 0, None)
    return dict(atraso_medio=at.mean(), sobra_media=so.mean(), erro_medio=(at + so).mean(),
                pct_atraso_30=100 * (at > 30).mean(), pct_atraso_60=100 * (at > 60).mean(),
                horas_atraso=at.sum() / 60, horas_sobra=so.sum() / 60)


op = {"n_treino": int(len(tr)), "n_teste": int(len(te)), "teste_especialidades_novas": int((~te.esp.isin(am.index)).sum()),
      "especialidades_treino": int(tr.esp.nunique()), "pontual": {}, "arredondado_30": {}}
for nm, p in prev.items():
    op["pontual"][nm] = {k: round(float(v), 2) for k, v in medidas(p).items()}
    op["arredondado_30"][nm] = {k: round(float(v), 2) for k, v in medidas(p, arred=True).items()}
rng = np.random.default_rng(4242); pt = te.groupby("paciente").indices; ch = list(pt)
MET = ("atraso_medio", "sobra_media", "erro_medio", "pct_atraso_30", "horas_atraso")
PARES = {"g5_menos_padrao": ("grupos_k5", "padrao_unico"), "g5_menos_especialidade": ("grupos_k5", "especialidade"),
         "g5_menos_g7": ("grupos_k5", "grupos_k7"), "g7_menos_padrao": ("grupos_k7", "padrao_unico")}
dif = {c: {m: [] for m in MET} for c in PARES}
for _ in range(2000):
    idx = np.concatenate([pt[ch[i]] for i in rng.integers(0, len(ch), len(ch))])
    mm = {k: medidas(p, idx) for k, p in prev.items()}
    for c, (a_, b_) in PARES.items():
        for m in MET: dif[c][m].append(mm[a_][m] - mm[b_][m])
op["ic95"] = {c: {m: [round(float(np.percentile(v, 2.5)), 2), round(float(np.percentile(v, 97.5)), 2)] for m, v in dd.items()} for c, dd in dif.items()}
# por grupo (como cada tipo de cirurgia se comporta)
pg = []
for G, s in te.groupby("grupo_tr"):
    i = s.index.values
    a7, ap = medidas(prev[f"grupos_k{K}"], i), medidas(prev["padrao_unico"], i)
    pg.append(dict(grupo=G, n=len(i), tempo_reservado_grupo=float(med_grupo_tr[G]), mediana_real=float(s.dur.median()),
                   atraso_grupo=round(a7["atraso_medio"], 1), sobra_grupo=round(a7["sobra_media"], 1),
                   atraso_padrao=round(ap["atraso_medio"], 1), sobra_padrao=round(ap["sobra_media"], 1)))
pd.DataFrame(pg).to_csv(f"{OUT}/V15_tempo_reservado_por_grupo.csv", index=False)
res["tempo_reservado"] = op

# ---------------- 6. Sensibilidade (o resultado muda quando as escolhas mudam?)
sens = {}
rpF = rp[rp.data <= TR_FIM]
dd_all = pd.DataFrame({"esp": rpF.DS_AREA_ATUACAO.values, "dur": rpF.NR_MIN_DURACAO_REAL.astype(float).values,
                       "uti": rpF.ENCAMINHAMENTO_UTI.notna().astype(int).values})
for nome, sub in (("sem_limite_duracao", dd_all), ("limite_600", dd_all[dd_all.dur <= 600])):
    rs, *_ = ajustar(sub); c = ref.index.intersection(rs.index); sens[nome] = round(float(adjusted_rand_score(ref[c], rs[c])), 3)
for nm_ in (20, 50):
    rs, *_ = ajustar(dF, nmin=nm_); c = ref.index.intersection(rs.index); sens[f"nmin_{nm_}"] = round(float(adjusted_rand_score(ref[c], rs[c])), 3)
res["sensibilidade_ari"] = sens

# ---------------- 6b. Escolha do número de grupos por validação interna ao período de formação
# Forma com jul/2020 a jun/2021 e avalia em jul/2021 a dez/2021; não usa 2022.
VA = "2021-06-30"
fa = d[d.data <= VA]; va = d[(d.data > VA) & (d.data <= TR_FIM)].reset_index(drop=True)
gma = fa.dur.median(); val = {}
for k in range(2, 11):
    try:
        lb, *_ = ajustar(fa, k=k)
    except Exception as e:
        val[str(k)] = f"nao ajustado: {e}"; continue
    bm = fa.assign(b=fa.esp.map(lb)).groupby("b").dur.median()
    q = va.esp.map(lb).map(bm).fillna(gma).values; y = va.dur.values
    sub = np.clip(y - q, 0, None); sup = np.clip(q - y, 0, None)
    val[str(k)] = dict(sub=round(float(sub.mean()), 2), sup=round(float(sup.mean()), 2), eam=round(float((sub + sup).mean()), 2))
qg = np.full(len(va), gma); yv = va.dur.values
val["global"] = dict(sub=round(float(np.clip(yv - qg, 0, None).mean()), 2), sup=round(float(np.clip(qg - yv, 0, None).mean()), 2),
                     eam=round(float(np.abs(yv - qg).mean()), 2))
ks = [k for k in val if k != "global" and isinstance(val[k], dict)]
res["validacao_interna"] = dict(formacao="2020-07-01 a 2021-06-30", validacao="2021-07-01 a 2021-12-31",
                                n_formacao=int(len(fa)), n_validacao=int(len(va)), por_k=val,
                                k_menor_eam=int(min(ks, key=lambda k: val[k]["eam"])))

# ---------------- 6c. Curva do número de grupos no teste de 2022 (exploratória)
curva = {}
for k in range(2, 11):
    lb, *_ = ajustar(tr, k=k)
    bm = tr.assign(b=tr.esp.map(lb)).groupby("b").dur.median()
    m = medidas(te.esp.map(lb).map(bm).fillna(gm))
    curva[str(k)] = {x: round(float(v), 2) for x, v in m.items() if x in ("atraso_medio", "sobra_media", "erro_medio", "pct_atraso_30")}
res["curva_k_teste"] = curva

# ---------------- 7. Ocupação das salas (contexto), dias úteis 7h-19h
rr = r.copy()
rr["sala"] = rr.SALA.map(lambda s: (lambda m: int(m.group(1)) if m else None)(re.search(r"Sala\s*0?(\d+)", str(s))))
rr = rr[rr.sala.notna()]


def t(v):
    try:
        h, m, *_ = str(v).split(":"); return int(h) * 60 + int(m)
    except Exception:
        return np.nan


rr["a"] = rr.ENTRADA_SALA.map(t); rr["b"] = rr.TERMINO_PROC_CIRURGICO.map(t); rr = rr.dropna(subset=["a", "b"])
rr.loc[rr.b < rr.a, "b"] += 1440
rr["occ"] = (np.minimum(rr.b, 1140) - np.maximum(rr.a, 420)).clip(lower=0)
ww = rr[rr.data.dt.weekday < 5]
occ = ww.groupby(["data", "sala"]).occ.sum().clip(upper=720)
res["ocupacao_salas"] = dict(salas=int(rr.sala.nunique()), ocupacao_media_pct=round(float(100 * occ.mean() / 720), 1),
                             definicao="soma do tempo entre entrada na sala e fim do procedimento, entre 7h e 19h, dias úteis, por sala com ao menos uma cirurgia no dia")
json.dump(res, open(f"{OUT}/V15_resultados.json", "w"), indent=1, ensure_ascii=False)
print(json.dumps(res, indent=1, ensure_ascii=False))
```
