## Supplementary material for "How large is the error when surgical case duration is estimated from the history of the same type of procedure?": S1 Code: v19_indicadores.py

```
"""OPERA v19: indicadores complementares do teste temporal e comparação de quatro com cinco grupos.
Reutiliza literalmente a seleção, o agrupamento e as previsões de v18_analises.py (seções 1, 2 e 5).
Uso: python3 v19_indicadores.py BASE.pkl SAIDA_DIR. Saída apenas agregada."""
import sys, os, json, tempfile, numpy as np, pandas as pd
src = open(os.path.join(os.path.dirname(os.path.abspath(__file__)), "v18_analises.py"), encoding="utf-8").read()
parte12 = src.split("# ---------------- 3.")[0]
parte5 = "# ---------------- 5." + src.split("# ---------------- 5.")[1].split("def medidas")[0]
BASE, OUT = sys.argv[1], sys.argv[2]; os.makedirs(OUT, exist_ok=True)
ns = {}
sys.argv = ["x", BASE, tempfile.mkdtemp()]
exec(compile(parte12 + "\n" + parte5.replace("for k in (5, 7):", "for k in (4, 5, 7):"), "v18_analises", "exec"), ns)
te, prev = ns["te"], ns["prev"]
y = te.dur.values


def ind(q, idx=None):
    yy = y if idx is None else y[idx]; qq = q if idx is None else q[idx]
    e = qq - yy; a = np.abs(e)
    return {"eam": a.mean(), "erro_abs_mediano": np.median(a), "erro_abs_p90": np.percentile(a, 90),
            "pct_ate_15": 100 * (a <= 15).mean(), "pct_ate_30": 100 * (a <= 30).mean(),
            "pct_sub_30": 100 * (-e > 30).mean(), "pct_sup_30": 100 * (e > 30).mean(),
            "vies_medio": -e.mean()  # v32: bias = observed minus estimated (positive = underestimation); results saved before v32 used e.mean(), "horas_sub": np.clip(-e, 0, None).sum() / 60, "horas_sup": np.clip(e, 0, None).sum() / 60}


P = {k: v.values.astype(float) for k, v in prev.items()}
res = {"n_teste": int(len(te)), "pontual": {k: {m: round(float(v), 2) for m, v in ind(q).items()} for k, q in P.items()}}
rng = np.random.default_rng(4242); pt = te.groupby("paciente").indices; ch = list(pt)
PARES = {"g5_menos_padrao": ("grupos_k5", "padrao_unico"), "g5_menos_especialidade": ("grupos_k5", "especialidade"),
         "g5_menos_g7": ("grupos_k5", "grupos_k7"), "g5_menos_g4": ("grupos_k5", "grupos_k4")}
dif = {c: {} for c in PARES}
for _ in range(2000):
    idx = np.concatenate([pt[ch[i]] for i in rng.integers(0, len(ch), len(ch))])
    mm = {k: ind(q, idx) for k, q in P.items()}
    for c, (a, b) in PARES.items():
        for m in mm[a]: dif[c].setdefault(m, []).append(mm[a][m] - mm[b][m])
res["ic95"] = {c: {m: [round(float(np.percentile(v, 2.5)), 2), round(float(np.percentile(v, 97.5)), 2)] for m, v in d.items()} for c, d in dif.items()}
# composição de quatro grupos em relação a cinco (códigos públicos não necessários: só contagem de especialidades que mudam)
lb4, *_ = ns["ajustar"](ns["tr"], k=4); lb5, *_ = ns["ajustar"](ns["tr"], k=5)
res["k4_vs_k5"] = {"tabela_cruzada": pd.crosstab(lb5, lb4).to_dict()}
json.dump(res, open(f"{OUT}/V19_indicadores_complementares.json", "w"), indent=1, ensure_ascii=False)
print(json.dumps(res, indent=1, ensure_ascii=False))
```
