## Supplementary material for "How large is the error when surgical case duration is estimated from the history of the same type of procedure?": S1 Code: v20_cascata.py

```
"""OPERA v20: estimativa em cascata (procedimento, grupo de especialidades, mediana global).
Reutiliza literalmente a seleção, o agrupamento e as previsões de v18_analises.py (seções 1, 2 e 5) e acrescenta:
(a) escolha do mínimo de cirurgias por procedimento na validação interna (formação jul/2020 a jun/2021, avaliação jul a dez/2021);
(b) erros no teste de 2022 com intervalos de 95% (2.000 reamostragens pareadas por paciente, gerador 4242);
(c) resultados por tipo de agenda, por nível da cascata e por sala-dia; (d) cirurgias sem especialidade registrada.
Uso: python3 v20_cascata.py BASE.pkl SAIDA_DIR. Saída apenas agregada."""
import sys, os, json, tempfile, numpy as np, pandas as pd
src = open(os.path.join(os.path.dirname(os.path.abspath(__file__)), "v18_analises.py"), encoding="utf-8").read()
parte12 = src.split("# ---------------- 3.")[0]
parte5 = "# ---------------- 5." + src.split("# ---------------- 5.")[1].split("def medidas")[0]
BASE, OUT = sys.argv[1], sys.argv[2]; os.makedirs(OUT, exist_ok=True)
ns = {}; sys.argv = ["x", BASE, tempfile.mkdtemp()]
extra = '\nd["proc"] = rc.CD_PROCEDIMENTO_PRINC.values; d["agenda"] = rc.DS_CLASSIF_AGENDA.values; d["sala"] = rc.SALA.values\n'
exec(compile(parte12 + extra + parte5, "v18_analises", "exec"), ns)
d, tr, te, prev, ajustar = ns["d"], ns["tr"], ns["te"], ns["prev"], ns["ajustar"]
MCAND = (1, 2, 3, 5, 10, 20, 30)
res = {}


def cascata(form, alvo, m, nivel2):
    """procedimento com pelo menos m cirurgias na formação; depois o nível 2 (série alinhada a alvo)."""
    p = form.groupby("proc").dur.agg(["median", "size"]); p = p[p["size"] >= m]["median"]
    return alvo.proc.map(p).fillna(nivel2), alvo.proc.isin(p.index)


def eam(q, y): return float(np.abs(np.asarray(q) - np.asarray(y)).mean())


# (a) validação interna, sem 2022
f1 = d[d.data <= "2021-06-30"]; v1 = d[(d.data >= "2021-07-01") & (d.data <= "2021-12-31")].reset_index(drop=True)
lb, *_ = ajustar(f1); bm = f1.assign(b=f1.esp.map(lb)).groupby("b").dur.median(); g1 = f1.dur.median()
grp_v = v1.esp.map(lb).map(bm).fillna(g1)
vi = {"n_formacao": int(len(f1)), "n_validacao": int(len(v1)), "global": round(eam(np.full(len(v1), g1), v1.dur), 2),
      "grupos_k5": round(eam(grp_v, v1.dur), 2), "cascata_por_m": {}, "procedimento_global_por_m": {}}
for m in MCAND:
    q, _ = cascata(f1, v1, m, grp_v); vi["cascata_por_m"][str(m)] = round(eam(q, v1.dur), 2)
    q, _ = cascata(f1, v1, m, pd.Series(g1, index=v1.index)); vi["procedimento_global_por_m"][str(m)] = round(eam(q, v1.dur), 2)
MSTAR = int(min(vi["cascata_por_m"], key=lambda k: (vi["cascata_por_m"][k], int(k))))
vi["m_escolhido"] = MSTAR; res["validacao_interna_cascata"] = vi

# (b) teste de 2022 com o m escolhido
gm = tr.dur.median(); am = tr.groupby("esp").dur.median()
prev["cascata"], cob = cascata(tr, te, MSTAR, prev["grupos_k5"])
prev["procedimento_global"], _ = cascata(tr, te, MSTAR, prev["padrao_unico"])
prev["procedimento_especialidade"], _ = cascata(tr, te, MSTAR, prev["especialidade"])
nivel = np.where(cob.values, "procedimento", np.where(te.grupo_tr.notna().values, "grupo", "global"))
res["cobertura_niveis"] = {k: int(v) for k, v in pd.Series(nivel).value_counts().items()}
y = te.dur.values


def ind(q, idx=None):
    yy = y if idx is None else y[idx]; qq = np.asarray(q) if idx is None else np.asarray(q)[idx]
    e = qq - yy; a = np.abs(e)
    return {"eam": a.mean(), "sub": np.clip(-e, 0, None).mean(), "sup": np.clip(e, 0, None).mean(), "erro_abs_mediano": np.median(a),
            "erro_abs_p90": np.percentile(a, 90), "pct_ate_15": 100 * (a <= 15).mean(), "pct_ate_30": 100 * (a <= 30).mean(),
            "pct_sub_30": 100 * (-e > 30).mean(), "pct_sup_30": 100 * (e > 30).mean(), "vies_medio": -e.mean()  # v32: bias = observed minus estimated (positive = underestimation); results saved before v32 used e.mean(),
            "horas_sub": np.clip(-e, 0, None).sum() / 60, "horas_sup": np.clip(e, 0, None).sum() / 60}


P = {k: np.asarray(v, dtype=float) for k, v in prev.items()}
r2 = lambda dd: {k: round(float(v), 2) for k, v in dd.items()}
res["pontual"] = {k: r2(ind(q)) for k, q in P.items()}
res["arredondado_30"] = {k: r2(ind(np.ceil(P[k] / 30) * 30)) for k in ("padrao_unico", "grupos_k5", "cascata")}
ag = te.agenda.values; estratos = [a for a in ["Eletiva", "Urgência", "Emergência", "Internado / Encaixe"] if (ag == a).any()]
sem_hist = ~cob.values
PARES = {"cascata_menos_padrao": ("cascata", "padrao_unico"), "cascata_menos_g5": ("cascata", "grupos_k5"),
         "cascata_menos_especialidade": ("cascata", "especialidade"), "cascata_menos_proc_global": ("cascata", "procedimento_global"),
         "cascata_menos_proc_especialidade": ("cascata", "procedimento_especialidade"), "g5_menos_padrao": ("grupos_k5", "padrao_unico")}
rng = np.random.default_rng(4242); pt = te.groupby("paciente").indices; ch = list(pt)
dif = {c: {} for c in PARES}; dif_e = {a: {"cascata_menos_padrao": [], "g5_menos_padrao": [], "cascata_menos_g5": []} for a in estratos}
dif_f = {"g5_menos_padrao": []}
for _ in range(2000):
    idx = np.concatenate([pt[ch[i]] for i in rng.integers(0, len(ch), len(ch))])
    mm = {k: ind(q, idx) for k, q in P.items()}
    for c, (a, b) in PARES.items():
        for mt in mm[a]: dif[c].setdefault(mt, []).append(mm[a][mt] - mm[b][mt])
    for a_ in estratos:
        s = idx[ag[idx] == a_]
        E = {k: np.abs(P[k][s] - y[s]).mean() for k in ("cascata", "grupos_k5", "padrao_unico")}
        dif_e[a_]["cascata_menos_padrao"].append(E["cascata"] - E["padrao_unico"]); dif_e[a_]["g5_menos_padrao"].append(E["grupos_k5"] - E["padrao_unico"])
        dif_e[a_]["cascata_menos_g5"].append(E["cascata"] - E["grupos_k5"])
    s = idx[sem_hist[idx]]
    dif_f["g5_menos_padrao"].append(np.abs(P["grupos_k5"][s] - y[s]).mean() - np.abs(P["padrao_unico"][s] - y[s]).mean())
pc = lambda v: [round(float(np.percentile(v, 2.5)), 2), round(float(np.percentile(v, 97.5)), 2)]
res["ic95"] = {c: {mt: pc(v) for mt, v in dd.items()} for c, dd in dif.items()}
res["por_agenda"] = {a: {"n": int((ag == a).sum()), **{k: round(eam(P[k][ag == a], y[ag == a]), 2) for k in ("padrao_unico", "grupos_k5", "cascata")},
                         "ic95": {c: pc(v) for c, v in dif_e[a].items()}} for a in estratos}
res["por_nivel"] = {nv: {"n": int((nivel == nv).sum()), **{k: round(eam(P[k][nivel == nv], y[nivel == nv]), 2) for k in ("padrao_unico", "grupos_k5", "cascata")}}
                    for nv in ("procedimento", "grupo", "global")}
res["sem_historico_procedimento"] = {"n": int(sem_hist.sum()), "padrao_unico": round(eam(P["padrao_unico"][sem_hist], y[sem_hist]), 2),
                                     "grupos_k5": round(eam(P["grupos_k5"][sem_hist], y[sem_hist]), 2), "ic95_g5_menos_padrao": pc(dif_f["g5_menos_padrao"])}
# (c) sala-dia
sd = pd.DataFrame({"sala": te.sala.values, "dia": te.data.dt.date.values, "y": y, **{k: P[k] for k in ("padrao_unico", "grupos_k5", "cascata")}})
sd = sd.groupby(["sala", "dia"]).sum(numeric_only=True)
rs = {"salas_dia": int(len(sd)), "cirurgias_por_sala_dia": round(float(len(te) / len(sd)), 2)}
for k in ("padrao_unico", "grupos_k5", "cascata"):
    a = (sd[k] - sd.y).abs(); rs[k] = {"eam_min": round(float(a.mean()), 2), "erro_relativo_mediano_pct": round(float(100 * (a / sd.y).median()), 2),
                                       "pct_sala_dia_ate_60": round(float(100 * (a <= 60).mean()), 2)}
rng2 = np.random.default_rng(4243); difs = {"cascata_menos_padrao": [], "g5_menos_padrao": []}; A = {k: (sd[k] - sd.y).abs().values for k in ("padrao_unico", "grupos_k5", "cascata")}
for _ in range(2000):
    i = rng2.integers(0, len(sd), len(sd))
    difs["cascata_menos_padrao"].append(A["cascata"][i].mean() - A["padrao_unico"][i].mean()); difs["g5_menos_padrao"].append(A["grupos_k5"][i].mean() - A["padrao_unico"][i].mean())
rs["ic95"] = {c: pc(v) for c, v in difs.items()}; res["sala_dia"] = rs
# (d) cirurgias realizadas em 2022 sem especialidade registrada (fora do conjunto analítico)
r = ns["r"]; se = r[r.DS_AREA_ATUACAO.isna() & r.NR_MIN_DURACAO_REAL.notna()]
se = se[(se.NR_MIN_DURACAO_REAL > 0) & (se.NR_MIN_DURACAO_REAL <= 1000) & (se.data >= "2022-01-01")]
se = pd.DataFrame({"proc": se.CD_PROCEDIMENTO_PRINC.values, "dur": se.NR_MIN_DURACAO_REAL.astype(float).values})
qse, cse = cascata(tr, se, MSTAR, pd.Series(gm, index=se.index))
res["sem_especialidade_2022"] = {"n": int(len(se)), "cobertura_procedimento_pct": round(float(100 * cse.mean()), 2),
                                 "padrao_unico": round(eam(np.full(len(se), gm), se.dur), 2), "procedimento_global": round(eam(qse, se.dur), 2)}
res["parametros"] = {"m_candidatos": list(MCAND), "m_escolhido": MSTAR, "regra": "menor erro absoluto médio na validação interna; empate, menor m",
                     "procedimentos_com_referencia": int((tr.groupby("proc").size() >= MSTAR).sum()), "procedimentos_formacao": int(tr.proc.nunique()),
                     "mediana_global_formacao": float(gm)}
json.dump(res, open(f"{OUT}/V20_cascata.json", "w"), indent=1, ensure_ascii=False)
print(json.dumps({k: res[k] for k in ("validacao_interna_cascata", "parametros", "cobertura_niveis", "por_agenda", "por_nivel", "sem_historico_procedimento", "sala_dia", "sem_especialidade_2022")}, indent=1, ensure_ascii=False))
print(pd.DataFrame(res["pontual"]).T.round(1).to_string())
for c in res["ic95"]: print(c, {k: res["ic95"][c][k] for k in ("eam", "sub", "sup", "pct_ate_30")})
```
