## Supplementary material for "How large is the error when surgical case duration is estimated from the history of the same type of procedure?": S1 Code: v20_figuras.py

```
"""Figuras da v18 e v19 (mesmos resultados) (cinco grupos como configuração principal). Uso: python3 v18_figuras.py RESULTADOS FIGURAS"""
import sys, json, pandas as pd, matplotlib
matplotlib.use("Agg"); import matplotlib.pyplot as plt
from matplotlib.patches import FancyBboxPatch
R, F = sys.argv[1], sys.argv[2]
plt.rcParams.update({"font.family": "DejaVu Sans", "font.size": 9})
INK, SUB, AZ, AZC, LAR = "#1b1b1b", "#5a5a5a", "#2a6fb0", "#e8f0fa", "#d9822b"
COR = {"A": "#2a6fb0", "B": "#d9822b", "C": "#3c9d5d", "D": "#b8433c", "E": "#7b5ea7"}
res = json.load(open(f"{R}/V18_resultados.json", encoding="utf-8"))
cas = json.load(open(f"{R}/V20_cascata.json", encoding="utf-8"))
n = lambda v: f"{v:,}".replace(",", ".")


def salvar(fig, nome):
    for ext in ("png", "tif"):
        kw = dict(dpi=300, bbox_inches="tight", facecolor="white")
        if ext == "tif": kw["pil_kwargs"] = {"compression": "tiff_lzw"}
        fig.savefig(f"{F}/{nome}.{ext}", **kw)
    plt.close(fig)


# Fig 1: mapa do estudo
s, tr = res["selecao"], res["tempo_reservado"]
fig, ax = plt.subplots(figsize=(7.4, 3.6)); ax.axis("off"); ax.set_xlim(0, 16); ax.set_ylim(0, 7.4)
caixas = [
    ("2.1 Dados", f"Sistema de informação\njul/2020 a dez/2022\n{n(s['agendamentos_na_janela_bruto'])} agendamentos\n({n(s['duplicados_identicos_removidos'])} duplicados)"),
    ("2.2 Seleção", f"Cirurgias realizadas\ncom especialidade\ne duração válidas\n{n(s['conjunto_analitico'])} cirurgias"),
    ("2.3 Algoritmo 1", f"Jul/2020 a dez/2021\n{n(tr['n_treino'])} cirurgias\nNível 1: 5 grupos\nNível 2: {cas['parametros']['procedimentos_formacao']}\nprocedimentos"),
    ("2.4 Teste", f"Cirurgias de 2022\n{n(tr['n_teste'])} cirurgias\nduração estimada\nx observada"),
]
for i, (t, c) in enumerate(caixas):
    x = 0.15 + i * 4.0
    ax.add_patch(FancyBboxPatch((x, 2.9), 3.5, 3.6, boxstyle="round,pad=0.04,rounding_size=0.18", fc=AZC if i != 3 else "#fdf0e3", ec=AZ if i != 3 else LAR, lw=1.4))
    ax.text(x + 1.75, 6.05, t, ha="center", va="center", fontsize=9.2, weight="bold", color=INK)
    ax.text(x + 1.75, 4.25, c, ha="center", va="center", fontsize=7.6, color=INK, linespacing=1.35)
    if i < 3: ax.annotate("", (x + 3.95, 4.7), (x + 3.55, 4.7), arrowprops=dict(arrowstyle="-|>", color=SUB, lw=1.2))
ax.add_patch(FancyBboxPatch((2.15, 0.05), 11.5, 2.45, boxstyle="round,pad=0.04,rounding_size=0.18", fc="#f4f4f2", ec="#b5b5b0", lw=1))
ax.text(7.9, 1.27, "2.5 Verificações do método\nA função objetivo se repete nas execuções?\nOs grupos se mantêm com outros pacientes e em 2022?\nO resultado muda quando as escolhas do método mudam?", ha="center", va="center", fontsize=7.8, color=SUB, linespacing=1.4)
ax.annotate("", (7.9, 2.88), (7.9, 2.55), arrowprops=dict(arrowstyle="-", color="#b5b5b0", lw=1, ls="--"))
salvar(fig, "Fig1_mapa_v20")

# Fig 2: especialidades no espaço duração x UTI
t = pd.read_csv(f"{R}/V18_tabela_especialidades.csv")
fig, ax = plt.subplots(figsize=(6.6, 4.4))
for _, r in t.iterrows():
    ax.scatter(r.d, r.u, s=max(18, r.n / 6), color=COR[r.grupo] if r.ajuste else "white", edgecolor=COR[r.grupo], lw=1.3, alpha=.85, zorder=3)
    deslocamento = {"E11": (-23, 9), "E13": (5, -11), "E02": (6, 11), "E04": (6, -10)}.get(r.codigo, (5, 4))
    ax.annotate(r.codigo, (r.d, r.u), xytext=deslocamento, textcoords="offset points", fontsize=7, color=SUB)
for G, c in COR.items():
    ax.scatter([], [], color=c, s=40, label=f"Grupo {G}")
ax.legend(frameon=False, fontsize=7.5, ncol=5, loc="upper center", bbox_to_anchor=(0.5, 1.10))
ax.set_xlabel("Duração típica da cirurgia na especialidade (mediana, minutos)")
ax.set_ylabel("Encaminhamento à UTI registrado (%)")
for sp in ("top", "right"): ax.spines[sp].set_visible(False)
ax.grid(alpha=.25)
salvar(fig, "Fig2_grupos_v20")

# Fig 3: subestimação, superestimação e erro absoluto por grupo; erros de estimativa, não atrasos reais
p = pd.read_csv(f"{R}/V18_tempo_reservado_por_grupo.csv").sort_values("grupo")
p["eam_padrao"] = p.atraso_padrao + p.sobra_padrao; p["eam_grupo"] = p.atraso_grupo + p.sobra_grupo
fig, axs = plt.subplots(1, 3, figsize=(7.3, 3.9), sharey=True)
y = range(len(p))
for ax, (a, b, tt) in zip(axs, [("atraso_padrao", "atraso_grupo", "Subestimação média (min)"), ("sobra_padrao", "sobra_grupo", "Superestimação média (min)"), ("eam_padrao", "eam_grupo", "Erro absoluto médio (min)")]):
    for i, (_, r) in enumerate(p.iterrows()):
        ax.plot([r[a], r[b]], [i, i], color="#c9c9c4", lw=2, zorder=1)
    ax.scatter(p[a], y, color="#9a9a94", s=36, zorder=2, label="Mediana global")
    ax.scatter(p[b], y, color=AZ, s=36, zorder=3, label="Mediana do grupo")
    ax.set_title(tt, fontsize=9, loc="left"); ax.grid(axis="x", alpha=.25)
    for sp in ("top", "right"): ax.spines[sp].set_visible(False)
axs[0].set_yticks(list(y)); axs[0].set_yticklabels([f"{g}\n(n = {n(k)})" for g, k in zip(p.grupo, p.n)])
axs[0].invert_yaxis(); axs[0].legend(frameon=False, fontsize=7.5, ncol=2, loc="lower left", bbox_to_anchor=(0, 1.10))
fig.tight_layout()
salvar(fig, "Fig3_erros_v20")

# Fig 4: erro absoluto médio por tipo de agenda e por sala-dia
CORE = {"padrao_unico": ("Mediana global", "#7a7a74"), "grupos_k5": ("Nível 1: grupos", AZ), "cascata": ("Nível 2: cascata", LAR)}
pa = cas["por_agenda"]; pt = cas["pontual"]
linhas = [("Todas", len_te := sum(v["n"] for v in pa.values()), {k: pt[k]["eam"] for k in CORE})] + \
         [(a, v["n"], {k: v[k] for k in CORE}) for a, v in pa.items()]
fig, ax = plt.subplots(figsize=(7.2, 4.6))
h = 0.26
for i, (rot, nn, vals) in enumerate(linhas):
    for j, (k, (lab, cor)) in enumerate(CORE.items()):
        yv = i + (j - 1) * h
        ax.barh(yv, vals[k], height=h - 0.03, color=cor, label=lab if i == 0 else None)
        ax.text(vals[k] + 1.5, yv, f"{vals[k]:.1f}".replace(".", ","), va="center", fontsize=7, color=INK)
ax.set_yticks(range(len(linhas))); ax.set_yticklabels([f"{r}\n(n = {n(c)})" for r, c, _ in linhas], fontsize=8)
ax.invert_yaxis(); ax.set_xlabel("Erro absoluto médio por cirurgia em 2022 (minutos)")
ax.legend(frameon=False, fontsize=7.5, ncol=3, loc="lower left", bbox_to_anchor=(0, 1.01))
for sp in ("top", "right"): ax.spines[sp].set_visible(False)
ax.grid(axis="x", alpha=.25); ax.set_xlim(0, max(max(v.values()) for _, _, v in linhas) * 1.12)
fig.tight_layout(); salvar(fig, "Fig4_agenda_v20")
print("ok")
```
