## Supplementary material for "How large is the error when surgical case duration is estimated from the history of the same type of procedure?": S1 Code: v25_analises.py

```
"""OPERA v25: analises complementares solicitadas na revisao do orientador.
Reutiliza literalmente a selecao, o agrupamento e as previsoes de v18_analises.py e v20_cascata.py e acrescenta:
(a) referencia procedimento x cirurgiao e encolhimento (Eq 3), com parametros escolhidos na validacao interna;
(b) erro segundo o volume historico do procedimento; (c) quantis do historico (0,5 a 0,8);
(d) exclusao de abril e maio de 2022; (e) reamostragem por cirurgiao; (f) caracteristicas dos periodos e das excluidas;
(g) perfil dos tipos de agenda. Mesmas 2.000 reamostragens por paciente (gerador 4242) de v20_cascata.py.
Uso: python3 v25_analises.py BASE.pkl SAIDA_DIR. Saida apenas agregada; identificadores de cirurgiao nao sao gravados."""
import sys, os, json, tempfile, numpy as np, pandas as pd
src = open(os.path.join(os.path.dirname(os.path.abspath(__file__)), "v18_analises.py"), encoding="utf-8").read()
parte12 = src.split("# ---------------- 3.")[0]
parte5 = "# ---------------- 5." + src.split("# ---------------- 5.")[1].split("def medidas")[0]
BASE, OUT = sys.argv[1], sys.argv[2]; os.makedirs(OUT, exist_ok=True)
ns = {}; sys.argv = ["x", BASE, tempfile.mkdtemp()]
extra = ('\nd["proc"] = rc.CD_PROCEDIMENTO_PRINC.values; d["agenda"] = rc.DS_CLASSIF_AGENDA.values; d["sala"] = rc.SALA.values'
         '\nd["cir"] = pd.factorize(rc.NM_CIRURGIAO.values)[0]\n')
exec(compile(parte12 + extra + parte5, "v18_analises", "exec"), ns)
d, tr, te, prev, ajustar, r = ns["d"], ns["tr"], ns["te"], ns["prev"], ns["ajustar"], ns["r"]
MCAND = (1, 2, 3, 5, 10, 20, 30); LCAND = (0, 1, 2, 5, 10, 20, 50, 100); QS = (0.5, 0.6, 0.7, 0.8)
res = {}
eam = lambda q, y: float(np.abs(np.asarray(q, float) - np.asarray(y, float)).mean())


def cascata(form, alvo, m, nivel2):
    p = form.groupby("proc").dur.agg(["median", "size"]); p = p[p["size"] >= m]["median"]
    return alvo.proc.map(p).fillna(nivel2), alvo.proc.isin(p.index)


def par(form, alvo, m, base):
    k = form.groupby(["proc", "cir"]).dur.agg(["median", "size"]); k = k[k["size"] >= m]["median"]
    chave = pd.MultiIndex.from_arrays([alvo.proc.values, alvo.cir.values])
    v = pd.Series(k.reindex(chave).values, index=alvo.index)
    return v.fillna(base), v.notna()


def encolh(form, alvo, lam, grupo_alvo):
    s = form.groupby("proc").dur.agg(["median", "size"])
    n = alvo.proc.map(s["size"]).fillna(0).values; P = alvo.proc.map(s["median"]).values; T = np.asarray(grupo_alvo, float)
    out = np.where(n > 0, (n * np.nan_to_num(P) + lam * T) / (n + lam) if lam > 0 else np.nan_to_num(P), T)
    return pd.Series(np.where(n > 0, out, T), index=alvo.index)


def quantil(form, alvo, q, lb_alvo, lb_form):
    pq = form.groupby("proc").dur.quantile(q); gq = form.assign(b=lb_form).groupby("b").dur.quantile(q); g0 = form.dur.quantile(q)
    return alvo.proc.map(pq).fillna(pd.Series(lb_alvo, index=alvo.index).map(gq)).fillna(g0)


# (a) validacao interna, sem 2022 (mesma divisao de v20_cascata.py)
f1 = d[d.data <= "2021-06-30"]; v1 = d[(d.data >= "2021-07-01") & (d.data <= "2021-12-31")].reset_index(drop=True)
lb, *_ = ajustar(f1); bm = f1.assign(b=f1.esp.map(lb)).groupby("b").dur.median(); g1 = f1.dur.median()
grp_v = v1.esp.map(lb).map(bm).fillna(g1)
hier_v, _ = cascata(f1, v1, 1, grp_v)
vi = {"hierarquica_m1": round(eam(hier_v, v1.dur), 2), "par_por_m": {}, "encolhimento_por_lambda": {}}
for m in MCAND:
    q, _ = par(f1, v1, m, hier_v); vi["par_por_m"][str(m)] = round(eam(q, v1.dur), 2)
for lam in LCAND:
    vi["encolhimento_por_lambda"][str(lam)] = round(eam(encolh(f1, v1, lam, grp_v), v1.dur), 2)
MPAR = int(min(vi["par_por_m"], key=lambda k: (vi["par_por_m"][k], int(k))))
LAM = int(min(vi["encolhimento_por_lambda"], key=lambda k: (vi["encolhimento_por_lambda"][k], int(k))))
vi["m_par_escolhido"], vi["lambda_escolhido"] = MPAR, LAM; res["validacao_interna"] = vi

# (b) teste de 2022
prev["cascata"], cob = cascata(tr, te, 1, prev["grupos_k5"])
prev["procedimento_global"], _ = cascata(tr, te, 1, prev["padrao_unico"])
prev["procedimento_cirurgiao"], cob_par = par(tr, te, MPAR, prev["cascata"])
prev["encolhimento"] = encolh(tr, te, LAM, prev["grupos_k5"])
lb_tr, *_ = ajustar(tr)
for q in QS: prev[f"quantil_{int(q*100)}"] = quantil(tr, te, q, te.esp.map(lb_tr).values, tr.esp.map(lb_tr).values)
y = te.dur.values; P = {k: np.asarray(v, float) for k, v in prev.items()}


def ind(q, idx=None):
    yy = y if idx is None else y[idx]; qq = q if idx is None else q[idx]; e = qq - yy; a = np.abs(e)
    return {"eam": a.mean(), "sub": np.clip(-e, 0, None).mean(), "sup": np.clip(e, 0, None).mean(), "erro_abs_mediano": np.median(a),
            "pct_sub_30": 100 * (-e > 30).mean(), "horas_sub": np.clip(-e, 0, None).sum() / 60}


res["pontual"] = {k: {kk: round(float(vv), 4) for kk, vv in ind(q).items()} for k, q in P.items()}
res["cobertura"] = {"procedimento": int(cob.sum()), "par_procedimento_cirurgiao": int(cob_par.sum()), "n_teste": int(len(te))}
# reamostragem por paciente: mesma sequencia de v20_cascata.py
abrmai = te.data.dt.month.isin([4, 5]).values
C = {"hier_menos_global": ("cascata", "padrao_unico"), "procglobal_menos_global": ("procedimento_global", "padrao_unico"),
     "hier_menos_procglobal": ("cascata", "procedimento_global"), "g5_menos_especialidade": ("grupos_k5", "especialidade"),
     "par_menos_hier": ("procedimento_cirurgiao", "cascata"), "encolh_menos_hier": ("encolhimento", "cascata")}
rng = np.random.default_rng(4242); pt = te.groupby("paciente").indices; ch = list(pt)
dif = {c: [] for c in C}; dsub = {c: [] for c in ("par_menos_hier", "encolh_menos_hier")}; dsem = {c: [] for c in ("hier_menos_global", "procglobal_menos_global", "hier_menos_procglobal")}
A = {k: np.abs(P[k] - y) for k in P}
for _ in range(2000):
    idx = np.concatenate([pt[ch[i]] for i in rng.integers(0, len(ch), len(ch))])
    for c, (a, b) in C.items(): dif[c].append(A[a][idx].mean() - A[b][idx].mean())
    for c in dsub:
        a, b = C[c]; dsub[c].append(np.clip(y[idx] - P[a][idx], 0, None).mean() - np.clip(y[idx] - P[b][idx], 0, None).mean())
    s = idx[~abrmai[idx]]
    for c in dsem: a, b = C[c]; dsem[c].append(A[a][s].mean() - A[b][s].mean())
pc = lambda v: [round(float(np.percentile(v, 2.5)), 4), round(float(np.percentile(v, 97.5)), 4)]
res["ic95_paciente"] = {c: pc(v) for c, v in dif.items()}
res["ic95_subestimacao_paciente"] = {c: pc(v) for c, v in dsub.items()}
sem = ~abrmai
res["sem_abril_maio"] = {"n": int(sem.sum()), **{k: round(eam(P[k][sem], y[sem]), 2) for k in ("padrao_unico", "cascata", "procedimento_global")},
                         "ic95": {c: pc(v) for c, v in dsem.items()}}
# (e) reamostragem por cirurgiao
rng3 = np.random.default_rng(4244); pc_ = te.groupby("cir").indices; chc = list(pc_); difc = {c: [] for c in C}
for _ in range(2000):
    idx = np.concatenate([pc_[chc[i]] for i in rng3.integers(0, len(chc), len(chc))])
    for c, (a, b) in C.items(): difc[c].append(A[a][idx].mean() - A[b][idx].mean())
res["ic95_cirurgiao"] = {c: pc(v) for c, v in difc.items()}
res["cirurgioes"] = {"conjunto_analitico": int(d.cir.nunique()), "teste": int(te.cir.nunique()), "desenvolvimento": int(tr.cir.nunique())}
# (b2) volume historico do procedimento
npc = te.proc.map(tr.groupby("proc").size()).fillna(0).values
faixas = [("0", npc == 0), ("1", npc == 1), ("2-4", (npc >= 2) & (npc <= 4)), ("5-19", (npc >= 5) & (npc <= 19)), (">=20", npc >= 20)]
res["volume"] = {f: {"procedimentos": int(te.proc[m].nunique()), "cirurgias": int(m.sum()), "pct": round(100 * m.mean(), 1),
                     "eam_hier": round(eam(P["cascata"][m], y[m]), 1), "eam_encolh": round(eam(P["encolhimento"][m], y[m]), 1),
                     "eam_global": round(eam(P["padrao_unico"][m], y[m]), 1)} for f, m in faixas}
# (f) caracteristicas dos periodos e das excluidas sem especialidade
w = ns["w"]; real = w[w.DS_STATUS_CIRURGIA == "Realizada"]; exc = real[real.DS_AREA_ATUACAO.isna()]
exc_d = exc[(exc.NR_MIN_DURACAO_REAL > 0) & (exc.NR_MIN_DURACAO_REAL <= 1000)].NR_MIN_DURACAO_REAL.astype(float)
def carac(dur, uti, esp, proc, ag, n):
    q = np.percentile(dur, [25, 50, 75]); a = pd.Series(ag).value_counts()
    return {"n": int(n), "n_com_duracao": int(len(dur)), "dur_mediana": float(q[1]), "dur_p25": float(q[0]), "dur_p75": float(q[2]),
            "uti_pct": round(100 * float(np.mean(uti)), 1), "especialidades": (int(pd.Series(esp).nunique()) if esp is not None else None),
            "procedimentos": int(pd.Series(proc).nunique()), "agenda": {k: [int(v), round(100 * v / n, 1)] for k, v in a.items()}}
res["tabela3"] = {"desenvolvimento": carac(tr.dur, tr.uti, tr.esp, tr.proc, tr.agenda, len(tr)),
                  "teste": carac(te.dur, te.uti, te.esp, te.proc, te.agenda, len(te)),
                  "excluidas_sem_especialidade": carac(exc_d, exc.ENCAMINHAMENTO_UTI.notna(), None, exc.CD_PROCEDIMENTO_PRINC, exc.DS_CLASSIF_AGENDA, len(exc))}
res["tabela3"]["teste"]["especialidades_novas"] = int(len(set(te.esp) - set(tr.esp)))
res["corte_duracao"] = {"analitico_entre_600_e_1000": int(((d.dur > 600) & (d.dur <= 1000)).sum()), "acima_1000_excluidas": int(ns["f"]["acima_limite"])}
# (g) perfil por tipo de agenda no teste
res["perfil_agenda"] = {a: {"n": int((te.agenda == a).sum()), "pct_com_historico": round(100 * float(cob[te.agenda == a].mean()), 1),
                            "procedimentos": int(te.proc[te.agenda == a].nunique()),
                            "dur_mediana": float(te.dur[te.agenda == a].median()), "dur_p25": float(te.dur[te.agenda == a].quantile(.25)),
                            "dur_p75": float(te.dur[te.agenda == a].quantile(.75)),
                            "eam_hier": round(eam(P["cascata"][(te.agenda == a).values], y[(te.agenda == a).values]), 1)}
                        for a in te.agenda.unique()}
res["parametros"] = {"m_procedimento": 1, "m_par_candidatos": list(MCAND), "lambda_candidatos": list(LCAND), "quantis": list(QS),
                     "bootstrap": "2000 reamostragens por chave de paciente, gerador 4242 (mesma sequencia de v20_cascata.py); por cirurgiao, gerador 4244",
                     "ambiente": {"python": sys.version.split()[0], "numpy": np.__version__, "pandas": pd.__version__,
                                  "sklearn": __import__("sklearn").__version__}}
json.dump(res, open(f"{OUT}/V25_analises.json", "w"), indent=1, ensure_ascii=False)
print(json.dumps(res, indent=1, ensure_ascii=False))
```
