## Supplementary material for "How large is the error when surgical case duration is estimated from the history of the same type of procedure?": S1 Code: v25_figuras.py

```
"""Figuras 1 a 3 da v25 (PLOS ONE: TIFF LZW, 600 dpi, largura <= 7,5 pol.). Uso: python3 v25_figuras.py RESULTADOS TABELA_S1.xlsx SAIDA"""
import sys, json, pandas as pd, numpy as np, matplotlib
matplotlib.use("Agg"); import matplotlib.pyplot as plt
from matplotlib.patches import FancyBboxPatch
R, S1, F = sys.argv[1:4]
plt.rcParams.update({"font.family": "DejaVu Sans", "font.size": 8})
INK, GR, AZ, AZC, LA, LAC = "#1b1b1b", "#6b6b6b", "#1f5a8a", "#e8f0f8", "#c0601f", "#fbeee4"
v20 = json.load(open(f"{R}/V20_cascata.json")); v25 = json.load(open(f"{R}/V25_analises.json"))
fmt = lambda x, d=1: f"{x:,.{d}f}".replace(",", "X").replace(".", ",").replace("X", ".")
def salvar(fig, nome):
    fig.savefig(f"{F}/{nome}.tif", dpi=600, facecolor="white", pil_kwargs={"compression": "tiff_lzw"})
    fig.savefig(f"{F}/{nome}.png", dpi=200, facecolor="white"); plt.close(fig)

# ---------- Fig 1
fig = plt.figure(figsize=(7.0, 7.6))
ax = fig.add_axes([0, 0.30, 1, 0.70]); ax.axis("off"); ax.set_xlim(0, 100); ax.set_ylim(0, 100)
def caixa(x, y, w, h, txt, fc="#f2f2f2", ec="#8a8a8a", bold=False, fs=7.5):
    ax.add_patch(FancyBboxPatch((x, y), w, h, boxstyle="round,pad=0.4,rounding_size=1.2", fc=fc, ec=ec, lw=0.8))
    ax.text(x + w / 2, y + h / 2, txt, ha="center", va="center", fontsize=fs, color=INK, fontweight="bold" if bold else "normal", linespacing=1.35)
def seta(x1, y1, x2, y2): ax.annotate("", (x2, y2), (x1, y1), arrowprops=dict(arrowstyle="-|>", color="#555", lw=0.8))
ax.text(1, 98, "A", fontsize=10, fontweight="bold")
caixa(26, 89, 40, 7, "Agendamentos registrados, jul/2020 a dez/2022\nn = 33.019")
caixa(72, 82, 26, 9, "Excluídos\nRegistros duplicados: 84\nNão realizados: 4.932", fc="white")
caixa(26, 77, 40, 7, "Cirurgias realizadas, após deduplicação\nn = 28.003")
caixa(72, 69.5, 26, 10, "Excluídas\nSem especialidade: 14.287\n(4.885 de 2022 analisadas\nem sensibilidade)", fc="white")
caixa(26, 65, 40, 7, "Cirurgias realizadas com especialidade registrada\nn = 13.716")
for y1, y2 in ((89, 84), (77, 72)): seta(46, y1, 46, y2)
for y in (86.5, 74.5): ax.plot([46, 72], [y, y], color="#555", lw=0.8)
caixa(8, 51, 30, 7, "Jul/2020 a dez/2021\nn = 7.978", fc=AZC, ec=AZ)
caixa(56, 51, 30, 7, "Jan a dez/2022\nn = 5.738", fc=LAC, ec=LA)
ax.plot([46, 46], [65, 61.5], color="#555", lw=0.8); ax.plot([23, 71], [61.5, 61.5], color="#555", lw=0.8)
seta(23, 61.5, 23, 58.5); seta(71, 61.5, 71, 58.5)
caixa(8, 37, 30, 9, "Excluídas\nDuração ausente: 108\nDuração ≤ 0 ou > 1.000 min: 16", fc="white")
caixa(56, 37, 30, 9, "Excluídas\nDuração ausente: 950\nDuração ≤ 0 ou > 1.000 min: 21", fc="white")
seta(23, 51, 23, 46.5); seta(71, 51, 71, 46.5)
caixa(8, 17, 30, 13, "Conjunto de desenvolvimento\nn = 7.854 cirurgias\n21 especialidades\n427 procedimentos", fc=AZC, ec=AZ)
caixa(56, 17, 30, 13, "Conjunto de teste\nn = 4.767 cirurgias\nreferências fixas,\nsem novo ajuste", fc=LAC, ec=LA)
seta(23, 37, 23, 30.5); seta(71, 37, 71, 30.5); seta(38.8, 23.5, 55.2, 23.5); ax.text(47, 25.2, "referências", ha="center", fontsize=6.5, color=GR)
ax.text(8, 10, "Total analítico: 12.621 cirurgias; 9.995 chaves de paciente; 22 especialidades.", fontsize=6.8, color=GR)
bx = fig.add_axes([0.13, 0.07, 0.84, 0.20]); bx.set_xlim(pd.Timestamp("2020-07-01"), pd.Timestamp("2023-01-01")); bx.set_ylim(0, 2.2)
fig.text(0.01, 0.285, "B", fontsize=10, fontweight="bold")
def barra(y, a, b, txt, fc, ec):
    bx.barh(y, pd.Timestamp(b) - pd.Timestamp(a), left=pd.Timestamp(a), height=0.55, color=fc, edgecolor=ec, lw=0.8)
    bx.text(pd.Timestamp(a) + (pd.Timestamp(b) - pd.Timestamp(a)) / 2, y, txt, ha="center", va="center", fontsize=6.8)
barra(1.6, "2020-07-01", "2021-06-30", "Ajuste interno", AZC, AZ); barra(1.6, "2021-07-01", "2021-12-31", "Validação\ninterna", "#cfe0f0", AZ)
barra(0.6, "2020-07-01", "2021-12-31", "Período de desenvolvimento", AZC, AZ); barra(0.6, "2022-01-01", "2022-12-31", "Teste temporal (2022)", LAC, LA)
bx.set_yticks([1.6, 0.6]); bx.set_yticklabels(["Escolha de\nparâmetros", "Avaliação\nprincipal"], fontsize=6.8)
ticks = pd.to_datetime(["2020-07-01", "2021-01-01", "2021-07-01", "2022-01-01", "2022-07-01", "2023-01-01"])
bx.set_xticks(ticks); bx.set_xticklabels(["jul/2020", "jan/2021", "jul/2021", "jan/2022", "jul/2022", "jan/2023"], fontsize=6.8)
for s in ("top", "right", "left"): bx.spines[s].set_visible(False)
bx.tick_params(axis="y", length=0); bx.grid(axis="x", color="#e5e5e5", lw=0.6); bx.set_axisbelow(True)
salvar(fig, "Fig1")

# ---------- Fig 2
P, I = v25["pontual"], v25["ic95_paciente"]
dif = lambda a, b: P[a]["eam"] - P[b]["eam"]
A = [("Regra hierárquica − mediana global", dif("cascata", "padrao_unico"), I["hier_menos_global"]),
     ("Regra hierárquica − procedimento → global", dif("cascata", "procedimento_global"), I["hier_menos_procglobal"]),
     ("Cinco grupos − mediana da especialidade", dif("grupos_k5", "especialidade"), I["g5_menos_especialidade"]),
     ("Procedimento × cirurgião − regra hierárquica", dif("procedimento_cirurgiao", "cascata"), I["par_menos_hier"]),
     ("Encolhimento − regra hierárquica", dif("encolhimento", "cascata"), I["encolh_menos_hier"])]
ag = v20["por_agenda"]; sd = v20["sala_dia"]
B = [(f"Eletivas (n = {fmt(ag['Eletiva']['n'],0)})", ag["Eletiva"]["cascata"] - ag["Eletiva"]["padrao_unico"], ag["Eletiva"]["ic95"]["cascata_menos_padrao"]),
     (f"Urgências (n = {ag['Urgência']['n']})", ag["Urgência"]["cascata"] - ag["Urgência"]["padrao_unico"], ag["Urgência"]["ic95"]["cascata_menos_padrao"]),
     (f"Emergências (n = {fmt(ag['Emergência']['n'],0)})", ag["Emergência"]["cascata"] - ag["Emergência"]["padrao_unico"], ag["Emergência"]["ic95"]["cascata_menos_padrao"]),
     (f"Internados e encaixes (n = {ag['Internado / Encaixe']['n']})", ag["Internado / Encaixe"]["cascata"] - ag["Internado / Encaixe"]["padrao_unico"], ag["Internado / Encaixe"]["ic95"]["cascata_menos_padrao"]),
     ("Todas as cirurgias (n = 4.767)", dif("cascata", "padrao_unico"), I["hier_menos_global"]),
     ("Soma por sala-dia (n = 1.852)ª", sd["cascata"]["eam_min"] - sd["padrao_unico"]["eam_min"], sd["ic95"]["cascata_menos_padrao"])]
def sgn(x, d=1): s = fmt(abs(x), d); return ("−" if x < 0 else "+") + s
fig, (a1, a2) = plt.subplots(2, 1, figsize=(7.0, 5.2), gridspec_kw={"height_ratios": [len(A), len(B)], "hspace": 0.55})
for ax, rows, xl, tit in ((a1, A, (-16.5, 2.5), "Diferença no erro absoluto médio (min por cirurgia)"), (a2, B, (-33, 7), "Regra hierárquica − mediana global (min)")):
    for i, (lab, est, ic) in enumerate(rows):
        yv = len(rows) - 1 - i; dd = 2 if abs(est) < 1.5 else 1
        ax.errorbar(est, yv, xerr=[[est - ic[0]], [ic[1] - est]], fmt="s", ms=4, color=AZ, ecolor=AZ, elinewidth=1, capsize=2.5)
        ax.text(xl[1] + 0.02 * (xl[1] - xl[0]), yv, f"{sgn(est, dd)} ({sgn(ic[0], dd)} a {sgn(ic[1], dd)})", va="center", fontsize=7)
    ax.axvline(0, color=INK, lw=0.8); ax.set_yticks(range(len(rows))); ax.set_yticklabels([r[0] for r in rows][::-1], fontsize=7)
    ax.set_xlim(*xl); ax.set_xlabel(tit, fontsize=7.5); ax.grid(axis="x", color="#e5e5e5", lw=0.6); ax.set_axisbelow(True)
    for s in ("top", "right"): ax.spines[s].set_visible(False)
    ax.text(xl[1] + 0.02 * (xl[1] - xl[0]), len(rows) - 0.35, "Diferença (IC 95%)", fontsize=7, fontweight="bold")
a1.text(-0.62, 1.04, "A", transform=a1.transAxes, fontsize=10, fontweight="bold"); a2.text(-0.62, 1.04, "B", transform=a2.transAxes, fontsize=10, fontweight="bold")
fig.subplots_adjust(left=0.40, right=0.74, top=0.95, bottom=0.08)
salvar(fig, "Fig2")

# ---------- Fig 3
t = pd.read_excel(S1, header=1) if "Código" not in pd.read_excel(S1).columns else pd.read_excel(S1)
t = t[t.iloc[:, 0].astype(str).str.match(r"E\d\d")]; t.columns = ["cod", "g5", "g7", "n", "d", "u", "ajuste"]
COR = {"A": "#2a6fb0", "B": "#d9822b", "C": "#3c9d5d", "D": "#b8433c", "E": "#7b5ea7"}
fig, ax = plt.subplots(figsize=(7.0, 4.4))
for gname, sub in t.groupby("g5"):
    for _, rr in sub.iterrows():
        s = max(18, float(rr.n) / 6); cheio = str(rr.ajuste).startswith("Sim")
        ax.scatter(float(rr.d), float(rr.u), s=s, facecolor=COR[gname] if cheio else "white", edgecolor=COR[gname], lw=1.1, alpha=0.9 if cheio else 1, zorder=3)
OFF = {"E01": (6, 9), "E03": (-14, 8), "E11": (-6, 9), "E13": (2, -11), "E20": (-12, 5), "E21": (3, 5), "E04": (2, -10), "E05": (3, 4)}
for _, rr in t.iterrows():
    dx, dy = OFF.get(rr.cod, (4, 4)); ax.annotate(rr.cod, (float(rr.d), float(rr.u)), xytext=(dx, dy), textcoords="offset points", fontsize=6.5, color="#444")
ax.set_xlabel("Duração típica da cirurgia na especialidade (mediana, minutos)"); ax.set_ylabel("Encaminhamento à UTI registrado (%)")
ax.set_xlim(55, 220); ax.set_ylim(-6, 108); ax.grid(color="#ececec", lw=0.6); ax.set_axisbelow(True)
for s in ("top", "right"): ax.spines[s].set_visible(False)
for gname, c in COR.items(): ax.scatter([], [], s=30, color=c, label=f"Grupo {gname}")
ax.legend(ncol=5, loc="upper center", bbox_to_anchor=(0.5, 1.10), frameon=False, fontsize=7)
fig.tight_layout(); salvar(fig, "Fig3")
print("ok")
```
