## Supplementary material for "How large is the error when surgical case duration is estimated from the history of the same type of procedure?": S1 Code: v27_analises.py

```
"""OPERA v27: analises pedidas na revisao de 11/11/2026, com a regra procedimento -> global como regra principal.
Reutiliza literalmente a selecao, o agrupamento e as previsoes de v18_analises.py e as mesmas sequencias de
reamostragem de v20_cascata.py (paciente, gerador 4242; sala-dia, 4243) e v25_analises.py (cirurgiao, 4244).
(a) erro por tipo de agenda e na soma por sala e dia com a regra procedimento -> global;
(b) exclusao das cirurgias de internados e encaixes; (c) erro da mediana global por faixa de volume historico;
(d) mediana do erro absoluto. Saida apenas agregada. Uso: python3 v27_analises.py BASE.pkl SAIDA_DIR"""
import sys, os, json, tempfile, numpy as np, pandas as pd
src = open(os.path.join(os.path.dirname(os.path.abspath(__file__)), "v18_analises.py"), encoding="utf-8").read()
parte12 = src.split("# ---------------- 3.")[0]
parte5 = "# ---------------- 5." + src.split("# ---------------- 5.")[1].split("def medidas")[0]
BASE, OUT = sys.argv[1], sys.argv[2]; os.makedirs(OUT, exist_ok=True)
ns = {}; sys.argv = ["x", BASE, tempfile.mkdtemp()]
extra = ('\nd["proc"] = rc.CD_PROCEDIMENTO_PRINC.values; d["agenda"] = rc.DS_CLASSIF_AGENDA.values; d["sala"] = rc.SALA.values'
         '\nd["cir"] = pd.factorize(rc.NM_CIRURGIAO.values)[0]\n')
exec(compile(parte12 + extra + parte5, "v18_analises", "exec"), ns)
tr, te, prev = ns["tr"], ns["te"], ns["prev"]
def cascata(form, alvo, m, nivel2):
    p = form.groupby("proc").dur.agg(["median", "size"]); p = p[p["size"] >= m]["median"]
    return alvo.proc.map(p).fillna(nivel2), alvo.proc.isin(p.index)
prev["cascata"], cob = cascata(tr, te, 1, prev["grupos_k5"]); prev["procedimento_global"], _ = cascata(tr, te, 1, prev["padrao_unico"])
K = ("padrao_unico", "grupos_k5", "cascata", "procedimento_global")
y = te.dur.values; P = {k: np.asarray(prev[k], float) for k in K}; A = {k: np.abs(P[k] - y) for k in K}
G, H, PG = "padrao_unico", "cascata", "procedimento_global"
CT = {"procglobal_menos_global": (PG, G), "hier_menos_global": (H, G), "hier_menos_procglobal": (H, PG)}
ag = te.agenda.values; estratos = ["Eletiva", "Urgência", "Emergência", "Internado / Encaixe"]
npc = te.proc.map(tr.groupby("proc").size()).fillna(0).values
faixas = {"0": npc == 0, "1": npc == 1, "2-4": (npc >= 2) & (npc <= 4), "5-19": (npc >= 5) & (npc <= 19), ">=20": npc >= 20}
sem_int = ag != "Internado / Encaixe"
REC = {**{f"agenda:{a}": ag == a for a in estratos}, "sem_internados_encaixes": sem_int, "todas": np.ones(len(te), bool), **{f"volume:{f}": m for f, m in faixas.items()}}
pc = lambda v: [round(float(np.percentile(v, 2.5)), 4), round(float(np.percentile(v, 97.5)), 4)]
res = {"n_teste": int(len(te))}
# paciente (4242): mesma sequencia de v20_cascata.py e v25_analises.py
rng = np.random.default_rng(4242); pt = te.groupby("paciente").indices; ch = list(pt); D = {r: {c: [] for c in CT} for r in REC}
for _ in range(2000):
    idx = np.concatenate([pt[ch[i]] for i in rng.integers(0, len(ch), len(ch))])
    for r, m in REC.items():
        s = idx[m[idx]]
        for c, (a, b) in CT.items(): D[r][c].append(A[a][s].mean() - A[b][s].mean())
# cirurgiao (4244): mesma sequencia de v25_analises.py
rng3 = np.random.default_rng(4244); pcx = te.groupby("cir").indices; chc = list(pcx); DC = {r: {c: [] for c in CT} for r in ("todas", "sem_internados_encaixes")}
for _ in range(2000):
    idx = np.concatenate([pcx[chc[i]] for i in rng3.integers(0, len(chc), len(chc))])
    for r in DC:
        s = idx[REC[r][idx]]
        for c, (a, b) in CT.items(): DC[r][c].append(A[a][s].mean() - A[b][s].mean())
res["recortes"] = {r: {"n": int(m.sum()), "procedimentos": int(te.proc[m].nunique()), **{f"eam_{k}": round(float(A[k][m].mean()), 2) for k in K},
                       "mediana_erro_abs": {k: round(float(np.median(A[k][m])), 2) for k in (G, H, PG)},
                       "diferenca": {c: round(float(A[a][m].mean() - A[b][m].mean()), 4) for c, (a, b) in CT.items()},
                       "ic95_paciente": {c: pc(v) for c, v in D[r].items()},
                       **({"ic95_cirurgiao": {c: pc(v) for c, v in DC[r].items()}} if r in DC else {})} for r, m in REC.items()}
# sala-dia (4243): mesma sequencia de v20_cascata.py
sd = pd.DataFrame({"sala": te.sala.values, "dia": te.data.dt.date.values, "y": y, **{k: P[k] for k in K}}).groupby(["sala", "dia"]).sum(numeric_only=True)
AS = {k: (sd[k] - sd.y).abs().values for k in K}; rng2 = np.random.default_rng(4243); DS = {c: [] for c in CT}
for _ in range(2000):
    i = rng2.integers(0, len(sd), len(sd))
    for c, (a, b) in CT.items(): DS[c].append(AS[a][i].mean() - AS[b][i].mean())
res["sala_dia"] = {"salas_dia": int(len(sd)), **{f"eam_{k}": round(float(AS[k].mean()), 2) for k in K},
                   "diferenca": {c: round(float(AS[a].mean() - AS[b].mean()), 4) for c, (a, b) in CT.items()}, "ic95_sala_dia": {c: pc(v) for c, v in DS.items()}}
res["parametros"] = {"m_procedimento": 1, "reamostragens": 2000, "geradores": {"paciente": 4242, "sala_dia": 4243, "cirurgiao": 4244},
                     "ambiente": {"python": sys.version.split()[0], "numpy": np.__version__, "pandas": pd.__version__, "sklearn": __import__("sklearn").__version__}}
json.dump(res, open(f"{OUT}/V27_analises.json", "w"), indent=1, ensure_ascii=False)
print(json.dumps(res, indent=1, ensure_ascii=False))
```
