## Supplementary material for "How large is the error when surgical case duration is estimated from the history of the same type of procedure?": S1 Code: v27_faixa_um_caso.py

```
"""OPERA v27: composicao da faixa de procedimentos com uma unica cirurgia no desenvolvimento. Saida apenas agregada.
Uso: python3 v27_faixa_um_caso.py BASE.pkl SAIDA_DIR"""
import sys, os, json, tempfile, io, contextlib, numpy as np, pandas as pd
src = open(os.path.join(os.path.dirname(os.path.abspath(__file__)), "v18_analises.py"), encoding="utf-8").read()
parte12 = src.split("# ---------------- 3.")[0]
parte5 = "# ---------------- 5." + src.split("# ---------------- 5.")[1].split("def medidas")[0]
BASE, OUT = sys.argv[1], sys.argv[2]; ns = {}; sys.argv = ["x", BASE, tempfile.mkdtemp()]
extra = '\nd["proc"] = rc.CD_PROCEDIMENTO_PRINC.values; d["agenda"] = rc.DS_CLASSIF_AGENDA.values\n'
with contextlib.redirect_stdout(io.StringIO()):
    exec(compile(parte12 + extra + parte5, "v18_analises", "exec"), ns)
tr, te, prev = ns["tr"], ns["te"], ns["prev"]
y = te.dur.values; G = np.asarray(prev["padrao_unico"], float); K5 = np.asarray(prev["grupos_k5"], float)
PG = te.proc.map(tr.groupby("proc").dur.median()).fillna(pd.Series(G, index=te.index)).values
npc = te.proc.map(tr.groupby("proc").size()).fillna(0).values; b1 = npc == 1
vc = te.proc[b1].value_counts(); maior = (te.proc == vc.index[0]).values & b1; resto = b1 & ~maior
e = lambda q, m: round(float(np.abs(q[m] - y[m]).mean()), 2)
rng = np.random.default_rng(4242); pt = te.groupby("paciente").indices; ch = list(pt); D = {"maior": [], "demais": []}
A, AG = np.abs(PG - y), np.abs(G - y)
for _ in range(2000):
    idx = np.concatenate([pt[ch[i]] for i in rng.integers(0, len(ch), len(ch))])
    for k, m in (("maior", maior), ("demais", resto)):
        s = idx[m[idx]]; D[k].append(A[s].mean() - AG[s].mean())
pc = lambda v: [round(float(np.percentile(v, 2.5)), 4), round(float(np.percentile(v, 97.5)), 4)]
res = {"faixa_um_caso": {"cirurgias": int(b1.sum()), "procedimentos": int(len(vc)), "por_agenda": te.agenda[b1].value_counts().to_dict()},
       "procedimento_mais_frequente": {"cirurgias_teste": int(maior.sum()), "pct_da_faixa": round(100 * maior.sum() / b1.sum(), 1),
                                       "por_agenda": te.agenda[maior].value_counts().to_dict(), "dur_p25_p50_p75": np.percentile(y[maior], [25, 50, 75]).tolist(),
                                       "eam_procglobal": e(PG, maior), "eam_global": e(G, maior), "eam_grupo5": e(K5, maior), "ic95_procglobal_menos_global": pc(D["maior"])},
       "demais_procedimentos": {"procedimentos": int(len(vc) - 1), "cirurgias_teste": int(resto.sum()), "eam_procglobal": e(PG, resto), "eam_global": e(G, resto),
                                "eam_grupo5": e(K5, resto), "ic95_procglobal_menos_global": pc(D["demais"])},
       "internados_encaixes_na_faixa": int(((te.agenda == "Internado / Encaixe").values & b1).sum())}
json.dump(res, open(f"{OUT}/V27_faixa_um_caso.json", "w"), indent=1, ensure_ascii=False); print(json.dumps(res, indent=1, ensure_ascii=False))
```
