## Supplementary material for "How large is the error when surgical case duration is estimated from the history of the same type of procedure?": S1 Code: v27_figura2.py

```
"""Fig. 2 da v27: contraste principal procedimento -> global, margem de equivalencia de +-1 min e recortes com a regra principal.
Desenhada na largura do texto (5,3 pol.), fonte de 8 pt. Uso: python3 v27_figura2.py RESULTADOS SAIDA
Fontes (somente agregados): V25_analises.json, V27_analises.json e RESERVA_SIMULADA_2022.json."""
import sys, json, matplotlib
matplotlib.use("Agg")
import matplotlib.pyplot as plt
from matplotlib.patches import Rectangle
from matplotlib import font_manager as fm
R, F = sys.argv[1:3]
disp = {f.name for f in fm.fontManager.ttflist}; fam = next(f for f in ("Arial", "Liberation Sans", "Helvetica", "DejaVu Sans") if f in disp)
FS = 8; plt.rcParams.update({"font.family": fam, "font.size": FS})
INK, AZ, BORDA, FAIXA = "#1b1b1b", "#1f5a8a", "#8a8a8a", "#d6e6f7"
v25 = json.load(open(f"{R}/V25_analises.json")); v27 = json.load(open(f"{R}/V27_analises.json")); rs = json.load(open(f"{R}/RESERVA_SIMULADA_2022.json"))
fmt = lambda x, d=1: f"{x:,.{d}f}".replace(",", "X").replace(".", ",").replace("X", ".")
def sgn(x, d=1):
    s = fmt(abs(x), d); return ("−" if x < 0 else "+") + s if float(s.replace(".", "").replace(",", ".")) != 0 or x != 0 else s
P, I = v25["pontual"], v25["ic95_paciente"]; dif = lambda a, b: P[a]["eam"] - P[b]["eam"]
cm = rs["contrastes_eam"]["mediana_procedimento_global_menos_reserva_simulada"]
A = [("Procedimento → global −\nmediana global (principal)", dif("procedimento_global", "padrao_unico"), I["procglobal_menos_global"]),
     ("Regra hierárquica −\nmediana global", dif("cascata", "padrao_unico"), I["hier_menos_global"]),
     ("Regra hierárquica −\nprocedimento → global", dif("cascata", "procedimento_global"), I["hier_menos_procglobal"]),
     ("Cinco grupos −\nmediana da especialidade", dif("grupos_k5", "especialidade"), I["g5_menos_especialidade"]),
     ("Procedimento → global −\nmédia histórica do procedimento", cm["diferenca_min"], cm["ic95_paciente"])]
rc = v27["recortes"]; C = "procglobal_menos_global"
lin = lambda rot, k: (f"{rot}\n(n = {fmt(rc[k]['n'], 0)})", rc[k]["diferenca"][C], rc[k]["ic95_paciente"][C])
sd = v27["sala_dia"]
B = [lin("Eletivas", "agenda:Eletiva"), lin("Urgências", "agenda:Urgência"), lin("Emergências", "agenda:Emergência"), lin("Internados e encaixes", "agenda:Internado / Encaixe"),
     lin("Todas as cirurgias", "todas"), (f"Soma por sala-dia\n(n = {fmt(sd['salas_dia'], 0)})ª", sd["diferenca"][C], sd["ic95_sala_dia"][C])]
W, LIN = 5.3, 0.36; hA, hB = LIN * len(A), LIN * len(B); topo, entre, base = 0.50, 0.95, 0.52; Ht = topo + hA + entre + hB + base
fig = plt.figure(figsize=(W, Ht)); xe0, xw = 2.02 / W, 1.86 / W
a1 = fig.add_axes([xe0, (base + hB + entre) / Ht, xw, hA / Ht]); a2 = fig.add_axes([xe0, base / Ht, xw, hB / Ht])
for ax, rows, xl, tit, cab, let in ((a1, A, (-16.5, 2.4), "Diferença no erro absoluto médio (min por cirurgia)", "Contraste", "A"),
                                    (a2, B, (-34, 8.5), "Procedimento → global − mediana global (min)", "Recorte", "B")):
    n = len(rows)
    if ax is a1:
        ax.axvspan(-1, 1, color=FAIXA, lw=0, zorder=0); ax.text(0, n - 0.42, "margem\n±1 min", ha="center", va="bottom", fontsize=FS - 2, color=AZ, linespacing=0.95)
    for i, (lab, est, ic) in enumerate(rows):
        yv = n - 1 - i; dd = 2 if abs(est) < 1.5 else 1
        ax.errorbar(est, yv, xerr=[[est - ic[0]], [ic[1] - est]], fmt="s", ms=4, color=AZ, ecolor=AZ, elinewidth=1.1, capsize=2.5, zorder=3)
        ax.text(1.04, yv, f"{sgn(est, dd)} ({sgn(ic[0], dd)} a {sgn(ic[1], dd)})", va="center", fontsize=FS, transform=ax.get_yaxis_transform())
    ax.axvline(0, color=INK, lw=0.8, zorder=2); ax.set_ylim(-0.5, n - 0.5); ax.set_yticks(range(n)); ax.set_yticklabels([r[0] for r in rows][::-1], fontsize=FS, linespacing=1.15)
    ax.set_xlim(*xl); ax.set_xlabel(tit, fontsize=FS); ax.tick_params(axis="x", labelsize=FS); ax.grid(axis="x", color="#e2e2e2", lw=0.6); ax.set_axisbelow(True)
    for s in ("top", "right"): ax.spines[s].set_visible(False)
    yc = 1 + (0.20 if ax is a1 else 0.10) / (LIN * n)
    ax.text(1.04, yc, "Diferença (IC 95%)", fontsize=FS, fontweight="bold", transform=ax.transAxes, va="bottom")
    ax.text(-0.03, yc, cab, fontsize=FS, fontweight="bold", transform=ax.transAxes, va="bottom", ha="right")
    ax.text(-(xe0 * W - 0.12) / (xw * W), yc, let, fontsize=10, fontweight="bold", transform=ax.transAxes, va="bottom")
fig.patches.append(Rectangle((0.004, 0.004), 0.992, 0.992, transform=fig.transFigure, fill=False, ec=BORDA, lw=0.9))
fig.savefig(f"{F}/Fig2_v27b_quadro.png", dpi=600, facecolor="white"); fig.savefig(f"{F}/Fig2_v27b_quadro.pdf", facecolor="white"); print("ok", fam)
```
