## Supplementary material for "How large is the error when surgical case duration is estimated from the history of the same type of procedure?": S1 Code: v32_pendencias.py

```
"""OPERA v32: (a) invalid durations (<= 0 or > 1,000 min) by period; (b) main rule in the 2022 cases without a recorded
specialty, with paired resampling by patient key (2,000 replicates, generator 4242) and by surgeon (4244).
Same selection as v18_analises.py. Input: restricted extract (.xlsx). Output: aggregate JSON only.
Usage: python3 v32_pendencias.py DATA.xlsx OUTPUT.json   (run with Python 3.10.12, pandas 2.3.3, NumPy 2.2.6)"""
import sys, json, numpy as np, pandas as pd
raw = pd.read_excel(sys.argv[1])
INI, FIM, TR_FIM, TE_INI, DMAX = "2020-07-01", "2022-12-31", "2021-12-31", "2022-01-01", 1000
data = pd.to_datetime(raw.DT_INICIO, dayfirst=True, errors="coerce").fillna(pd.to_datetime(raw.DT_AGENDAMENTO, dayfirst=True, errors="coerce"))
raw = raw.assign(data=data)
w0 = raw[(raw.data >= INI) & (raw.data <= FIM)]; w = w0[~w0.duplicated(keep="first")]
r = w[w.DS_STATUS_CIRURGIA == "Realizada"]
ra = r[r.DS_AREA_ATUACAO.notna()]; rd = ra[ra.NR_MIN_DURACAO_REAL.notna()]
rp = rd[rd.NR_MIN_DURACAO_REAL > 0]; rc = rp[rp.NR_MIN_DURACAO_REAL <= DMAX]
out = {"check": {"bookings": len(w), "performed": len(r), "with_specialty": len(ra), "analytic": len(rc)}}
dev = rd.data <= TR_FIM
dur = rd.NR_MIN_DURACAO_REAL
out["invalid"] = {"dev_le0": int(((dur <= 0) & dev).sum()), "dev_gt1000": int(((dur > DMAX) & dev).sum()),
                  "test_le0": int(((dur <= 0) & ~dev).sum()), "test_gt1000": int(((dur > DMAX) & ~dev).sum()),
                  "dev_missing": int((ra.NR_MIN_DURACAO_REAL.isna() & (ra.data <= TR_FIM)).sum()),
                  "test_missing": int((ra.NR_MIN_DURACAO_REAL.isna() & (ra.data > TR_FIM)).sum())}
tr = rc[rc.data <= TR_FIM]; te = rc[rc.data >= TE_INI]
out["check"].update(dev=len(tr), test=len(te))
gm = float(tr.NR_MIN_DURACAO_REAL.median()); pmed = tr.groupby("CD_PROCEDIMENTO_PRINC").NR_MIN_DURACAO_REAL.median()
se = r[r.DS_AREA_ATUACAO.isna() & r.NR_MIN_DURACAO_REAL.notna()]
se = se[(se.NR_MIN_DURACAO_REAL > 0) & (se.NR_MIN_DURACAO_REAL <= DMAX) & (se.data >= TE_INI)]
y = se.NR_MIN_DURACAO_REAL.astype(float).values
q = se.CD_PROCEDIMENTO_PRINC.map(pmed); cov = q.notna().values; q = q.fillna(gm).values
ag, ap = np.abs(gm - y), np.abs(q - y)
res = {"n": len(se), "coverage_pct": round(100 * cov.mean(), 2), "mae_global": round(ag.mean(), 2), "mae_main": round(ap.mean(), 2), "diff": round(ap.mean() - ag.mean(), 2),
       "patient_keys": int(se.NOME_PACIENTE.nunique()), "missing_keys": int(se.NOME_PACIENTE.isna().sum())}
d = ap - ag
def boot(keys, seed):
    idx = pd.Series(np.arange(len(se))).groupby(keys).indices; ch = list(idx); rng = np.random.default_rng(seed); bs = []
    for _ in range(2000):
        s = rng.integers(0, len(ch), len(ch)); bs.append(d[np.concatenate([idx[ch[j]] for j in s])].mean())
    return [round(float(np.percentile(bs, 2.5)), 2), round(float(np.percentile(bs, 97.5)), 2)], len(ch)
res["ci95_patient"], _ = boot(se.NOME_PACIENTE.fillna(-1).values, 4242)
res["ci95_surgeon"], res["surgeons"] = boot(se.NM_CIRURGIAO.fillna("NA").values, 4244)
res["sub_global"] = round(np.clip(y - gm, 0, None).mean(), 2); res["sub_main"] = round(np.clip(y - q, 0, None).mean(), 2)
out["sem_especialidade_2022"] = res
json.dump(out, open(sys.argv[2], "w"), indent=1, default=int); print(json.dumps(out, indent=1, default=int))
```
