## Supplementary material for "How large is the error when surgical case duration is estimated from the history of the same type of procedure?": S1 Code: build_tables_EN.py

```
"""Builds Tables S1-S8 (English, v32) in one XLSX workbook from the aggregate results of Code S1.
Usage: python3 build_tables_EN.py RESULTS_DIR OLD_S5_XLSX OLD_S8_XLSX OUT_XLSX"""
import sys, json, openpyxl
from openpyxl.styles import Font, Alignment, PatternFill, Border, Side
from openpyxl.utils import get_column_letter
R, S5OLD, S8OLD, OUT = sys.argv[1:5]
J = lambda f: json.load(open(f"{R}/{f}"))
v19, v20, v25, v27, f1 = J("V19_indicadores_complementares.json"), J("V20_cascata.json"), J("V25_analises.json"), J("V27_analises.json"), J("V27_faixa_um_caso.json")
N = 4767
def f(x, d=2):
    if x is None: return None
    return int(round(float(x))) if d == 0 else round(float(x), d)
def sg(x, d=2):
    s = f"{abs(x):,.{d}f}"
    return s if float(s.replace(",", "")) == 0 else ("−" if x < 0 else "+") + s
def ci(est, lo, hi, d=2): return f"{sg(est, d)} ({sg(lo, d)} to {sg(hi, d)})"
wb = openpyxl.Workbook(); wb.remove(wb.active)
B = Font(bold=True); WR = Alignment(wrap_text=True, vertical="top"); HF = PatternFill("solid", fgColor="E8EEF4"); TH = Side(style="thin", color="999999")
def sheet(name, title, header, rows, notes=(), widths=None, colfmt=None, rowfmt=None):
    ws = wb.create_sheet(name)
    ws.append([title]); ws["A1"].font = B; ws["A1"].alignment = WR
    ws.merge_cells(start_row=1, start_column=1, end_row=1, end_column=max(len(header), 1)); ws.row_dimensions[1].height = 75
    ws.append([])
    ws.append(header)
    for c in ws[3]: c.font = B; c.alignment = WR; c.fill = HF; c.border = Border(bottom=TH, top=TH)
    for r in rows: ws.append(list(r))
    for i, row in enumerate(ws.iter_rows(min_row=4, max_row=ws.max_row)):
        for j, c in enumerate(row):
            c.alignment = Alignment(wrap_text=True, vertical="top")
            if isinstance(c.value, float):
                fm = (rowfmt[i] if rowfmt and i < len(rowfmt) else None) or (colfmt[j] if colfmt and j < len(colfmt) else None) or "0.00"
                c.number_format = fm
    if notes:
        ws.append([])
        for n in notes:
            ws.append([n]); r = ws.max_row; ws.merge_cells(start_row=r, start_column=1, end_row=r, end_column=max(len(header), 1))
            ws.cell(r, 1).alignment = WR; ws.row_dimensions[r].height = max(30, 15 * (len(n) // 110 + 1))
    for i in range(1, len(header) + 1): ws.column_dimensions[get_column_letter(i)].width = (widths[i - 1] if widths else 16)
    ws.freeze_panes = "B4"
    return ws

# ---------------- Table S1 (old S3) complementary indicators
P19, P20 = v19["pontual"], v20["pontual"]
cols = [("Overall median", P20["padrao_unico"]), ("Specialty median", P20["especialidade"]), ("Four groups", P19["grupos_k4"]),
        ("Five groups (group median)", P20["grupos_k5"]), ("Seven groups", P20["grupos_k7"]), ("Main rule", P20["procedimento_global"]), ("Hierarchical rule", P20["cascata"])]
def sub(p): return p["sub"] if "sub" in p else p["horas_sub"] * 60 / N
def sup(p): return p["sup"] if "sup" in p else p["horas_sup"] * 60 / N
IND = [("Mean absolute error (min)", lambda p: p["eam"], "eam", 1, 2),
       ("Mean underestimation (min)", sub, "horas_sub", 60 / N, 2),
       ("Mean overestimation (min)", sup, "horas_sup", 60 / N, 2),
       ("Median absolute error (min)", lambda p: p["erro_abs_mediano"], "erro_abs_mediano", 1, 1),
       ("90th percentile of absolute error (min)", lambda p: p["erro_abs_p90"], "erro_abs_p90", 1, 1),
       ("Cases with absolute error ≤ 15 min (%)", lambda p: p["pct_ate_15"], "pct_ate_15", 1, 1),
       ("Cases with absolute error ≤ 30 min (%)", lambda p: p["pct_ate_30"], "pct_ate_30", 1, 1),
       ("Cases underestimated by > 30 min (%)", lambda p: p["pct_sub_30"], "pct_sub_30", 1, 1),
       ("Cases overestimated by > 30 min (%)", lambda p: p["pct_sup_30"], "pct_sup_30", 1, 1),
       ("Mean bias (min): observed minus estimated duration (positive = underestimation)", lambda p: -p["vies_medio"], "vies_medio", -1, 2),
       ("Cumulative underestimation (h)", lambda p: p["horas_sub"], "horas_sub", 1, 0),
       ("Cumulative overestimation (h)", lambda p: p["horas_sup"], "horas_sup", 1, 0)]
CON = [("Five groups − overall median (95% CI)", "Five groups (group median)", "Overall median", v19["ic95"]["g5_menos_padrao"]),
       ("Five groups − specialty median (95% CI)", "Five groups (group median)", "Specialty median", v19["ic95"]["g5_menos_especialidade"]),
       ("Five groups − seven groups (95% CI)", "Five groups (group median)", "Seven groups", v19["ic95"]["g5_menos_g7"]),
       ("Five groups − four groups (95% CI)", "Five groups (group median)", "Four groups", v19["ic95"]["g5_menos_g4"]),
       ("Hierarchical rule − overall median (95% CI)", "Hierarchical rule", "Overall median", v20["ic95"]["cascata_menos_padrao"]),
       ("Hierarchical rule − five groups (95% CI)", "Hierarchical rule", "Five groups (group median)", v20["ic95"]["cascata_menos_g5"]),
       ("Hierarchical rule − main rule (95% CI)", "Hierarchical rule", "Main rule", v20["ic95"]["cascata_menos_proc_global"])]
C = dict(cols); rows = []
for lab, fn, key, scale, d in IND:
    r = [lab] + [f(fn(p), d) for _, p in cols]
    for _, a, b, ic in CON:
        est = fn(C[a]) - fn(C[b])
        if a == "Hierarchical rule" and b == "Main rule" and key in ("eam", "horas_sub", "horas_sup"):
            pc, pg = v25["pontual"]["cascata"], v25["pontual"]["procedimento_global"]
            est = {"eam": pc["eam"] - pg["eam"], "horas_sub": pc["sub"] - pg["sub"], "horas_sup": pc["sup"] - pg["sup"]}[key]
            if key == "horas_sub" and d == 0: est = (pc["sub"] - pg["sub"]) * N / 60
        if key in ic:
            lo, hi = ic[key][0] * scale, ic[key][1] * scale
            if scale < 0: lo, hi = hi, lo
            r.append(ci(est, lo, hi, d))
        else:
            r.append(f"{sg(est, d)} (CI not computed)")
    rows.append(r)
sheet("Table S1", "Table S1. Complementary error indicators of the reference durations in the 4,767 cases of 2022, by reference, and paired differences between references (first minus second), with percentile 95% confidence intervals from 2,000 patient-level paired resamples. References were formed with the cases of July 2020 to December 2021. Bias is observed minus estimated duration: positive values indicate underestimation. For the proportions of cases with absolute error up to 15 and 30 min, higher values are better; for the other indicators, lower values are better.",
      ["Indicator"] + [c for c, _ in cols] + [c for c, *_ in CON], rows,
      ["Note. Main rule: median of the procedure type, overall median without history. Hierarchical rule: median of the procedure type, group median (five groups) without history, overall median without group. The paired contrast main rule − overall median is reported in the main text (−13.68 min; 95% CI −15.15 to −12.29) and in Table S3. Mean underestimation and overestimation intervals are the intervals of the cumulative hours rescaled by 60/4,767. Sign convention changed in v32: in earlier versions the bias was computed as estimated minus observed duration.",
       "Source: Code S1, codigo/v19_indicadores.py and codigo/v20_cascata.py; resultados/V19_indicadores_complementares.json and V20_cascata.json."],
      [44] + [13] * 7 + [24] * 7, rowfmt=["0.00" if d == 2 else ("0.0" if d == 1 else "0") for *_, d in IND])

# ---------------- Table S2 (old S4) minimum history, pair minimum and lambda
vi, vc = v25["validacao_interna"], v20["validacao_interna_cascata"]
ms = ["1", "2", "3", "5", "10", "20", "30"]
rows = [[int(m), f(vc["procedimento_global_por_m"][m]), f(vc["cascata_por_m"][m]), f(vi["par_por_m"][m])] for m in ms]
ws = sheet("Table S2", f"Table S2. Choice of the minimum number of development cases per procedure type (m), of the minimum for the procedure × surgeon pair and of the shrinkage weight (λ) in internal validation: references formed with the cases of July 2020 to June 2021 ({vc['n_formacao']:,} cases) and evaluated on those of July to December 2021 ({vc['n_validacao']:,} cases), without use of 2022. Rule: lowest mean absolute error (MAE) rounded to two decimals; in a tie, the smallest value.",
      ["Minimum number of cases", "Main rule: procedure type, then overall median, MAE (min)", "Hierarchical rule: procedure type, group, overall median, MAE (min)", "Procedure × surgeon pair with this minimum, otherwise hierarchical rule (m = 1), MAE (min)"], rows,
      [f"Chosen values: m = {vc['m_escolhido']} for the main and hierarchical rules (tie between 1 and 2 in the hierarchical rule broken by the smallest value); minimum of {vi['m_par_escolhido']} cases for the procedure × surgeon pair.",
       f"Reference MAE in internal validation: overall median {vc['global']:.2f} min; five groups {vc['grupos_k5']:.2f} min.",
       "Source: Code S1, codigo/v20_cascata.py and codigo/v25_analises.py; resultados/V20_cascata.json (validacao_interna_cascata) and V25_analises.json (validacao_interna)."],
      [22, 26, 28, 32], colfmt=[None, "0.00", "0.00", "0.00"])
ws.append([]); ws.append(["Shrinkage weight λ, Eq. (5)", "MAE (min)"]); r0 = ws.max_row
for c in ws[r0]: c.font = B; c.fill = HF
for lam, val in vi["encolhimento_por_lambda"].items(): ws.append([int(lam), f(val)]); ws.cell(ws.max_row, 2).number_format = "0.00"
ws.append([f"Chosen value: λ = {vi['lambda_escolhido']}. λ = 0 corresponds to the hierarchical rule."])

# ---------------- Table S3 (old S7) main rule by subset
rc = v27["recortes"]; K = "procglobal_menos_global"; H = "hier_menos_procglobal"
lab = {"agenda:Eletiva": "Elective", "agenda:Urgência": "Urgent", "agenda:Emergência": "Emergency", "agenda:Internado / Encaixe": "Inpatient and add-on",
       "todas": "All cases", "sem_internados_encaixes": "Without inpatient and add-on cases", "volume:0": "Historical volume: 0 (no history)",
       "volume:1": "Historical volume: 1 case", "volume:2-4": "Historical volume: 2 to 4", "volume:5-19": "Historical volume: 5 to 19", "volume:>=20": "Historical volume: 20 or more"}
icc = {"todas": v25["ic95_cirurgiao"][K], "sem_internados_encaixes": rc["sem_internados_encaixes"]["ic95_cirurgiao"][K]}
rows = []
for k, l in lab.items():
    x = rc[k]; d = x["diferenca"]
    same_mg = k == "volume:0"; same_h = k.startswith("volume:") and k != "volume:0"
    hcol = "identical" if same_h else ci(d[H], *x["ic95_paciente"][H])
    if k == "volume:0":
        hcol = ci(d.get("hier_menos_global", x["eam_cascata"] - x["eam_padrao_unico"]), *x["ic95_paciente"].get("hier_menos_global", [float("nan")] * 2)) if "hier_menos_global" in d else hcol
    rows.append([l, x["n"], f(x["eam_padrao_unico"]), f(x["eam_grupos_k5"]), f(x["eam_procedimento_global"]), f(x["eam_cascata"]),
                 "identical" if same_mg else sg(d[K]), "–" if same_mg else f"{sg(x['ic95_paciente'][K][0])} to {sg(x['ic95_paciente'][K][1])}",
                 f"{sg(icc[k][0])} to {sg(icc[k][1])}" if k in icc else "", hcol])
sd = v27["sala_dia"]
rows.append(["Room-day sum", f"{sd['salas_dia']:,} room-days", f(sd["eam_padrao_unico"]), f(sd["eam_grupos_k5"]), f(sd["eam_procedimento_global"]), f(sd["eam_cascata"]),
             sg(sd["diferenca"][K]), f"{sg(sd['ic95_sala_dia'][K][0])} to {sg(sd['ic95_sala_dia'][K][1])} (by room-day)", "", ci(sd["diferenca"][H], *sd["ic95_sala_dia"][H])])
mf, dp = f1["procedimento_mais_frequente"], f1["demais_procedimentos"]
ws = sheet("Table S3", "Table S3. Mean absolute error (MAE) in the 2022 test period with the main rule (median of the procedure type, then overall median), by subset, and paired differences from the overall median, with percentile 95% confidence intervals from 2,000 paired resamples. References formed with the cases of July 2020 to December 2021, without refitting.",
      ["Subset", "Units, n", "MAE overall median (min)", "MAE group median, 5 groups (min)", "MAE main rule (min)", "MAE hierarchical rule (min)", "Main rule − overall median (min)", "95% CI by patient", "95% CI by surgeon", "Hierarchical rule − main rule (min), 95% CI by patient"], rows,
      ["Note. Lower MAE values are better; negative differences indicate lower error with the main rule. Intervals by patient (seed 4242) and by surgeon (seed 4244) in the subsets; by room-day (seed 4243) for the room-day sum, in which the error is the absolute difference between the sum of observed and the sum of estimated durations. In the bands with history, the hierarchical rule coincides with the main rule; in the no-history band, the main rule uses the overall median.",
       "Source: Code S1, codigo/v27_analises.py and codigo/v27_faixa_um_caso.py; resultados/V27_analises.json and V27_faixa_um_caso.json."],
      [34, 14, 14, 16, 13, 15, 16, 20, 18, 26], colfmt=[None, None, "0.00", "0.00", "0.00", "0.00"])
ws.append([]); ws.append(["Decomposition of the band with one historical case"]); ws.cell(ws.max_row, 1).font = B
ws.append(["Subset", "Test cases, n", "MAE overall median (min)", "MAE group median, 5 groups (min)", "MAE main rule (min)", "", "Main rule − overall median (min)", "95% CI by patient"])
for c in ws[ws.max_row]: c.font = B; c.fill = HF
ws.append([f"Most frequent procedure type of the band ({mf['pct_da_faixa']}% of the band; {f1['internados_encaixes_na_faixa']} inpatient and add-on cases)", mf["cirurgias_teste"], f(mf["eam_global"]), f(mf["eam_grupo5"]), f(mf["eam_procglobal"]), "", sg(mf["eam_procglobal"] - mf["eam_global"]), f"{sg(mf['ic95_procglobal_menos_global'][0])} to {sg(mf['ic95_procglobal_menos_global'][1])}"])
ws.append([f"Other {dp['procedimentos']} procedure types of the band", dp["cirurgias_teste"], f(dp["eam_global"]), f(dp["eam_grupo5"]), f(dp["eam_procglobal"]), "", sg(dp["eam_procglobal"] - dp["eam_global"]), f"{sg(dp['ic95_procglobal_menos_global'][0])} to {sg(dp['ic95_procglobal_menos_global'][1])}"])

# ---------------- Table S4 (old S1) coded specialties
import csv
rows = []
for r in csv.DictReader(open(f"{R}/V18_tabela_especialidades.csv")):
    rows.append([r["codigo"], r["grupo"], r["grupo_k7"], int(r["n"]), f(r["d"], 1), f(r["u"], 1), "Yes" if r["ajuste"] == "True" else "No, assigned to the nearest centroid"])
sheet("Table S4", "Table S4. Coded specialties: group in the main configuration (five groups) and in the comparison (seven groups), number of cases, median duration and proportion of records with an ICU referral time in the development period (July 2020 to December 2021). Specialty names are not disclosed.",
      ["Code", "Group (five groups, main)", "Group (seven groups, comparison)", "Cases (Jul 2020 to Dec 2021)", "Median duration (min)", "ICU referral recorded (%)", "Entered the centroid fit (≥ 30 cases)"], rows,
      ["Source: Code S1, resultados/V18_tabela_especialidades.csv. ICU: intensive care unit."], [10, 16, 18, 16, 14, 16, 30], colfmt=[None, None, None, None, "0.0", "0.0"])

# ---------------- Table S5 (old S2) number of groups: copy values from old workbook
old = openpyxl.load_workbook(sys.argv[2].replace("Tabela_S5_sensibilidade_temporal_v28", "Tabela_S2_numero_de_grupos_v28"), data_only=True).active
rows = []
for r in old.iter_rows(min_row=4, values_only=True):
    if r[0] is None: continue
    rows.append(["Overall median" if r[0] == "Mediana global" else r[0]] + [f(x) if isinstance(x, (int, float)) else x for x in r[1:]])
sheet("Table S5", "Table S5. Error of the reference durations by number of specialty groups. Internal validation: fit on July 2020 to June 2021 (5,019 cases) and evaluation on July to December 2021 (2,835 cases), without use of 2022. Test: development July 2020 to December 2021 and evaluation on the 4,767 cases of 2022. Lower values are better. The analysis is exploratory.",
      ["Number of groups", "Validation: mean underestimation (min)", "Validation: mean overestimation (min)", "Validation: mean absolute error (min)", "Test 2022: mean underestimation (min)", "Test 2022: mean overestimation (min)", "Test 2022: mean absolute error (min)", "Test 2022: underestimated by > 30 min (%)"], rows,
      ["Note. Internal validation did not identify a number of groups (MAE 60.76 to 61.08 min between four and ten groups). The number of groups was set at five on the basis of the lowest test error; four and five groups did not differ detectably (five minus four: +0.2 min; 95% CI −0.1 to +0.5; Table S1).",
       "Source: Code S1, codigo/v18_analises.py; resultados/V18_resultados.json."], [16] + [18] * 7, colfmt=[None] + ["0.00"] * 6 + ["0.0"])

# ---------------- Table S6 quantiles
Q = v25["pontual"]; rows = []
for q in ("50", "60", "70", "80"):
    p = Q[f"quantil_{q}"]; rows.append([int(q) / 100, f(p["eam"]), f(p["sub"]), f(p["sup"]), f(p["pct_sub_30"], 1), f(p["horas_sub"], 0), f(p["erro_abs_mediano"], 1)])
sheet("Table S6", "Table S6. Error of the hierarchical rule in the 4,767 cases of 2022 for the 0.5, 0.6, 0.7 and 0.8 quantiles. At each level of the rule, the references were formed with the cases of July 2020 to December 2021.",
      ["Quantile of the history", "MAE (min)", "Mean underestimation (min)", "Mean overestimation (min)", "Underestimated by > 30 min (%)", "Cumulative underestimation (h)", "Median absolute error (min)"], rows,
      ["Note. For each 2022 case, the reference was the indicated quantile of the durations of the same procedure type in the development period; without history of the procedure type, the same quantile of the specialty group (five groups) and, without group, the overall quantile. The 0.5 quantile corresponds to the hierarchical rule of the main text (Table 4). Quantiles computed with linear interpolation (pandas). Lower values are better in all columns; MAE equals the sum of mean underestimation and mean overestimation.",
       "Source: Code S1, codigo/v25_analises.py; resultados/V25_analises.json (key \"pontual\")."], [16, 12, 16, 16, 16, 16, 16], colfmt=["0.0", "0.00", "0.00", "0.00", "0.0", "0", "0.0"])

# ---------------- Table S7 (old S5) temporal sensitivity and data quality
old5 = openpyxl.load_workbook(S5OLD, data_only=True)
TR = {"Cenário": "Scenario", "Início desenvolvimento": "Development start", "Fim desenvolvimento": "Development end", "Início teste": "Test start", "Fim teste": "Test end",
      "n desenvolvimento": "n development", "n teste": "n test", "EAM global (min)": "MAE overall median (min)", "EAM mediana do grupo (min)": "MAE group median (min)",
      "EAM regra hierárquica (min)": "MAE hierarchical rule (min)", "Regra hierárquica menos global (min)": "Hierarchical rule − overall median (min)", "IC95 inferior": "95% CI lower", "IC95 superior": "95% CI upper",
      "EAM procedimento seguido de mediana global (min)": "MAE main rule (min)", "Regra hierárquica menos procedimento e global (min)": "Hierarchical rule − main rule (min)",
      "IC95 inferior: regra hierárquica menos procedimento e global": "95% CI lower: hierarchical rule − main rule", "IC95 superior: regra hierárquica menos procedimento e global": "95% CI upper: hierarchical rule − main rule",
      "Regra hierárquica menos desenvolvimento original no mesmo teste (min)": "Hierarchical rule − original development window, same test (min)",
      "IC95 inferior: regra hierárquica menos desenvolvimento original": "95% CI lower: vs original window", "IC95 superior: regra hierárquica menos desenvolvimento original": "95% CI upper: vs original window"}
SC = {"Original: desenvolvimento jul/2020 a dez/2021; teste 2022 (original_18m_2022)": "Original: development Jul 2020 to Dec 2021; test 2022 (original_18m_2022)",
      "Desenvolvimento jan a dez/2021; teste 2022 (recente_12m_2022)": "Development Jan to Dec 2021; test 2022 (recente_12m_2022)",
      "Desenvolvimento jul a dez/2021; teste 2022 (recente_6m_2022)": "Development Jul to Dec 2021; test 2022 (recente_6m_2022)",
      "Desenvolvimento jul a dez/2020; teste jan a jun/2021 (semestral_2020_2021)": "Development Jul to Dec 2020; test Jan to Jun 2021 (semestral_2020_2021)",
      "Desenvolvimento jul a dez/2021; teste jan a jun/2022 (semestral_2021_2022)": "Development Jul to Dec 2021; test Jan to Jun 2022 (semestral_2021_2022)"}
ws0 = old5["Sensibilidade temporal"]; hdr = [TR.get(c.value, c.value) for c in ws0[1]]
rows = [[SC.get(r[0], r[0])] + [f(x) if isinstance(x, float) else x for x in r[1:]] for r in ws0.iter_rows(min_row=2, values_only=True) if r[0]]
sheet("Table S7", "Table S7. Sensitivity of the error to the development window (five temporal scenarios) and data quality records. Point estimates of the original window equal those of Table 4.",
      hdr, rows,
      ["Note. Additional exploratory analysis; not a selection made before the test. Parameters: k = 5; minimum of 30 cases for the fit; 1,000 initializations; seed 42; m = 1. Intervals: 2,000 patient-level paired resamples with fixed predictions (seed 20261029). In the original window the intervals differ slightly from those of the main text, which use seed 4242 (for example, hierarchical rule − main rule: −0.16 to +0.26 here; −0.13 to +0.26 in Section 3.2). The first three scenarios share the 2022 test period; the other test periods have a different composition. Empty cell = comparison not applicable or reference scenario, not an estimate of zero. Negative values favour the hierarchical rule. Data from 2023–2024 were analysed separately and are not part of this manuscript.",
       "Source: Code S1, codigo/analise_temporal.py and codigo/qualidade_registros.py; resultados/SENSIBILIDADE_TEMPORAL_JANELA_ORIGINAL.json, QUALIDADE_REGISTROS_v23.json and UTI_MENSAL_JANELA.csv."],
      [52] + [13] * (len(hdr) - 1))
QT = {"Duração ausente": "Missing duration", "UTI preenchido": "ICU field filled in", "UTI preenchido (%)": "ICU field filled in (%)", "Chave de paciente ausente": "Missing patient key",
      "Natureza observada da chave": "Observed type of the key", "Cirurgias realizadas": "Cases performed", "Com duração registrada": "With recorded duration",
      "Cirurgias realizadas com especialidade": "Cases performed with specialty", "Conjunto analítico": "Analytic set", "Procedimento com referência no desenvolvimento (%)": "Procedure type with a development reference (%)",
      "Chaves de paciente distintas": "Distinct patient keys", "Janela principal": "Main window", "Abril/2022": "April 2022", "Maio/2022": "May 2022", "Abril e maio/2022": "April and May 2022",
      "Desenvolvimento": "Development", "Teste 2022": "Test 2022", "NOME_PACIENTE": "patient key field", "Demais meses de 2022 (mínimo e máximo)": "Other months of 2022 (minimum and maximum)",
      "Teste incluído": "Test set", "Excluídas por duração ausente em 2022": "Excluded for missing duration in 2022",
      "Cirurgias realizadas com especialidade, após deduplicação": "Cases performed with specialty, after de-duplication", "Mesmo critério; subconjunto do total 1058": "Same criterion; subset of the total of 1,058",
      "Mesmo critério": "Same criterion", "334 + 186": "334 + 186", "7854 cirurgias analíticas": "7,854 analytic cases", "100 × 960/7854": "100 × 960/7,854", "4767 cirurgias analíticas": "4,767 analytic cases",
      "100 × 352/4767": "100 × 352/4,767", "12621 cirurgias analíticas": "12,621 analytic cases", "Tipo numérico não comprova significado ou origem institucional": "A numeric type does not establish meaning or institutional origin",
      "Após deduplicação; todas as especialidades": "After de-duplication; all specialties", "Denominador da duração ausente no desenvolvimento": "Denominator of missing duration in development",
      "Mesmo critério das exclusões": "Same criterion as the exclusions", "Denominador da duração ausente no teste": "Denominator of missing duration in the test period",
      "Denominador das 334 exclusões": "Denominator of the 334 exclusions", "Denominador das 186 exclusões": "Denominator of the 186 exclusions", "Cirurgias de abril no teste": "April cases in the test set",
      "Cirurgias de maio no teste": "May cases in the test set", "Comparação com abril e maio": "Comparison with April and May", "4.767 cirurgias": "4,767 cases", "950 cirurgias": "950 cases",
      "Correspondência institucional não validada": "Institutional correspondence not validated", "303 a 524": "303 to 524"}
ws = wb["Table S7"]; ws.append([]); ws.append(["Data quality records"]); ws.cell(ws.max_row, 1).font = B
ws.append(["Indicator", "Subset", "Value", "Denominator or criterion"])
for c in ws[ws.max_row]: c.font = B; c.fill = HF
for r in old5["Qualidade dos registros"].iter_rows(min_row=2, values_only=True):
    if r[0]: ws.append([QT.get(x, x) if isinstance(x, str) else x for x in r])
ws.append([]); ws.append(["Monthly series of the ICU field in the analytic set"]); ws.cell(ws.max_row, 1).font = B
ws.append(["Month", "Cases in the analytic set", "ICU field filled in (%)"])
for c in ws[ws.max_row]: c.font = B; c.fill = HF
for r in old5["UTI mensal"].iter_rows(min_row=2, values_only=True):
    if r[0]: ws.append(list(r))

# ---------------- Table S8 error distribution
old8 = openpyxl.load_workbook(S8OLD, data_only=True)
def rl(x):
    x = x.replace("Todas", "All cases").replace("Duração observada >= P90 desenvolvimento", "Observed duration ≥ development P90").replace("Histórico", "History").replace("Área", "Specialty").replace("Tipo", "Procedure type")
    return x
rows = [[rl(r[0]), {"global": "overall median", "median": "procedure-type median", "mean": "procedure-type mean"}.get(r[1], r[1]), r[2]] + [f(x) if isinstance(x, float) else x for x in r[3:]]
        for r in old8["Erros"].iter_rows(min_row=2, values_only=True) if r[0]]
sheet("Table S8", "Table S8. Exploratory distribution of the estimation errors in 2022, by rule and subset. All durations and errors are in minutes; only the last two columns are percentages. Signed error = observed minus estimated duration: positive values indicate underestimation.",
      ["Subset", "Rule", "n", "MAE", "RMSE", "MdAE", "Bias", "p10", "p50", "p90", "p90_abs", "p95_abs", "Mean underestimation", "Mean overestimation", "Underestimated > 30 min (%)", "Overestimated > 30 min (%)"], rows,
      ["Rules: overall median; procedure-type median; procedure-type mean (both procedure-type rules fall back on the overall median without history).",
       "MAE = mean absolute error; RMSE = root mean squared error; MdAE = median absolute error; Bias = mean signed error; p10, p50 and p90 are percentiles of the signed error; p90_abs and p95_abs are percentiles of the absolute error. Mean underestimation and overestimation are mean positive parts computed over all cases of the subset.",
       "Subsets overlap. Specialties and procedure types have codes exclusive to this table and at least 30 test cases. The long-duration subset uses the 90th percentile of development durations (255 min); membership is descriptive, because the actual duration is known only after surgery.",
       "Source: Code S1, v28/distribuicao_erros.py; v28/Distribuicao_erros.csv."], [34, 20, 7] + [10] * 13, colfmt=[None, None, None] + ["0.00"] * 11 + ["0.0", "0.0"])
ws = wb["Table S8"]; ws.append([]); ws.append(["Missing duration by schedule type: 2022 cases performed with a recorded specialty, before the duration filters"]); ws.cell(ws.max_row, 1).font = B
ws.append(["Schedule type", "Total", "Duration recorded", "Duration missing"])
for c in ws[ws.max_row]: c.font = B; c.fill = HF
AG = {"Eletiva": "Elective", "Emergência": "Emergency", "Internado / Encaixe": "Inpatient and add-on", "Urgência": "Urgent"}
for r in old8["Ausências"].iter_rows(min_row=2, values_only=True):
    if r[0]: ws.append([AG.get(r[0], r[0])] + list(r[1:]))

rd = wb.create_sheet("Read me", 0)
for line in ["Tables S1–S8. Supplementary tables of the manuscript “How large is the error when surgical case duration is estimated from the history of the same type of procedure?” (v32).",
             "All tables contain aggregate results only; no patient, surgeon or specialty is identifiable.", "",
             "S1: complementary error indicators (bias = observed minus estimated duration; positive indicates underestimation).",
             "S2: choice of m, of the minimum for the procedure × surgeon pair and of λ in internal validation.",
             "S3: error of the main rule by schedule type, room-day, band of historical volume and without inpatient and add-on cases.",
             "S4: coded specialties and groups.", "S5: error with 2 to 10 groups in internal validation and in the test period.", "S6: error with quantiles of the history.",
             "S7: sensitivity to the development window and data quality records.", "S8: exploratory distribution of errors by rule and subset (positive indicates underestimation).", "",
             "Minutes are reported with two decimals for mean absolute error, mean underestimation and mean overestimation. Source code and aggregate results: Code S1."]:
    rd.append([line])
rd.column_dimensions["A"].width = 140
wb.save(OUT); print("saved", OUT)
```
