## Supplementary material for "How large is the error when surgical case duration is estimated from the history of the same type of procedure?": S1 Code: Fig1.tex

%% Fig. 1 (v33 EN) -- Case selection (A) and temporal design (B)
%% Compile with pdfLaTeX. Produces figuras/Fig1_v32_EN.pdf (largura ~160 mm).
\documentclass[border=2mm]{standalone}
\usepackage[T1]{fontenc}
\usepackage[utf8]{inputenc}
\usepackage[scaled=1.0]{helvet}
\renewcommand{\familydefault}{\sfdefault}
\usepackage{amssymb}
\usepackage{sansmath}\sansmath
\usepackage{tikz}
\usetikzlibrary{positioning,arrows.meta,calc}

\begin{document}
\footnotesize
\begin{tikzpicture}[
  >={Stealth[length=2.2mm,width=1.6mm]},
  line width=0.5pt,
  box/.style={draw, align=center, inner sep=3pt, text width=#1},
  box/.default=58mm,
  excl/.style={draw, align=left, inner sep=3pt, text width=#1},
  excl/.default=44mm,
  final/.style={draw, fill=black!8, line width=0.8pt, align=center, inner sep=4pt, text width=#1},
  final/.default=50mm,
  lbl/.style={font=\bfseries\normalsize},
]

%% ===================== Painel A =====================
\node[lbl] at (-0.2,0.8) {A};

\node[box] (b1) at (6.2,0) {Surgical bookings recorded\\Jul 2020 to Dec 2022\\[1pt]\textit{n} = 33,019};

\node[excl] (e1) at (13.2,-1.35) {Excluded (\textit{n} = 5,016)\\
  \hspace*{2mm}duplicate records: 84\\
  \hspace*{2mm}cases not performed: 4,932};

\node[box] (b2) at (6.2,-2.7) {Cases performed\\[1pt]\textit{n} = 28,003};

\node[excl] (e2) at (13.2,-4.05) {Excluded, no recorded\\specialty (\textit{n} = 14,287)\textsuperscript{a}};

\node[box] (b3) at (6.2,-5.4) {Cases performed with a recorded specialty\\[1pt]\textit{n} = 13,716};

%% Branches by period
\node[box=40mm] (p1) at (2.1,-7.5) {Development\\Jul 2020 to Dec 2021\\[1pt]\textit{n} = 7,978};
\node[box=40mm] (p2) at (10.3,-7.5) {Test\\Jan to Dec 2022\\[1pt]\textit{n} = 5,738};

\node[excl=34mm] (e3) at (6.15,-9.15) {Excluded (\textit{n} = 124)\\
  \hspace*{2mm}missing duration: 108\\
  \hspace*{2mm}invalid duration\textsuperscript{d}: 16};
\node[excl=34mm] (e4) at (14.35,-9.15) {Excluded (\textit{n} = 971)\\
  \hspace*{2mm}missing duration: 950\textsuperscript{b}\\
  \hspace*{2mm}invalid duration\textsuperscript{d}: 21};

\node[final=40mm] (f1) at (2.1,-11.2) {\textbf{Development set}\\[1pt]\textit{n} = 7,854 cases\\21 specialties\\427 procedure types};
\node[final=40mm] (f2) at (10.3,-11.2) {\textbf{Test set}\\[1pt]\textit{n} = 4,767 cases\\19 specialties\textsuperscript{c}\\367 procedure types};

%% Main flow arrows
\draw[->] (b1) -- (b2);
\draw[->] (b2) -- (b3);
\draw[->] ($(b1.south)!0.5!(b2.north)$) -- (e1.west);
\draw[->] ($(b2.south)!0.5!(b3.north)$) -- (e2.west);

%% Temporal split
\coordinate (split) at ($(b3.south)+(0,-0.45)$);
\draw (b3.south) -- (split);
\draw[->] (split) -| (p1.north);
\draw[->] (split) -| (p2.north);
\node[fill=white, inner sep=1pt, font=\fontsize{8}{9.5}\selectfont\itshape] at ($(split)+(0,0)$) {case date};

\draw[->] (p1) -- (f1);
\draw[->] (p2) -- (f2);
\draw[->] (p1.south |- e3.west) -- (e3.west);
\draw[->] (p2.south |- e4.west) -- (e4.west);

%% Relation between sets
\draw[->, dashed] (f1.east) -- node[above, font=\fontsize{8}{9.5}\selectfont, align=center]{medians computed}
  node[below, font=\fontsize{8}{9.5}\selectfont, align=center]{and kept fixed} (f2.west);

%% Panel A notes
\node[align=left, anchor=north west, text width=158mm, font=\fontsize{8}{9.5}\selectfont] at (-0.2,-12.75) {%
Analytic set: 12,621 cases; 9,995 patient keys; 22 specialties.\\
\textsuperscript{a} Of which 4,885 from 2022, used only in a sensitivity analysis.
\textsuperscript{b} 520 in April and May 2022.
\textsuperscript{c} Includes one specialty absent from the development period (9 cases). \textsuperscript{d} Duration $\leq 0$ or $>$\,1,000 min.};

%% ===================== Painel B =====================
\begin{scope}[yshift=-15.4cm]
\node[lbl] at (-0.2,0.6) {B};

%% axis: Jul 2020 = x0 ; 30 months in 12.6 cm
\def\xo{3.4}
\def\mw{0.42}  % cm per month
\pgfmathsetmacro{\xa}{\xo}             % jul/2020
\pgfmathsetmacro{\xb}{\xo+12*\mw}      % jul/2021
\pgfmathsetmacro{\xc}{\xo+18*\mw}      % jan/2022
\pgfmathsetmacro{\xd}{\xo+30*\mw}      % jan/2023

%% Row 1: internal validation
\node[anchor=east, align=right, font=\fontsize{8}{9.5}\selectfont] at (\xo-0.15,0) {Internal validation\\(choice of $m$ and $\lambda$)};
\draw (\xa,-0.27) rectangle node{Fit} (\xb,0.27);
\draw[fill=black!8] (\xb,-0.27) rectangle node{Evaluation} (\xc,0.27);

%% Row 2: main analysis
\node[anchor=east, align=right, font=\fontsize{8}{9.5}\selectfont] at (\xo-0.15,-0.9) {Main analysis};
\draw (\xa,-1.17) rectangle node{Development: medians computed} (\xc,-0.63);
\draw[fill=black!8, line width=0.8pt] (\xc,-1.17) rectangle node{Test: fixed estimates} (\xd,-0.63);

%% Row 3: choice of k
\node[anchor=east, align=right, font=\fontsize{8}{9.5}\selectfont] at (\xo-0.15,-1.8) {Number of groups ($k$)\\(exploratory analyses)};
\draw[dashed] (\xc,-1.8) -- (\xd,-1.8);
\fill (\xd,-1.8) circle (1.6pt);
\node[anchor=south west, font=\fontsize{8}{9.5}\selectfont, inner sep=1pt] at (\xc,-1.75) {$k = 5$ set after the test results were examined};

%% Time axis
\draw (\xa,-2.35) -- (\xd,-2.35);
\foreach \m/\t in {0/Jul 2020, 6/Jan 2021, 12/Jul 2021, 18/Jan 2022, 24/Jul 2022, 30/Jan 2023}{
  \pgfmathsetmacro{\xx}{\xo+\m*\mw}
  \draw (\xx,-2.35) -- (\xx,-2.45) node[below, font=\fontsize{8}{9.5}\selectfont]{\t};
  \draw[black!25, line width=0.3pt] (\xx,0.4) -- (\xx,-2.35);
}
\end{scope}

\end{tikzpicture}
\end{document}
