## Supplementary material for "How large is the error when surgical case duration is estimated from the history of the same type of procedure?": S1 Code: figures_AppS2_v32_EN.py

```
"""Figs. S1 and S2 of Appendix S2 (v32, English). Usage: python3 figures_AppS2_v32_EN.py RESULTS OUTPUT
Sources (aggregate results only): V18_tempo_reservado_por_grupo.csv (legacy file name; computed references, not booked times) and V27_analises.json."""
import sys, json, pandas as pd, matplotlib
matplotlib.use("Agg"); import matplotlib.pyplot as plt
from matplotlib import font_manager as fm
R, F = sys.argv[1:3]
disp = {f.name for f in fm.fontManager.ttflist}; fam = next(f for f in ("Arial", "Liberation Sans", "Helvetica", "DejaVu Sans") if f in disp)
plt.rcParams.update({"font.family": fam, "font.size": 8.5})
AZ, CIN, LAR, VER, INK = "#2a6fb0", "#8a8a84", "#d9822b", "#3c9d5d", "#1b1b1b"
p = pd.read_csv(f"{R}/V18_tempo_reservado_por_grupo.csv").sort_values("grupo")
p["eam_padrao"] = p.atraso_padrao + p.sobra_padrao; p["eam_grupo"] = p.atraso_grupo + p.sobra_grupo
fig, axs = plt.subplots(1, 3, figsize=(7.3, 3.9), sharey=True); y = range(len(p))
for ax, (a, b, tt) in zip(axs, [("atraso_padrao", "atraso_grupo", "Mean underestimation (min)"), ("sobra_padrao", "sobra_grupo", "Mean overestimation (min)"), ("eam_padrao", "eam_grupo", "Mean absolute error (min)")]):
    for i, (_, r) in enumerate(p.iterrows()): ax.plot([r[a], r[b]], [i, i], color="#c9c9c4", lw=2, zorder=1)
    ax.scatter(p[a], y, color=CIN, s=36, zorder=2, label="Overall median"); ax.scatter(p[b], y, color=AZ, s=36, zorder=3, label="Group median (5 groups)")
    ax.set_title(tt, fontsize=8.5, loc="left"); ax.grid(axis="x", alpha=.25)
    for sp in ("top", "right"): ax.spines[sp].set_visible(False)
axs[0].set_yticks(list(y)); axs[0].set_yticklabels([f"Group {g}\n(n = {k:,})" for g, k in zip(p.grupo, p.n)])
axs[0].invert_yaxis(); axs[0].legend(frameon=False, fontsize=8, ncol=2, loc="lower left", bbox_to_anchor=(0, 1.10))
fig.tight_layout(); fig.savefig(f"{F}/FigS1_AppS2_v32_EN.png", dpi=300, bbox_inches="tight", facecolor="white"); plt.close(fig)

rc = json.load(open(f"{R}/V27_analises.json"))["recortes"]
L = [("All cases", "todas"), ("Elective", "agenda:Eletiva"), ("Urgent", "agenda:Urgência"), ("Emergency", "agenda:Emergência"), ("Inpatient and add-on", "agenda:Internado / Encaixe")]
S = [("eam_padrao_unico", "Overall median", CIN), ("eam_grupos_k5", "Group median (5 groups)", AZ), ("eam_procedimento_global", "Main rule", VER), ("eam_cascata", "Hierarchical rule", LAR)]
fig, ax = plt.subplots(figsize=(7.2, 5.4)); h = 0.2
for i, (lab, k) in enumerate(L):
    for j, (key, nm, c) in enumerate(S):
        yv = i + (j - 1.5) * h; v = rc[k][key]
        ax.barh(yv, v, height=h - 0.02, color=c, label=nm if i == 0 else None)
        ax.text(v + 1.5, yv, f"{v:.2f}", va="center", fontsize=6.8, color=INK)
ax.set_yticks(range(len(L))); ax.set_yticklabels([f"{lab}\n(n = {rc[k]['n']:,})" for lab, k in L]); ax.invert_yaxis()
ax.set_xlabel("Mean absolute error per case in 2022 (min)"); ax.legend(frameon=False, fontsize=8, ncol=4, loc="lower left", bbox_to_anchor=(0, 1.01))
for sp in ("top", "right"): ax.spines[sp].set_visible(False)
ax.grid(axis="x", alpha=.25); ax.set_xlim(0, 215)
fig.tight_layout(); fig.savefig(f"{F}/FigS2_AppS2_v32_EN.png", dpi=300, bbox_inches="tight", facecolor="white"); plt.close(fig); print("ok")
```
