## Supplementary material for "How large is the error when surgical case duration is estimated from the history of the same type of procedure?": S1 Code: LEIA-ME_historico_PT.md

# Código S1. Código das análises, resultados agregados e instruções de reprodução

Este pacote acompanha o artigo "Histórico por procedimento para estimar a duração cirúrgica: avaliação temporal com registros de rotina de um hospital universitário brasileiro". Ele contém o código das análises e os resultados agregados usados nas tabelas e figuras. Não contém registros individuais, identificadores de pacientes ou profissionais, nem o mapa entre especialidades identificadas e seus códigos.

## Estrutura

- `codigo/algoritmo1_artigo.py`: implementação do Algoritmo 1 (formação dos grupos, referências por procedimento, por grupo e global; estimativa de cada cirurgia). Listagem reproduzida no Apêndice S1.11.
- `codigo/exemplo_execucao.py`: exemplo com dados artificiais (`python codigo/exemplo_execucao.py`).
- `codigo/v18_analises.py`: análise principal (seleção, agrupamento, erros, reamostragem, estabilidade, sensibilidade). Resultados em `resultados/V18_*`.
- `codigo/v18_sem_uti_analises.py`: sensibilidade com a duração mediana como único atributo (`resultados/sensibilidade_sem_uti/`).
- `codigo/v19_indicadores.py`: indicadores complementares da Tabela S3 (`resultados/V19_indicadores_complementares.json`).
- `codigo/v20_cascata.py`: regra hierárquica, escolha de m, regra procedimento → global, tipo de agenda e soma por sala e dia (`resultados/V20_cascata.json`).
- `codigo/analise_temporal.py`: sensibilidade à janela de desenvolvimento (Tabela S5; `resultados/SENSIBILIDADE_TEMPORAL_JANELA_ORIGINAL.json`).
- `codigo/qualidade_registros.py`: contagens de qualidade dos registros e série mensal de UTI (Tabela S5).
- `codigo/v25_analises.py`: análises complementares (procedimento × cirurgião, encolhimento, volume histórico, quantis, exclusão de abril e maio de 2022, reamostragem por cirurgião, Tabela 3). Resultados em `resultados/V25_analises.json`, com quatro casas decimais.
- `codigo/v25_figuras.py`: Figs 1 a 3 a partir dos resultados agregados.

## Execução com a base autorizada

As análises exigem a extração do sistema hospitalar, de acesso restrito. Com acesso autorizado:

    python codigo/v18_analises.py BASE PASTA_SAIDA
    python codigo/v20_cascata.py BASE PASTA_SAIDA
    python codigo/v25_analises.py BASE.pkl PASTA_SAIDA
    python codigo/v25_figuras.py PASTA_RESULTADOS TABELA_S1.xlsx PASTA_FIGURAS

Os resultados principais foram gerados em Python 3.11.15, NumPy 2.4.4, pandas 3.0.2 e scikit-learn 1.8.0 (`requirements_resultados.txt`). As análises complementares foram executadas em Python 3.10.12, NumPy 2.2.6, pandas 2.3.3 e scikit-learn 1.7.2; nesse ambiente, os erros e intervalos principais foram reproduzidos sem diferença. Os geradores de reamostragem são 4242 (paciente), 4243 (sala-dia) e 4244 (cirurgião). Nenhum registro individual deve ser enviado ou publicado.

Os nomes de arquivo com prefixos v18 a v25 identificam a rodada de execução em que cada script foi criado e são mantidos para rastreabilidade.


## Conferência v26 (05/11/2026)

A estrutura científica segue o PDF do professor Edson. Resultados e scripts analíticos da v25 foram preservados. As figuras da v26 podem ser reconstruídas com `python codigo/v26_figuras.py resultados Tabela_S1_especialidades_codificadas_v26.xlsx SAIDA`, fornecendo o caminho real da Tabela S1. O script v25_figuras.py permanece como registro histórico. Não há registros clínicos individuais neste pacote.

Os nomes legados com tempo_reservado descrevem referencias calculadas e comparacoes hipoteticas; a extracao nao contem o tempo originalmente reservado na agenda.

## Reserva simulada (06/11/2026)

O comparador foi calculado nas mesmas 4.767 cirurgias do teste de 2022. A média por procedimento foi formada com as cirurgias do desenvolvimento. Na ausência de histórico, aplicou-se a mediana global. A duração originalmente reservada segue indisponível na extração do estudo.

    python codigo/reserva_simulada.py BASE.xlsx resultados/RESERVA_SIMULADA_2022.json

A entrada exige acesso autorizado. A saída contém apenas indicadores agregados. O ambiente usado está no JSON. A edição atual das figuras corresponde às imagens avulsas do pacote do artigo.

## v27: regra principal procedimento → global (12/11/2026)

A partir da v27, a regra principal do artigo é a regra procedimento → global (mediana do procedimento; mediana global sem histórico). A regra hierárquica passou a ser secundária. O título do artigo passou a ser "Medianas por procedimento como linha de base para a duração cirúrgica: validação temporal com registros de rotina".

- `codigo/v27_analises.py`: erros por tipo de agenda, soma por sala e dia, exclusão de internados e encaixes e faixas de volume histórico com a regra principal (Tabela 6, Fig. 2B e Tabela S7). Mesmas sequências de reamostragem (4242, 4243 e 4244). Resultados em `resultados/V27_analises.json`.
- `codigo/v27_faixa_um_caso.py`: decomposição da faixa de procedimentos com uma única cirurgia no desenvolvimento (seção 3.3 e Tabela S7). Resultados em `resultados/V27_faixa_um_caso.json`.
- `codigo/v27_figura2.py`: Fig. 2 da v27 a partir dos agregados.

    python codigo/v27_analises.py BASE.pkl PASTA_SAIDA
    python codigo/v27_faixa_um_caso.py BASE.pkl PASTA_SAIDA
    python codigo/v27_figura2.py resultados PASTA_FIGURAS

Ambiente: Python 3.10.12, NumPy 2.2.6, pandas 2.3.3 e scikit-learn 1.7.2. Os intervalos já publicados da regra hierárquica foram reproduzidos sem diferença. A saída contém apenas agregados.
