## Supplementary material for "How large is the error when surgical case duration is estimated from the history of the same type of procedure?": S1 Code: NOTA_CHAVE_NUMERICA_v22.md

NOME_PACIENTE é um campo numérico int64 na base analisada. O significado institucional não foi confirmado. Não há chaves ausentes no conjunto analítico principal. Referências legadas a nomes nos scripts históricos devem ser lidas à luz desta correção; os cálculos não foram alterados.
