## Supplementary material for "How large is the error when surgical case duration is estimated from the history of the same type of procedure?": S1 Code: PROTOCOLO_SENSIBILIDADE_TEMPORAL.md

# Protocolo exploratório de sensibilidade temporal, definido antes de calcular os novos resultados

Solicitação do autor: comparar outros períodos para examinar a sensibilidade ao período pandêmico. Não será selecionado um cenário por produzir resultado mais favorável. Todas as janelas abaixo e todas as falhas de viabilidade serão relatadas.

## Critérios fixos

Mesmo algoritmo da v20.3: k=5, n_min=30, R=1.000, s=42, m=1; k-means++/Lloyd, max_iter=300, tol=1e-4; desvio populacional; medianas das cirurgias individuais; presença do campo UTI. Não reajustar parâmetros com os novos testes. Não usar nomes ou registros individuais nas saídas públicas.

Manter as regras de inclusão: cirurgias realizadas, especialidade e duração presentes, 0 < duração ≤ 1.000, após remoção de linhas idênticas. Usar o procedimento tal como registrado, declarando a disponibilidade no agendamento não verificada. Registros sem procedimento, se encontrados, serão contados e impedem ajuste do código publicado sem esclarecimento; não serão corrigidos silenciosamente. Dados fora dos anos plausíveis do extrato não serão corrigidos por inferência.

A análise principal original permanece em julho/2020 a dezembro/2022. A comparação ampliada a 2023–2024 é suplementar e exploratória, autorizada agora pelo autor; sua incorporação definitiva depende da confirmação de cobertura institucional/ética dessa extensão, sem presumir nova aprovação.

## Janelas fixadas

1. Reprodução: jul/2020–dez/2021 para formação; jan–dez/2022 para teste.
2. Formação recente: jan–dez/2021; mesmo teste jan–dez/2022.
3. Formação recente curta: jul–dez/2021; mesmo teste jan–dez/2022.
4. Comparação de seis meses: jul–dez/2020; jan–jun/2021.
5. Comparação de seis meses: jul–dez/2021; jan–jun/2022.
6. Após encerramento da emergência internacional: jul–dez/2023; jan–jun/2024.
7. Teste anual após encerramento da emergência: jul–dez/2023; jan–dez/2024.

A viabilidade de uma comparação anterior a março/2020 será examinada pela cobertura mensal, completude dos campos e variabilidade do atributo UTI. Se a base não oferecer duas janelas suficientes, não será inventado um teste anterior. O cenário inviável será relatado, com sua razão.

## Medidas

Número de registros e exclusões por janela; especialidades e procedimentos presentes; proporção UTI; cobertura das referências; erro absoluto médio, subestimação, superestimação e proporção com erro absoluto ≤30 min. Comparadores: mediana global, primeiro nível, segundo nível e procedimento seguido diretamente da mediana global, para examinar a contribuição dos grupos.

Intervalos percentis de 95% para diferenças pareadas por paciente, 2.000 réplicas, com previsões fixas, serão calculados para os comparadores principais. Intervalos não incluem incerteza de formação. Nas janelas com o mesmo teste de 2022, comparar também previsões da formação recente com a formação original, sobre os mesmos casos. Não usar ausência de diferença detectada como equivalência. Comparações entre testes de anos diferentes são descritivas, não atribuição causal à pandemia.

## Referências temporais

OMS, 11/03/2020: caracterização da COVID-19 como pandemia. https://www.who.int/news-room/speeches/item/who-director-general-s-opening-remarks-at-the-media-briefing-on-covid-19---11-march-2020

OMS, 05/05/2023: fim da emergência de saúde pública de importância internacional, com a COVID-19 ainda descrita como problema de saúde em curso. O marco não é uma declaração de fim da doença ou de todas as consequências da pandemia. https://www.who.int/malta/news/item/05-05-2023-statement-on-the-fifteenth-meeting-of-the-international-health-regulations-(2005)-emergency-committee-regarding-the-coronavirus-disease-(covid-19)-pandemic

Julho/2023 é um corte operacional posterior ao marco, não uma data comprovada de normalização do hospital. Não rotular 2022 como pós-pandemia.
