## Supplementary material for "How large is the error when surgical case duration is estimated from the history of the same type of procedure?": S1 Code: README.md

# S1 Code. Analysis code, aggregate results and reproduction instructions (v33)

This package accompanies the manuscript "How large is the error when surgical case duration is estimated from the history of the same type of procedure?". It contains the analysis code and the aggregate results used in the tables and figures. It does not contain individual records, patient or staff identifiers, or the map between identified specialties and their codes.

## Structure

- `codigo/algoritmo1_artigo.py`: implementation of the method (specialty groups; procedure-type, group and overall medians; estimate for each case). Listing reproduced in S1 Appendix.
- `codigo/exemplo_execucao.py`: example with artificial data (`python codigo/exemplo_execucao.py`).
- `codigo/v18_analises.py`: case selection, clustering, errors, resampling, stability and sensitivity analyses (`resultados/V18_*`; S4 and S5 Tables).
- `codigo/v18_sem_uti_analises.py`: sensitivity analysis with median duration as the only clustering attribute (`resultados/sensibilidade_sem_uti/`).
- `codigo/v19_indicadores.py`: complementary error indicators (S1 Table; `resultados/V19_indicadores_complementares.json`).
- `codigo/v20_cascata.py`: hierarchical rule, choice of m, main rule, schedule type and room-day sum (`resultados/V20_cascata.json`; S1 and S2 Tables).
- `codigo/v25_analises.py`: procedure × surgeon pair, shrinkage, historical volume, quantiles, exclusion of April and May 2022, resampling by surgeon (`resultados/V25_analises.json`; Tables 4, 5, S2 and S6).
- `codigo/v27_analises.py` and `codigo/v27_faixa_um_caso.py`: main rule by schedule type, room-day, historical volume band and without inpatient and add-on cases (`resultados/V27_*.json`; Tables 5, 6 and S3; Fig 2B).
- `codigo/reserva_simulada.py`: historical mean of the procedure type (`resultados/RESERVA_SIMULADA_2022.json`).
- `codigo/analise_temporal.py` and `codigo/qualidade_registros.py`: temporal scenarios and data quality records (S7 Table).
- `codigo/v32_pendencias.py`: invalid durations by period and main rule in the 2022 cases without a recorded specialty, with 95% CIs (`resultados/V32_pendencias.json`; Methods (“Case selection” and “Sensitivity analyses”)).
- `v28/distribuicao_erros.py`: exploratory error distribution (S8 Table).
- `codigo_v33_EN/figures_v33_EN.py`: Figs 2 and 3 of the English manuscript from the aggregate results (`python codigo_v33_EN/figures_v33_EN.py resultados OUTPUT_DIR`). Fig 1 is a TikZ drawing (`codigo_v33_EN/Fig1.tex`).
- `codigo_v33_EN/figures_AppS2_v32_EN.py`: Figs A and B of S2 Appendix from the aggregate results.
- `codigo_v33_EN/build_tables_EN.py`: builds the S1–S8 Tables workbook from the aggregate results.

Scripts whose names carry the prefixes v18 to v28 identify the analysis round in which they were created and are kept for traceability. Comments and variable names in these scripts are in Portuguese.

The supporting tables are supplied as eight separate files (S1_Table.xlsx to S8_Table.xlsx), extracted from the workbook that `build_tables_EN.py` produces.

## Sign of the bias (change in v32)

In v32 the mean bias is defined as observed minus estimated duration, so positive values indicate underestimation, as in S8 Table and in the Methods. `v19_indicadores.py` and `v20_cascata.py` were updated accordingly. The JSON files in `resultados/` were generated before this change and store `vies_medio` as estimated minus observed duration; `build_tables_EN.py` inverts the sign (and the interval bounds) when building S1 Table. No other quantity is affected.

## Running with the authorized data

The analyses require the extract of the hospital information system, which has restricted access. With authorized access:

    python codigo/v18_analises.py DATA OUTPUT_DIR
    python codigo/v20_cascata.py DATA OUTPUT_DIR
    python codigo/v25_analises.py DATA.pkl OUTPUT_DIR
    python codigo/v27_analises.py DATA.pkl OUTPUT_DIR
    python codigo/v27_faixa_um_caso.py DATA.pkl OUTPUT_DIR

The main results were generated with Python 3.11.15, NumPy 2.4.4, pandas 3.0.2 and scikit-learn 1.8.0 (`requirements_resultados.txt`). The complementary analyses were run with Python 3.10.12, NumPy 2.2.6, pandas 2.3.3 and scikit-learn 1.7.2, and the historical mean with Python 3.9.6, pandas 2.3.3, NumPy 2.0.2 and scikit-learn 1.6.1; in these environments the main errors and intervals were reproduced without difference. Resampling seeds: 4242 (patient), 4243 (room-day) and 4244 (surgeon). No individual record should be uploaded or published.

The extract does not contain the operating room time booked by the hospital. Names containing `tempo_reservado` or `reserva_simulada` refer to computed references and hypothetical comparisons, not to booked times.

`LEIA-ME_historico_PT.md` keeps the Portuguese change log of earlier rounds.
