## Supplementary material for "How large is the error when surgical case duration is estimated from the history of the same type of procedure?": S1 Code: distribuicao_erros.py

```
import argparse
from pathlib import Path
import numpy as np
import pandas as pd
p=argparse.ArgumentParser()
p.add_argument('--base',required=True,type=Path)
p.add_argument('--saida',required=True,type=Path)
args=p.parse_args()
d=pd.read_excel(args.base)
date=pd.to_datetime(d.DT_INICIO,dayfirst=True,errors='coerce').fillna(pd.to_datetime(d.DT_AGENDAMENTO,dayfirst=True,errors='coerce'))
d=d.assign(date=date)[date.between('2020-07-01','2022-12-31')].drop_duplicates()
d=d[d.DS_STATUS_CIRURGIA.eq('Realizada') & d.DS_AREA_ATUACAO.notna()].copy()
ycol='NR_MIN_DURACAO_REAL'
proc='CD_PROCEDIMENTO_PRINC'
obs=d[d.date.ge('2022')].groupby('DS_CLASSIF_AGENDA')[ycol].agg(total='size',registrada='count')
obs['ausente']=obs.total-obs.registrada
obs.to_csv(args.saida/'Ausencia_por_agenda.csv')
d=d[d[ycol].gt(0)&d[ycol].le(1000)]
tr=d[d.date.lt('2022')]
te=d[d.date.ge('2022')].copy()
assert (len(tr),len(te))==(7854,4767)
stats=tr.groupby(proc)[ycol].agg(['mean','median','size'])
global_med=tr[ycol].median()
for method in ['mean','median']:
    te[method]=te[proc].map(stats[method]).fillna(global_med)
te['global']=global_med
te['frequencia']=pd.cut(te[proc].map(stats['size']).fillna(0),[-1,0,1,4,19,np.inf],labels=['0','1','2–4','5–19','20+'])
cut=tr[ycol].quantile(.9)
rows=[]
def summarize(name, subset):
    for method in ['global','median','mean']:
        e=subset[ycol]-subset[method]
        a=e.abs()
        rows.append(dict(recorte=name,regra=method,n=len(e),EAM=a.mean(),RMSE=np.sqrt((e**2).mean()),MdAE=a.median(),vies=e.mean(),p10=e.quantile(.1),p50=e.median(),p90=e.quantile(.9),p90_abs=a.quantile(.9),p95_abs=a.quantile(.95),sub_min=e.clip(lower=0).mean(),super_min=(-e).clip(lower=0).mean(),pct_sub_30=100*(e>30).mean(),pct_super_30=100*(e< -30).mean()))
summarize('Todas',te)
summarize('Duração observada >= P90 desenvolvimento ('+str(cut)+' min)',te[te[ycol]>=cut])
for name,g in te.groupby('frequencia',observed=True):
    summarize('Histórico '+str(name),g)
for col,prefix in [('DS_AREA_ATUACAO','Área'),(proc,'Tipo')]:
    for i,(_,g) in enumerate(te.groupby(col,sort=True),1):
        if len(g)>=30:
            summarize(f'{prefix} {i:03d}',g)
result=pd.DataFrame(rows)
result.to_csv(args.saida/'Distribuicao_erros.csv',index=False,float_format='%.6f')
print(result.iloc[:6,:12].to_string(index=False))
```
