## Supplementary material for "How large is the error when surgical case duration is estimated from the history of the same type of procedure?": S1 Code: regra_principal.py

```
def formar_regra_principal(duracao, tipo):
    return duracao.groupby(tipo).median(), duracao.median()

def estimar_duracao(tipo, modelo):
    por_tipo, global_ = modelo
    return tipo.map(por_tipo).fillna(global_)
```
